# Sleep duration and the color of evening light at home: multispectral sensing in 1,512 adults across the type 2 diabetes spectrum

**DOI:** 10.64898/2026.12.22.26371296

**Authors:** William Park, Dong-Wouk Park

**Affiliations:** Independent researcher, Portland, Oregon, USA; Casey Eye Institute, Oregon Health & Science University, Portland, Oregon, USA

**Keywords:** artificial light, sleep fragmentation, circadian rhythm, heart rate, type 2 diabetes, environmental monitoring

## Abstract

**Objectives:** To test whether evening home light’s blue share is associated with sleep and nocturnal heart rate, and whether associations appear night to night.

**Methods:** Exploratory cross-sectional analysis of AI-READI, a US cohort aged ≥40 years across the type 2 diabetes spectrum. For about 10 days, room sensors sampled eight visible channels and wrist devices recorded sleep and heart rate. Blue share was the 445- and 480-nm share of the evening sensor signal (5 points is roughly warm-white versus cool-white LED light).

**Results:** In 1,512 homes, each 5-point higher blue share was associated with 6.5 minutes less sleep (95% CI 2.0 to 11.1), 5.3 minutes more wake after sleep onset (WASO; 1.8 to 8.8) and 1.2 points lower sleep efficiency (0.5 to 1.9), about a tenth smaller than without sex and race/ethnicity. These associations persisted after full adjustment (5.4 and 4.7 minutes), were larger in homes without incandescent-type lighting (8.8 and 6.4 minutes) and were specific to light color, not brightness, lit time or near-infrared light. The bluest fifth slept 13.4 minutes less than the lowest (1.8 to 25.1). The WASO association was consistent across race/ethnicity groups. The total-sleep association, seen mainly in White participants, was with homes’ usual lighting rather than single evenings. Fragmented sleep, but not blue share, went with higher sleeping heart rate.

**Conclusions:** Homes with bluer evening light had shorter, more fragmented sleep after adjustment for sex, race/ethnicity and measured confounders. Weeks-long lighting trials could distinguish household differences, cumulative light effects and measurement.

**Impact and relevance statement:** *What was known:* Laboratory studies show that evening light, especially short-wavelength light, suppresses melatonin and delays sleep. Field studies, from satellite maps of outdoor light to bedroom light meters, link more light at night with poorer sleep. However, most measure the amount of light rather than its color and cannot show whether light acts on the night it is received.

*What this study adds:* In about 1,500 homes monitored with multispectral room sensors, homes with bluer evening light had shorter, more fragmented sleep after adjustment for sex, race/ethnicity and measured confounders. The association was specific to light color rather than brightness or lit time, was larger in homes without incandescent-type lighting, and was concentrated in the bluest fifth (about 13 minutes a night less than the lowest). Home lighting is inexpensive to change, so trials that change it for several weeks can test whether warmer evening light improves sleep.

## Introduction

Evening light is among the strongest signals the circadian system receives, and both its brightness and color matter. Room light before bedtime suppresses melatonin [1], reading on a light-emitting device before bed delays sleep and circadian timing [2], and sensitivity to evening light varies more than 50-fold between individuals [3]. These responses run largely through melanopsin-containing retinal ganglion cells, most sensitive near 480 to 490 nm, so light rich in short wavelengths carries more circadian signal per unit of visual brightness [4,5]. Expert recommendations for healthy adults therefore set a maximum melanopic equivalent daylight illuminance of 10 lux at the eye, starting at least 3 hours before bedtime [6].

Field studies support this concern, but most have measured brightness rather than spectrum, usually far from the sleeper. Outdoor light at night mapped from satellites was associated with shorter sleep in US adults and adolescents [7-9], but these area-level exposures carry no spectral information and track urbanicity and income. Light at night measured in the bedroom [10,11] or at the wrist [12,13] was associated with sleep disturbance, obesity, diabetes, and hypertension, and one night of moderate room light during sleep raised heart rate and next-morning insulin resistance [14]. Spectral measurement of evening light at home has come mainly from wearable studies of fewer than 100 adults [15,16,17], feasibility work with fixed room sensors [18,19], and small intensity-only studies [20], and wearable melanopic loggers are being validated [21].

Homes are moving to LED lighting, which ranges from warm to cool white. Yet we do not know whether the color of household evening light matters for sleep at large scale, or whether between-home associations reflect light acting on the night it is received. These questions are pressing in type 2 diabetes: sleep disturbance is common and feeds back on glucose regulation [22], melanopsin-driven responses may be blunted [23], and fragmented sleep interrupts the nightly fall in heart rate and sympathetic activity [24].

We used multispectral room sensors in about 1,500 homes of AI-READI, a cohort spanning the type 2 diabetes spectrum, to ask three questions. Is the color of evening home light associated with sleep duration and fragmentation? Does the association behave like an acute effect of light, appearing night to night within a home and growing with brightness and duration? Are sleep fragmentation and evening light color each associated with nocturnal heart rate? The analyses were exploratory: the main association emerged from an initial screen, and most subsequent tests were defined after it was seen.

## Methods

### Cohort

AI-READI (Artificial Intelligence Ready and Exploratory, formerly Equitable, Atlas for Diabetes Insights) is a cross-sectional study of adults aged 40 years or older at the University of Alabama at Birmingham, the University of California San Diego and the University of Washington [25,26]. Recruitment was designed to balance four diabetes stages, race and ethnicity, and sex [26]. After a study visit, participants wore devices at home for about 10 days. We analyzed release 3.0 (version 3.0.0) [27] under the AI-READI Data License Agreement (version 2.0) and its controlled-access tier under a data use agreement with Washington University in St. Louis (Oregon Health & Science University [OHSU] institutional review board STUDY00030782). Only group-level outputs left the analysis computers. Our other manuscripts on these data address light during sleep, get-ups and daytime near-infrared light.

### Evening light

Evening light was measured with an environmental sensor built on a multispectral chip (ams AS7341) with eight visible channels centered at 415 to 680 nm and a near-infrared channel at 910 nm [28,29]. Participants placed it in a frequently used room, where it recorded uncalibrated relative intensity every 5 seconds, so blue share is a share of the sensor signal, not of light power. The visible channels also respond to near-infrared light, so incandescent lamps and screens can read as blue (Supplementary Methods 1). The evening ran from local civil dusk to midnight. Evenings needed at least 80% of expected samples and 10 lit minutes, and homes at least 5 such evenings (Supplementary Methods 2).

Blue share was the 445 and 480 nm signal as a share of the eight visible channels, taken as the median across lit samples each evening, then across evenings, and reported per 5 percentage points (about 1.2 SD). The red-to-blue ratio was log2 of the 630 and 680 nm signal over the 445 and 480 nm signal. Brightness was the median summed visible signal while lit (log10 relative units), and lit minutes were counted in the first 3 hours after dusk. Homes whose near-infrared signal exceeded 0.455 of the visible signal were classed as near-infrared-rich, a profile typical of incandescent or halogen light (Supplementary Methods 2), and estimates in the remaining low near-infrared homes, a subgroup defined after the all-homes association was known, are reported alongside those in all homes.

#### Interpreting the exposure

Because the counts are uncalibrated, we simulated the sensor’s response [28,30] to standard light spectra (Supplementary Methods 1).

### Sleep and nocturnal heart rate

Participants wore a Garmin vívosmart 5, charged every 2–3 days [29]. Sleep-stage records of any label were merged across gaps of 60 minutes or less, and the sleep period ran from the start of the first to the end of the last light, deep or REM record of the evening’s longest episode of at least 3 hours. Total sleep was the light, deep and REM time within it, wake after sleep onset (WASO) the remainder, and efficiency total sleep as a percentage of the period. Each person’s usual value was the median across at least 3 nights. The nightly lowest sleeping heart rate was the 5th percentile of heart rate over minutes scored as asleep, and mean asleep heart rate, a dipping ratio, and Garmin’s stress score were also computed (Supplementary Methods 2).

### Covariates

The main model adjusted for age, sex (assigned at birth), race/ethnicity, site, season, diabetes stage, sensor room, evening brightness, and lit minutes. Sex and race/ethnicity were self-reported, and race/ethnicity (Hispanic of any race, or Asian, Black, White, more than one race, or other) was included as a marker of social and structural conditions that may shape both home lighting and sleep, not as a biological variable. Fewer than 11 homes without it were left out of fitted models. Slopes were compared by sex and by race/ethnicity with interaction terms (joint Wald tests) and, for race/ethnicity, across separately fitted group models (Cochran’s Q). Confounders were then added in blocks to the same homes: socioeconomic position and housing; vision (acuity and mesopic contrast sensitivity); BMI and HbA1c; smoking, alcohol and sleeping pills; and a depression score, last because it includes a sleep item (Supplementary Methods 2).

### Statistical analysis

#### Between homes

We regressed usual sleep outcomes on each exposure with the main-model covariates and heteroskedasticity-robust (HC3) standard errors, in all homes and low near-infrared homes. The analysis began with a screen of blue share, red share and the red-to-blue ratio against usual sleep onset, midpoint, duration and lights-off time (12 tests, Bonferroni), which total sleep passed without sex and race/ethnicity (adjusted p = 0.02 and 0.03) but not with them (0.056 and 0.069). WASO and efficiency were added once the total-sleep association was known. We examined the shape (fifths of blue share), extreme homes, devices, residual twilight, and room temperature, and fitted adjusted models after multiple imputation of missing covariates and in complete cases, with E-values [31] (Supplementary Methods 2).

#### Tests of a light effect

An acute effect should appear night to night within homes and grow with dose. In night-level data from people with at least 5 nights, one model split blue share, brightness, lit minutes and a weekend indicator into each home’s mean and the night’s deviation from it, with person-clustered errors and a Wald test comparing within- and between-home slopes. We also compared nights at least 1 SD bluer or warmer than usual with the home’s other nights, tested the previous 3 or 5 evenings, with the next evening as a falsification test, and tested dose as interactions with brightness (per 10-fold) and lit minutes (per 60 minutes). Two tests were dated before they were run: blue and red (630 and 680 nm) shares in one model (2 October 2026), and a smaller WASO slope with self-reported cataract, which filters short-wavelength light [32] (1 October 2026).

#### Fragmentation and heart rate

Cardiac analyses used nights with heart rate recorded in at least half of the sleep period’s minutes. Within persons, nightly markers were regressed on WASO (per 30 minutes) with person fixed effects, adjusted for sleep-period length. Between people, usual markers were regressed on usual WASO and, separately, on the light exposures. The product of the exposure–WASO and WASO–marker associations, with bootstrap intervals, is reported as a description, not as mediation.

#### Exploratory status and multiple testing

All analyses are exploratory except the cataract test, the red-versus-blue test, and four cardiac tests dated 8 October 2026. The analysis plan, frozen on 8 October 2026 after the main results were known, grouped tests into families with their own corrections (Supplementary Table 8). Because these families were set after the results they govern, the corrections describe the strength of the evidence rather than control error.

#### Dated amendments

Further checks had designated estimates and decision rules dated before they were run (amendment 3, 2 November 2026; Supplementary Methods 2). Sex and race/ethnicity became available after the main analyses. An amendment dated before they were linked to any light, sleep or heart-rate data (amendment 4, 3 December 2026) added them to every model with person-level covariates, made those estimates primary, and specified that a change of 15% to 33% in any of ten designated estimates, under the November thresholds, puts both estimates side by side. A later correction to the robust variance changed no estimate but changed some confidence limits and one decision-rule verdict (Supplementary Methods 3).

#### Software and code

Analyses used Python 3 with pandas and statsmodels. A generative AI tool (Claude, Anthropic) helped write the code from the authors’ specifications. The authors reviewed it and tested it on synthetic data, and the tool saw group-level summaries only. An independent re-derivation of the exposures agreed closely (Spearman 0.993 to 0.998).

## Results

### Sample and exposure

Of 2,280 participants with clinical data, 2,231 had environmental-sensor files (Figure 1). In the main analysis, 1,743 homes had at least 5 eligible evenings, and 1,512 of them also had at least 3 nights of Garmin sleep (1,293 with a low near-infrared profile). Participants were 59% female, 37% White, 22% Asian, 21% Black and 18% Hispanic (Table 1). Age, sex, education, and HbA1c were similar across blue-share thirds. The bluest third had more Birmingham homes (45% vs 29% in the lowest third), more Black participants (27% vs 19%), more insulin users, higher BMI, and more food insecurity, and a third of its homes had a near-infrared-rich profile, which this sensor reads as blue. Blue share differed more between homes than between nights (SD 4.1 against 2.0 points), and home values were highly repeatable (reliability 0.96 to 0.97).

**Figure 1.**
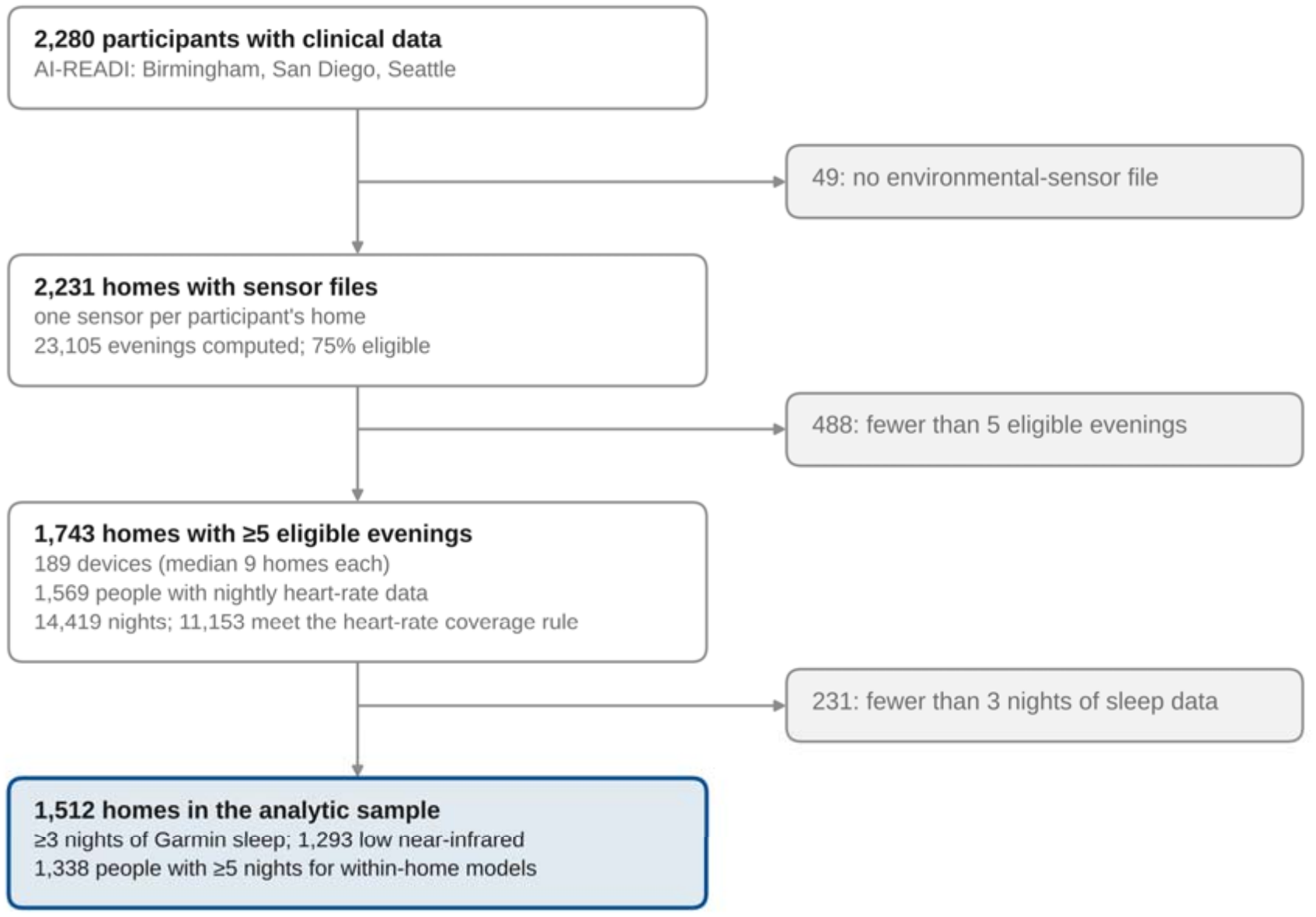
Participant flow. Three exclusions reduced the 2,280 participants to 1,512 analyzable homes. Because an eligible evening needed at least 10 lit minutes, homes kept dark through the evening were among those excluded. Each participant’s home had one sensor, so participants and homes are counted alike. Evening counts come from the independent re-derivation of the sensor files; inclusion (at least 5 eligible evenings) follows the main analysis, and every included home was also eligible in the re-derivation.

**Table 1.**
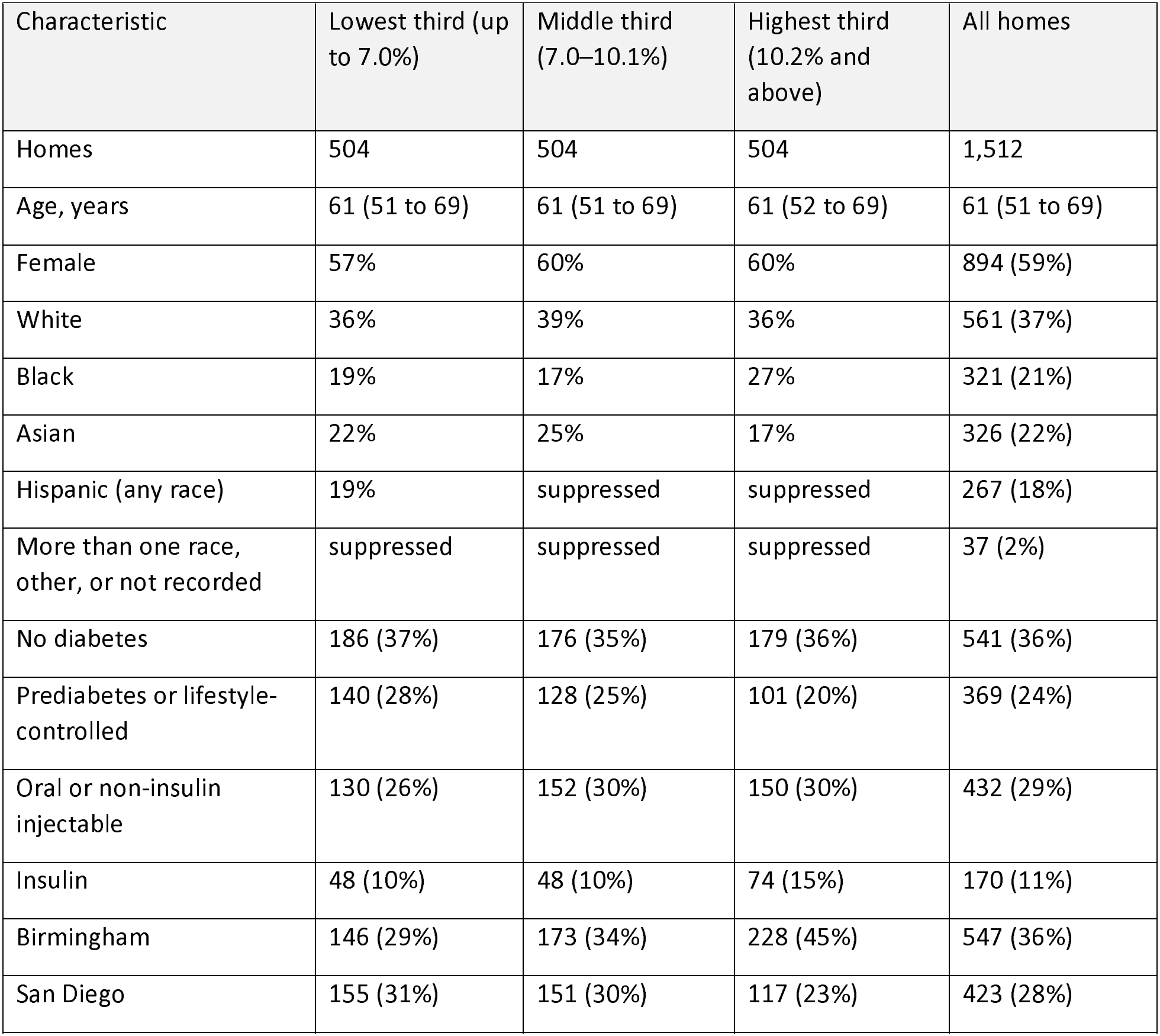
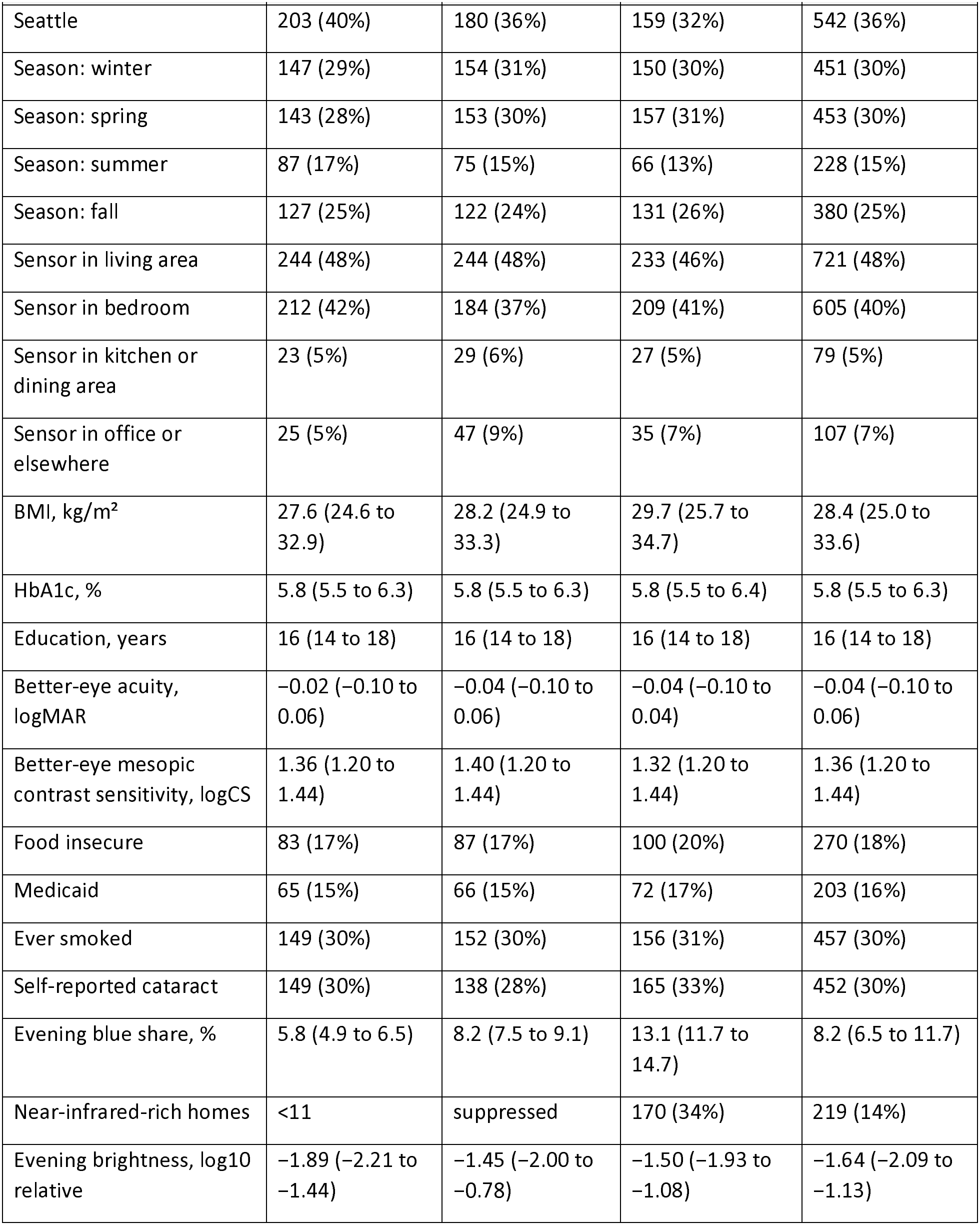
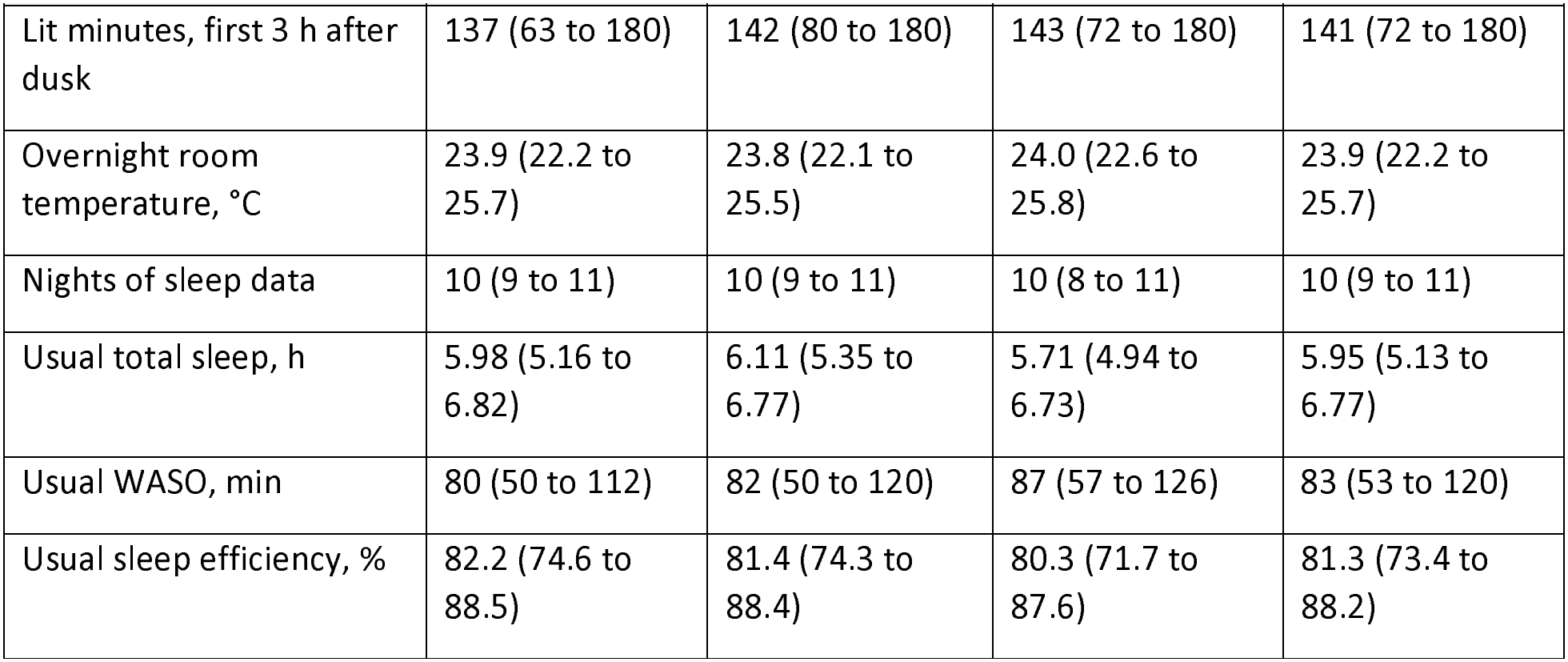
Characteristics of the 1,512 homes by blue-share third. Median (IQR) or n (%); percentages among homes with the item; counts under 11 suppressed, with a second count in the same row suppressed so the first cannot be calculated from the total; office and other rooms are combined for the same reason. Sex and race/ethnicity are self-reported, come from AI-READI’s controlled-access tier and are shown as percentages of all homes in each third and as n (%) of all 1,512 homes; “suppressed” marks cells hidden so that no group of fewer than 11 homes can be recovered (the Hispanic percentages in the middle and highest thirds would, with the other rows, reveal the size of the small combined group there).

### Evening spectrum and sleep

Each 5-point higher blue share was associated with 6.5 minutes shorter usual sleep (95% CI 2.0 to 11.1), 5.3 minutes more WASO (1.8 to 8.8) and 1.2 points lower efficiency (0.5 to 1.9; Table 2), against 7.4, 6.0 and 1.4 without sex and race/ethnicity. Counting unrecorded time as sleep, or keeping only well-recorded nights, changed neither slope materially (Supplementary Results). In low near-infrared homes, sleep was 8.8 minutes shorter (3.8 to 13.9) and WASO 6.4 minutes longer (2.4 to 10.4). On the designated near-infrared-clean exposure, sleep was 8.6 minutes shorter (2.0 to 15.1) and WASO 5.1 minutes longer (1.0 to 9.2), although in the same homes total sleep kept 0.79 of its estimate, just short of the designated 0.80. Sleep onset and wake-up were not associated with blue share (Supplementary Table 15), so shorter sleep reflected more wake. Brightness, lit minutes and the near-infrared ratio were not associated with sleep (Supplementary Tables 11 and 15).

**Table 2.** Evening spectrum and usual sleep, with sex and race/ethnicity in every model. Brackets give the estimate without sex and race/ethnicity.

| Sample and model | Exposure | Total sleep, min | WASO, min | Efficiency, points | Homes |
|---|---|---|---|---|---|
| All homes | Blue share | −6.5 (−11.1 to −2.0) [−7.4] | +5.3 (1.8 to 8.8) [+6.0] | −1.2 (−1.9 to −0.5) [−1.4] | 1,512 |
| All homes | Red-to-blue | +6.8 (2.0 to 11.7) [+7.7] | −5.7 (−9.5 to −1.9) [−6.4] | +1.3 (0.6 to 2.0) [+1.4] | 1,512 |
| Low near-infrared homes | Blue share | −8.8 (−13.9 to −3.8) [−9.7] | +6.4 (2.4 to 10.4) [+7.0] | −1.4 (−2.2 to −0.7) [−1.6] | 1,293 |
| Low near-infrared homes | Red-to-blue | +8.6 (3.4 to 13.7) [+9.2] | −6.4 (−10.5 to −2.3) [−7.0] | +1.4 (0.6 to 2.2) [+1.6] | 1,293 |
| Homes with near-infrared-clean samples (designated; amendment 3) | Blue share | −8.6 (−15.1 to −2.0) [−9.2] | +5.1 (1.0 to 9.2) [+5.3] | not run | 900 to 1,000 (see note) |
| All homes, + overnight room temperature | Blue share | −6.2 (−10.8 to −1.7) [−6.8] | +5.3 (1.8 to 8.9) [+6.0] | not run | 1,512 |
| Homes with every covariate, main-model covariates | Blue share | −7.8 (−13.6 to −2.0) [−8.8] | +5.1 (1.0 to 9.3) [+6.2] | −1.3 (−2.1 to −0.5) [−1.5] | 1,127 |
| + socioeconomic position and housing | Blue share | −7.4 (−13.3 to −1.5) [−8.2] | +5.1 (0.9 to 9.3) [+6.1] | −1.2 (−2.1 to −0.4) [−1.5] | 1,127 |
| + vision | Blue share | −7.4 (−13.4 to −1.5) [−8.2] | +5.0 (0.8 to 9.2) [+6.0] | −1.2 (−2.1 to −0.4) [−1.4] | 1,127 |
| + BMI and HbA1c | Blue share | −6.9 (−12.7 to −1.0) [−7.5] | +4.6 (0.5 to 8.7) [+5.4] | −1.1 (−1.9 to −0.3) [−1.3] | 1,127 |
| + smoking, alcohol, sleeping pills (fully adjusted) | Blue share | −6.7 (−12.5 to −0.8) [−7.2] | +4.3 (0.2 to 8.4) [+5.1] | −1.1 (−1.9 to −0.3) [−1.2] | 1,127 |
| + depression score | Blue share | −6.8 (−12.7 to −1.0) [−7.4] | +4.2 (0.1 to 8.3) [+5.0] | −1.1 (−1.9 to −0.3) [−1.2] | 1,127 |
| Low near-infrared homes with every covariate, fully adjusted | Blue share | −8.6 (−15.3 to −1.8) [−9.1] | +4.4 (−0.2 to 9.0) [+5.3] | −1.2 (−2.1 to −0.3) [−1.4] | 963 |
| All homes, fully adjusted, multiple imputation | Blue share | −5.4 (−10.0 to −0.9) [−5.8] | +4.7 (1.3 to 8.2) [+5.1] | −1.1 (−1.7 to −0.4) [−1.1] | 1,512 |

Rows from "Homes with every covariate" through the low near-infrared row use complete cases. The last row imputes missing covariates in all homes (20 imputations, Rubin's rules). Low near-infrared homes are a sensor profile, not a confirmed lamp type; the subgroup was defined after the all-homes association was known. The near-infrared-clean row (amendment 3) uses offset-corrected lit samples with a near-infrared ratio of 0.10 or less and at least 10 times the summed quantization step, in homes with at least 5 evenings of 10 such lit minutes. This exposure was designated before the run and stands beside the main row. Its home count is given as a range, because it lies within 10 of another count in this table. The bracketed imputed efficiency estimate comes from a separate run without sex and race/ethnicity. Supplementary Table 15 gives the bracketed estimates with their CIs.

Correcting for the sensor’s near-infrared response left the total-sleep slope intact and kept 0.75 of the WASO slope, although the correction may be too large (Supplementary Results and Table 15). Estimates were similar on samples well above the sensor’s noise floor (−8.5 minutes, −14.0 to −3.0, and +5.4, 1.7 to 9.1) and for light in the 3 hours before sleep onset (Supplementary Table 15).

The association was concentrated in the bluest fifth of homes (median blue share 14.4%; Figure 2; linearity not rejected, p = 0.66 and 0.71). Compared with the lowest fifth, these homes had 13.4 minutes shorter usual sleep (1.8 to 25.1) and 8.6 minutes longer WASO (−0.6 to 17.8), against 15.8 and 10.6 without sex and race/ethnicity, whereas fifths 2 to 4 had CIs including zero (Supplementary Tables 4 and 15). In imputed, fully adjusted models, homes above the bluest-fifth cut of 12.6% slept 14.0 minutes less (4.4 to 23.6) and had 7.9 minutes more WASO (0.3 to 15.4). Total sleep held across trimming, robust regression, device, twilight and temperature checks (−6.2 to −8.2 minutes), whereas WASO fell by 14% to 37% (Supplementary Tables 7 and 15).

**Figure 2.**
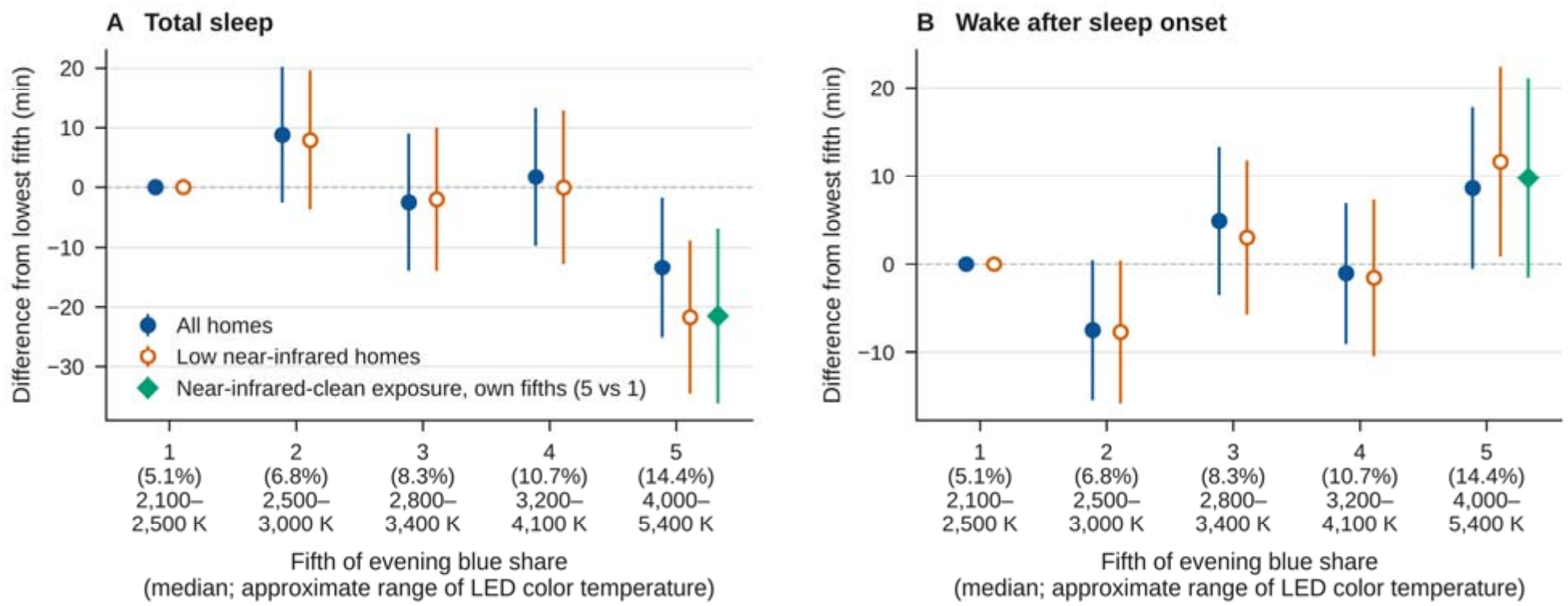
Usual sleep by fifth of evening blue share. The panels show the difference in usual total sleep (A) and WASO (B) from the lowest fifth, with 95% CIs, adjusted for the main-model covariates. Filled circles show all homes, and open circles show low near-infrared homes. Fifths are cut on all homes. Green diamonds show the bluest against the lowest fifth on the designated near-infrared-clean exposure, with fifths re-cut on that exposure (Supplementary Results). Beneath each fifth’s number are its median blue share and the range of color temperature that the light at the sensor would have at that blue share if it came from a single white LED (simulation; Supplementary Methods 1). These ranges apply at each fifth’s median rather than defining bins, are rounded to 100 K and span only lamp type and calibration. They do not apply to near-infrared-rich homes. The fifths contain 311, 300, 304, 290 and 307 homes (all homes). The number of low near-infrared homes per fifth is not shown, because combined with these counts and the Table 2 total, it would reveal a group of fewer than 11 homes. Estimates include sex and race/ethnicity. Supplementary Table 15 gives them, and the estimates without sex and race/ethnicity, with CIs.

The contrast was largest in low near-infrared homes, where the bluest fifth slept 21.7 minutes less than the lowest (8.9 to 34.5; p < 0.001) and had 11.7 minutes more WASO (0.9 to 22.4; p = 0.03; Figure 2). With fifths re-cut on the near-infrared-clean exposure, the total-sleep contrast was 20.2 minutes (5.5 to 34.9; p = 0.007), and after near-infrared correction 16.0 minutes (1.8 to 30.1; p = 0.03; Supplementary Table 15).

In the 1,127 homes with every covariate, adjustment for socioeconomic position, housing, vision, BMI, HbA1c, smoking, alcohol, and sleeping pills reduced both estimates by 15%. With missing covariates imputed in all 1,512 homes, the fully adjusted estimates were 5.4 minutes shorter sleep (0.9 to 10.0) and 4.7 minutes more WASO (1.3 to 8.2), with E-values of 1.3 and 1.4 (1.1 and 1.2 for the CI limits). Vision did not change the slope (Supplementary Tables 3 and 15).

Adding sex and race/ethnicity reduced the designated estimates by 7% to 19% (Supplementary Table 13). We found no evidence that the association differed by sex, although this comparison was imprecise (male minus female participants: total sleep −0.7 minutes, −10.1 to 8.6; WASO +0.2, −6.7 to 7.2). In exploratory tests, the total-sleep slope varied by race/ethnicity (p = 0.08 for interaction terms in the main model; p = 0.02 across separate group models): White −12.1 minutes (−19.3 to −4.9), Hispanic −9.9 (−21.0 to 1.1), Black +0.9 (−8.9 to 10.7) and Asian +0.3 (−9.3 to 9.8). WASO slopes did not vary (p = 0.85). Near-infrared-rich homes were about as common among Black (17%), White (16%) and Asian (13%) participants (the Hispanic share is suppressed), and in low near-infrared homes the variation was smaller (p = 0.32; Supplementary Table 13).

### Tests of a light effect

#### Within versus between homes

In 11,518 nights from 1,338 people, bluer evenings than usual were not followed by shorter sleep (+3.9 minutes per 5 points; 95% CI −0.7 to 8.4; Table 3; Figure 3), whereas between homes, in the same model, sleep was 7.1 minutes shorter (2.5 to 11.8). A same-night effect would have given about −5.3 minutes within homes, and the CI excludes even half of that unless nightly readings track exposure poorly (reliability below about 0.25; Supplementary Table 15). The within-home slope was also null in the two bluest fifths (+4.55; −1.68 to 10.78) and in the 2 hours before sleep onset (+0.3; −3.6 to 4.2). Nights above the 12.6% cut were not followed by shorter sleep (+1.12; −7.85 to 10.09), but this CI cannot exclude half the between-home step (−7.68). For WASO, the within-home test was inconclusive (+1.6, −1.5 to 4.7, against +4.3 between homes). Bluer light over the previous 5 evenings went with longer WASO (+9.6; 1.2 to 17.9), whereas the next evening’s light, a falsification test, did not (+1.9; −1.0 to 4.9). There was no such association over 3 evenings or for total sleep (Supplementary Table 9).

**Figure 3.**
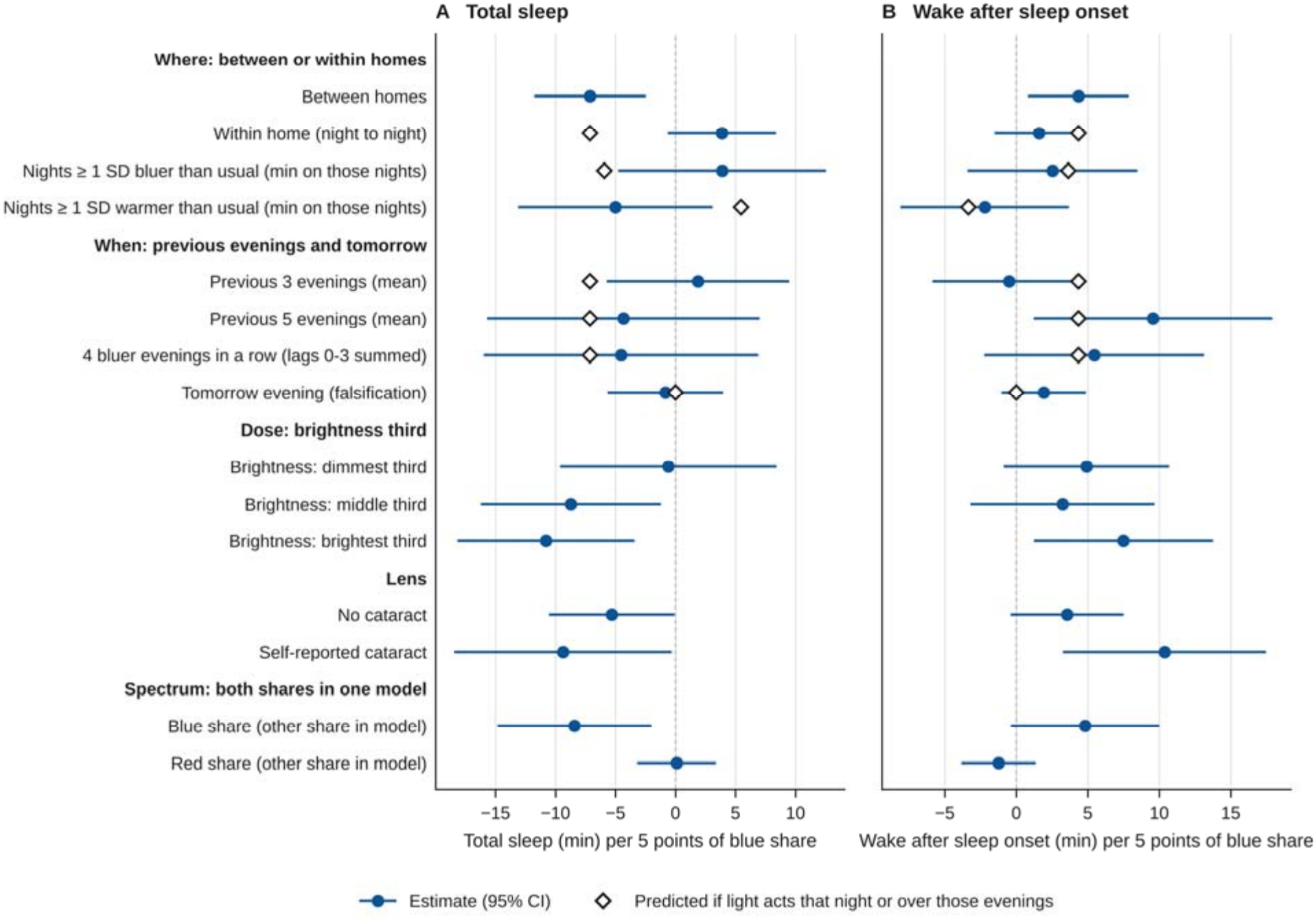
Tests of a light effect. Slopes per 5 points of blue share for usual total sleep (A) and WASO (B), with 95% CIs, grouped by the question each test asks. Where: between homes, within homes from night to night, and nights at least 1 SD bluer or warmer than the home’s usual level (minutes on those nights). When: the mean of the previous 3 or 5 evenings, four bluer evenings in a row (lags 0 to 3 summed) and the following evening (falsification test). Dose: slopes by brightness third. Lens: slopes without and with self-reported cataract. Spectrum: blue and red shares in one model, in low near-infrared homes. Open diamonds mark the value expected if a linear same-night effect equal to the between-home slope acted on that night or over those evenings. If the association across homes is concentrated in the bluest fifth, the expected values would be smaller. Between-home slopes, and the expected values built from them, include sex and race/ethnicity.

**Table 3.** Tests of a light effect (exploratory except the cataract and red-versus-blue tests).

| 3A. Within versus between homes, per 5 points of blue share (1,338 people, 11,518 nights; person-clustered errors; sex and race/ethnicity enter the between-home part, and brackets give the between-home estimates without them; every night-varying term split into within- and between-home parts, with the within-home slopes identical under explicit person fixed effects; 90% CI for the within-home total-sleep slope 0.1 to 7.7, and −0.2 to 7.3 without the nights of more than 16 hours of sleep, from the run without sex and race/ethnicity, on which within-home slopes do not depend). |  |  |  |  |  |  |
| Term | Total sleep, min | WASO, min |  |  |  |  |
|---|---|---|---|---|---|---|
| Within home (the night's deviation) | +3.9 (−0.7 to 8.4) | +1.6 (−1.5 to 4.7) |  |  |  |  |
| Term | Total sleep, min | WASO, min |  |  |  |  |
| Between homes (the usual level) | −7.1 (−11.8 to −2.5) [−8.1] | +4.3 (0.8 to 7.9) [+5.2] |  |  |  |  |
| Difference, within minus between | +11.0 (4.5 to 17.5); p < 0.001 | −2.8 (−7.4 to 1.9); p = 0.25 |  |  |  |  |
| 3B. Dose: brightness thirds and duration of lit time. Thirds, their reliability, and quantization steps come from the 1,743 homes with sensor data; slopes use the 1,512 homes with sleep data. |  |  |  |  |  |  |
| Brightness third | Homes | Reliability of home value | Blue signal, quantization steps | Total sleep slope, min (95% CI) | WASO slope, min (95% CI) |  |
| Dimmest | 584 | 0.96 | 2.5 | −0.6 (−9.6 to 8.4) | +4.9 (−0.9 to 10.7) |  |
| Middle | 579 | 0.96 | 10 | −8.7 (−16.2 to −1.2) | +3.2 (−3.2 to 9.7) |  |
| Brightest | 580 | 0.97 | 72 | −10.8 (−18.2 to −3.4) | +7.5 (1.2 to 13.8) |  |
| Change in slope per 10-fold brighter | 1,512 |  |  | −6.0 (−12.5 to 0.6); p = 0.08 | +0.3 (−4.3 to 4.9); p = 0.89 |  |
| Change in slope per 60 more lit minutes | 1,512 |  |  | −2.7 (−7.6 to 2.2); p = 0.28 | −2.0 (−5.3 to 1.4); p = 0.25 |  |
| 3C. Lens tests: WASO slope by self-reported cataract and, within cataract, by age-adjusted better-eye mesopic contrast sensitivity. Home counts within 10 of a total are shown as bounds or ranges, so the number of homes missing an item cannot be worked out. |  |  |  |  |  |  |
| Group | Homes | WASO slope, min |  |  |  |  |
| No self-reported cataract | >1,049 | +3.6 (−0.4 to 7.5) |  |  |  |  |
| Self-reported cataract | 452 | +10.4 (3.3 to 17.5) |  |  |  |  |
| Difference (dated test) | >1,501 | +6.8 (−1.2 to 14.9); one-sided p = 0.95 (predicted negative) |  |  |  |  |
| Cataract, lower contrast-sensitivity half | 220 to 230 | +11.5 (1.1 to 21.9) |  |  |  |  |
| Cataract, upper contrast-sensitivity half | 220 to 230 | +7.5 (−1.7 to 16.7) |  |  |  |  |
| Upper minus lower half (exploratory) | >441 | −4.0 (−18.0 to 9.9); one-sided p = 0.71 (predicted positive) |  |  |  |  |
| 3D. Large night-to-night changes: nights at least 1 SD (2.0 points) bluer or warmer than usual compared with the same home's other nights (person fixed effects; brightness, lit minutes and weekend held fixed). The predicted columns apply the linear between-home slope to the mean change. If the association between homes is concentrated in the bluest fifth (Figure 2), most of these nights would be expected to change less. |  |  |  |  |  |  |
| Contrast with usual nights | Nights | Mean change, points | Total sleep, min | Predicted | WASO, min | Predicted |
| At least 2.0 points bluer | 938 | +4.2 | +3.9 (−4.8 to 12.5) | −5.9 | +2.5 (−3.4 to 8.5) | +3.6 |
| At least 2.0 points warmer | 986 | −3.8 | −5.0 (−13.1 to 3.1) | +5.5 | −2.2 (−8.1 to 3.7) | −3.4 |

#### Dose

Across brightness thirds, the sleep-duration slope steepened (−0.6, −8.7 and −10.8 minutes; change per 10-fold brighter −6.0, −12.5 to 0.6), as either a dose effect or coarser measurement in dim homes would predict. The WASO slope did not (+0.3; −4.3 to 4.9), and lit minutes changed neither (Table 3B). These tests had 80% power only for changes of about 9 and 7 minutes per 10-fold.

#### Red versus blue, and the lens

In low near-infrared homes, with both shares in one model, blue share kept its association with sleep duration (−8.4 minutes per 5 points; −14.8 to −2.0), less clearly with WASO (+4.8; −0.4 to 10.0), while red share lost its (Supplementary Tables 5 and 15). Because the shares are compositional, this means only that the association follows the blue end of the sensor signal. The dated cataract test could not discriminate, because the item mixes operated and unoperated lenses (minimum detectable difference 11.5 minutes; Supplementary Tables 1 and 15).

### Sleep fragmentation and nocturnal heart rate

Within persons, on nights meeting the heart-rate coverage rule, a night with 30 more minutes of WASO had a lowest asleep heart rate 0.41 bpm higher (0.37 to 0.46; Table 4; Figure 4). Across 1,284 people, each SD (54 minutes) more usual WASO was associated with a 1.1 bpm higher lowest asleep heart rate (0.6 to 1.5) and less nocturnal dipping.

**Figure 4.**
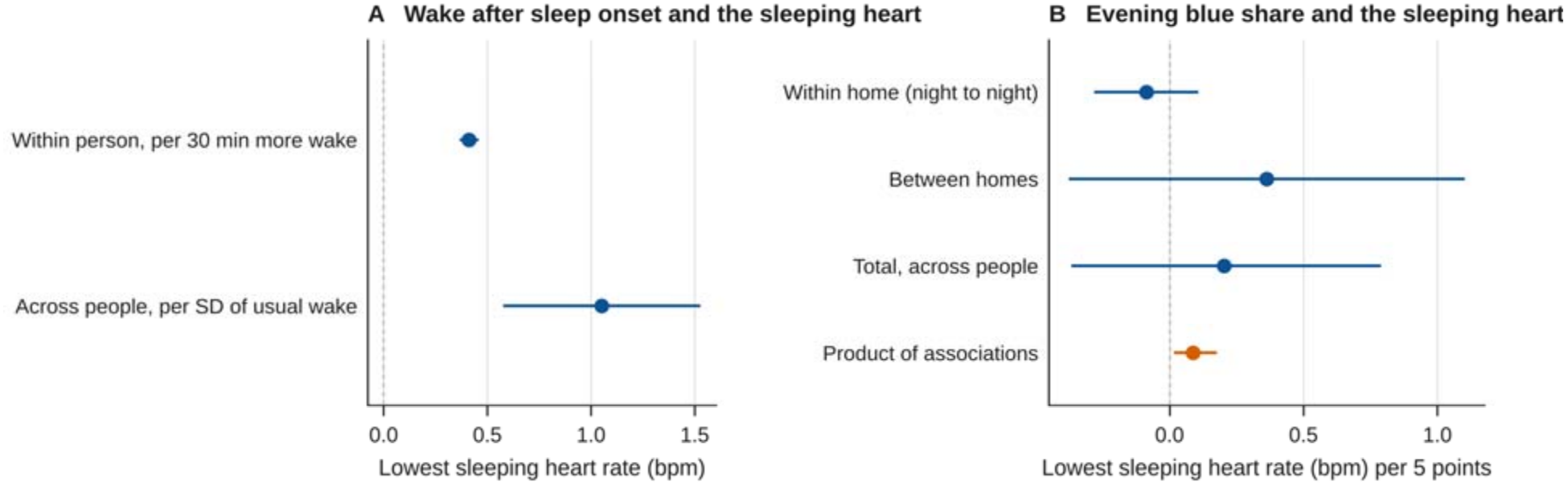
Sleep fragmentation and the sleeping heart. (A) Lowest sleeping heart rate (5th percentile over asleep minutes) per 30 minutes more WASO within person, and per SD of usual WASO across people. (B) Lowest sleeping heart rate per 5 points of blue share: within home from night to night, between homes, the total across people, and the product of the blue share–WASO and WASO–heart rate associations (2,000 bootstrap resamples; a description, not mediation). The within- and between-home estimates come from 1,029 people (8,385 nights), and the total and the product from 1,284 people. All estimates use nights meeting the heart-rate coverage rule. Between-person estimates include sex and race/ethnicity.

**Table 4.**
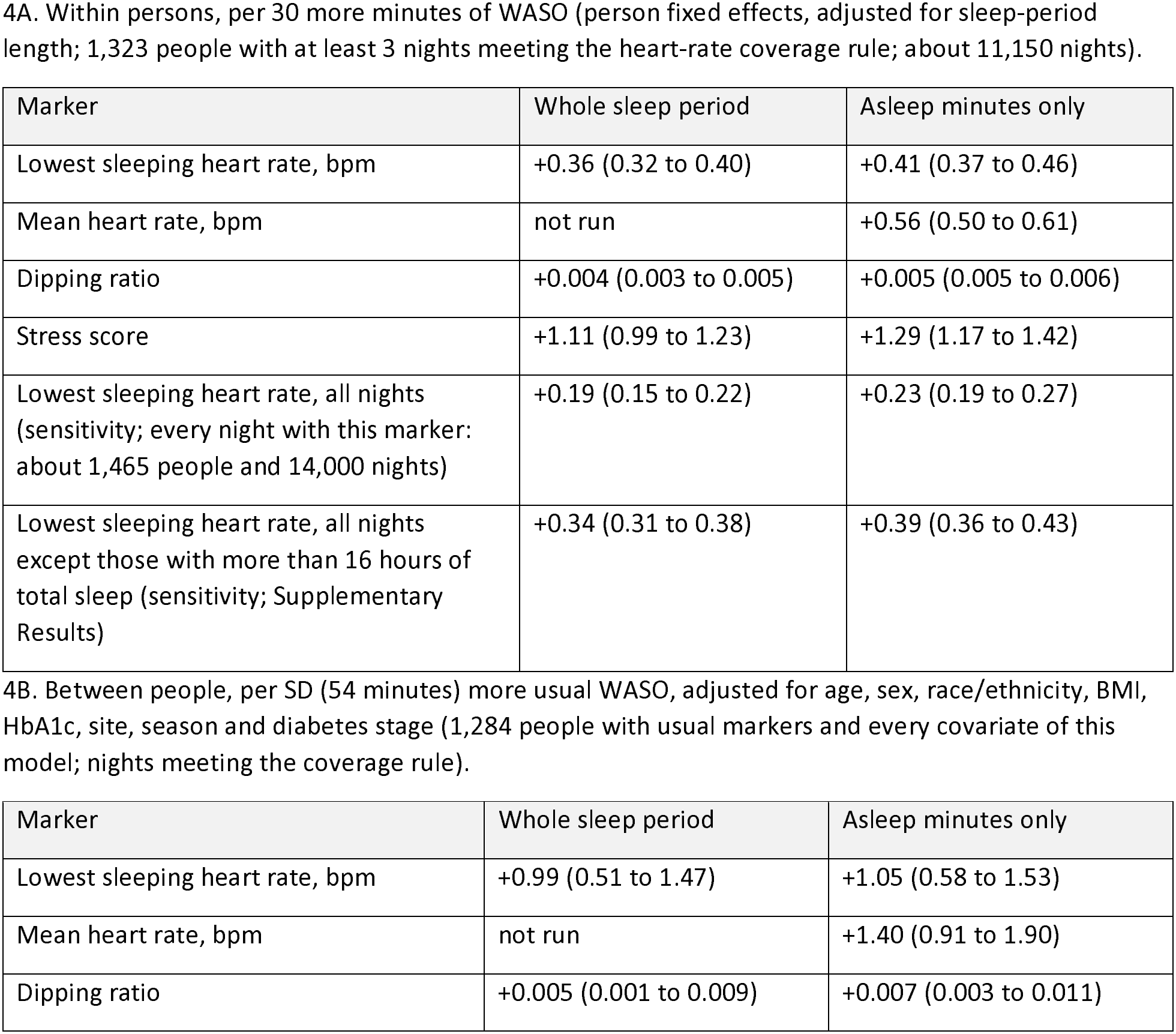
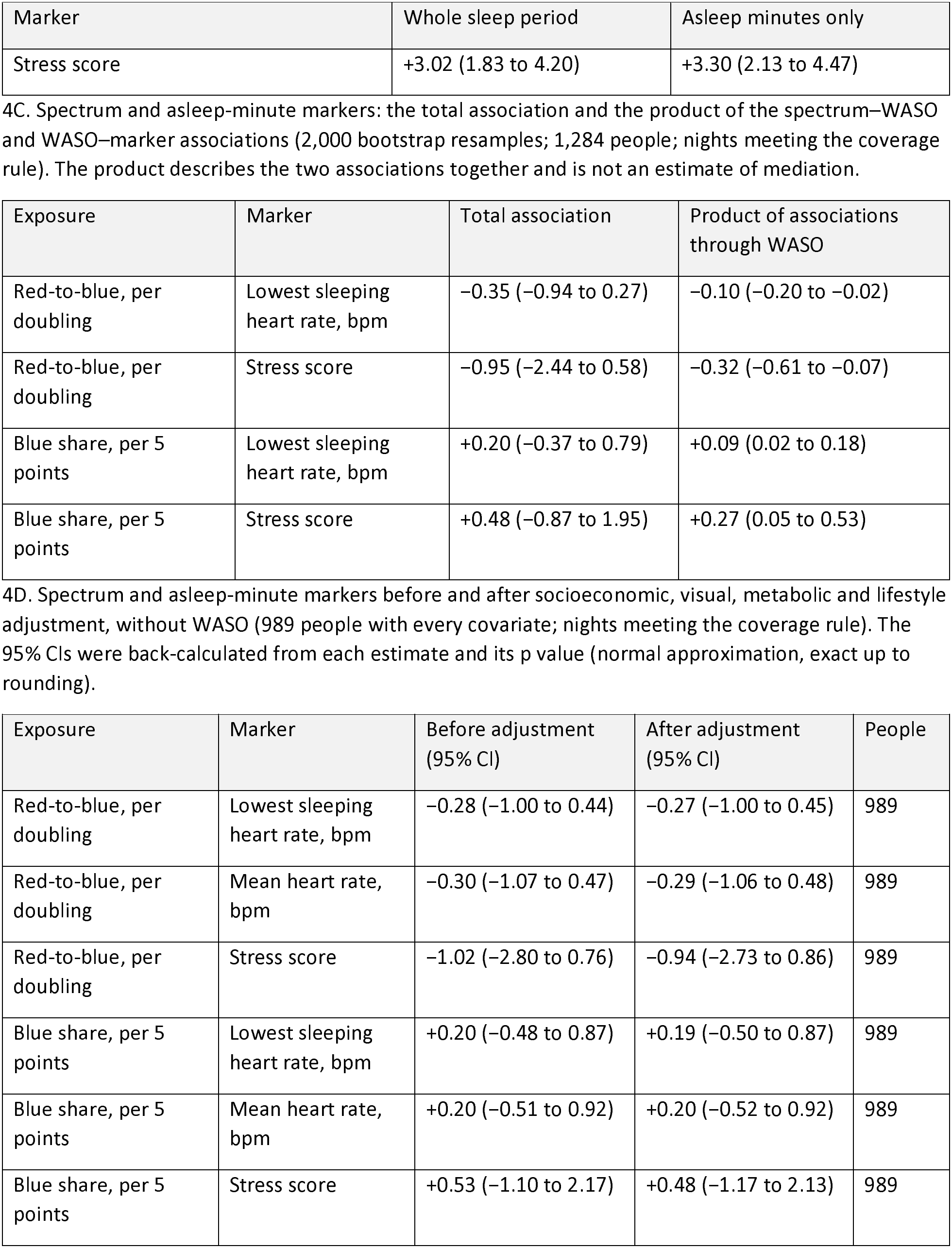
Sleep fragmentation and nocturnal cardiac markers.

However, blue share was not associated with these markers: per 5 points, the lowest asleep heart rate differed by 0.20 bpm (−0.37 to 0.79), and a bluer evening than usual did not change that night’s heart rate (−0.09 bpm; −0.28 to 0.11). The product of the blue share–WASO and WASO–heart rate associations was 0.09 bpm (0.02 to 0.18).

## Discussion

Across about 1,500 homes, a higher evening blue share was associated with shorter, more fragmented sleep. The association was robust and specific: sex and race/ethnicity changed it by about a tenth and other measured factors by a further 15%, it was larger in homes with little near-infrared light, and brightness, lit time and near-infrared light showed no association. It was concentrated in the bluest fifth, which slept 13 minutes less than the lowest. The WASO association was consistent across race/ethnicity groups, whereas the total-sleep association was seen mainly in White participants, which may reflect chance across four exploratory comparisons or confounding that differs by group.

For total sleep, linear tests found no same-night association, even in the bluest homes or the 2 hours before sleep onset, unless a room sensor tracks nightly exposure poorly. WASO behaved differently. Within persons, bluer light over the previous 5 evenings went with 9.6 more minutes of WASO, in the direction of the between-home association, whereas the next evening’s light, a falsification test, did not. An effect that builds over days would produce this, much as five evenings of reading on a light-emitting device delayed circadian timing [2], and it agrees with more wakefulness after bedtime on evenings brighter in melanopic light than usual [15]. Because the 3-evening mean showed no association and the 5-evening mean varied little within persons (SD 0.8 points), this needs confirmation over weeks.

### Habitual or acute?

Four explanations fit a total-sleep association seen only between homes. First, a cumulative effect could build over weeks without appearing night to night, because spectrum varies less within a home than between homes. Second, household confounding: socioeconomic adjustment removed 0% to 6% of the association, and E-values of 1.3 to 1.4 (1.1 to 1.2 for the CI limits) leave room for unmeasured factors such as screen use. Third, poor sleepers may light their homes differently. Finally, measurement could link reading and outcome: unrecorded time and dim samples did not, but screens could not be assessed, and near-infrared light read as blue may carry part of the WASO association.

### What blue share measures

In our simulation (Supplementary Methods 1), for blue-pumped phosphor LEDs, 5 points near the cohort median is roughly warm white (about 2,770–3,350 K) against neutral or cool white (3,750–4,940 K) at the sensor, with a 32% to 46% higher melanopic daylight efficacy ratio. Because every visible channel also responds beyond 720 nm, incandescent and halogen light can read like a cool-white LED while carrying the melanopic content of a warm one, which would dilute an association with melanopic light. As this would predict, the bluest-fifth contrast was larger in homes without such lamps: the bluest fifth, whose light read like neutral to cool-white LEDs (about 4,000–5,400 K), slept about 22 minutes less than the warmest fifth (about 2,100–2,500 K), and about 20 on the near-infrared-clean exposure. As a contrast of extremes in a subgroup defined after the main result, this gauges a possible effect’s size but mirrors a household’s choice of lamps.

A room sensor captures a room’s spectral balance far better than the light reaching the eye, so blue share may mark how households light their evenings rather than a retinal dose.

### Comparison with other studies

To our knowledge, this is the largest study pairing fixed home spectral sensing with device-measured sleep, about 25 times the size of earlier wearable spectral studies [15,17]. Usual WASO was long (median 83 minutes) and sleep short (5.95 hours) beside actigraphy in older adults [33], whereas earlier Garmin models overestimated sleep in young adults [34], so absolute values reflect the device and our sleep-period rules.

### Fragmentation and the sleeping heart

Nights with more wakefulness had higher heart rate even during asleep minutes, consistent with arousal-related sympathetic activity carrying into sleep [24], although Garmin’s staging uses heart rate.

Blue share was not associated with sleeping heart rate, habitually or acutely, although a modest effect is not excluded.

### Strengths and limitations

Strengths include eight-channel sampling every 5 seconds for about 10 days in about 1,500 homes; same-night light, sleep and heart rate in a cohort recruited to balance diabetes stage, sex and race/ethnicity; tests of timing; staged adjustment with imputation and E-values; and an analysis history (Supplementary Table 6).

#### Limitations

- **Design**. Cross-sectional associations cannot establish causation or direction, and most analyses were exploratory. The confirmatory test will be a replication in the next AI-READI release.
- **Exposure**. One room sensor does not measure personal exposure at eye level. Translations to color temperature and melanopic content are simulated, not validated on the study’s devices.
- **Sleep staging**. Consumer wrist devices agree only moderately with polysomnography [34], and the vívosmart 5 has not been validated in older adults or people with diabetes. Its staging uses heart rate, which autonomic neuropathy can alter, and wrist photoplethysmography may perform differently across skin tones [36].
- **Confounding and selection**. Removing a third of either slope would need a confounder with a partial R^2^ of about 0.025 with both blue share and sleep [35] (Supplementary Table 13). Screen use was not measured, and AI-READI’s medication file covered fewer than 11 of these participants, so heart-rate-lowering drugs could not be examined. Excluded homes, dark homes among them, could differ, and a recruited cohort aged 40 or older from three urban academic centers may not generalize.

### Implications

If causal, the association would matter for sleep health. In our simulation, replacing a 4,000 K white LED with a 2,700 K one lowers blue share by roughly 5 points (Supplementary Table 10), about 5 to 7 minutes of sleep a night at the adjusted slopes, in adults across the type 2 diabetes spectrum, in whom short sleep has been linked to poorer glycemic control [37]. Lighting is set at the household level and is inexpensive to change, so a small effect could add up across a population [38], although the move to LED lighting can raise or lower evening melanopic light, depending on the lamps chosen [15]. Because effects may build over several evenings, a trial that replaces lamps [19] should measure sleep over weeks, not one night.

## Conclusions

Homes with bluer evening light had shorter, more fragmented sleep after adjustment for sex, race/ethnicity and measured confounders, most clearly in homes without incandescent-type lighting. Fragmented sleep, but not blue share, went with a higher sleeping heart rate. Weeks-long lighting trials could distinguish household differences, cumulative light effects and measurement.

## Data Availability

AI-READI data (release 3.0, version 3.0.0, doi:10.60775/fairhub.3) are available through FAIRhub under the AI-READI Data License Agreement (version 2.0). Sex and race/ethnicity are in AI-READI's controlled-access tier, available to approved researchers under a data use agreement with Washington University in St. Louis. The authors cannot share participant-level data. The analysis plans and code are available from the corresponding author on request.

## Tables

All estimates (95% CIs) are per 5 points of blue share or per doubling of the red-to-blue ratio. Unless noted, estimates come from the main model (age, sex, race/ethnicity, site, season, diabetes stage, sensor room, evening brightness, lit minutes) with HC3 robust errors. Models with sex and race/ethnicity leave out fewer than 11 homes without recorded race/ethnicity (imputed models keep them), and the counts shown are those of the full samples.

## Declarations

### Ethics

Secondary analysis of de-identified data under the AI-READI Data License Agreement (version 2.0) and, for the controlled-access tier, a data use agreement between Washington University in St. Louis and OHSU (OHSU institutional review board STUDY00030782; determined not to be human research on September 28, 2026). AI-READI participants provided written informed consent at the three study sites.

### Author contributions

W.P.: software, validation, formal analysis, writing (original draft, review, and editing). D.W.P.: conceptualization, methodology, software, formal analysis, data curation, writing (original draft, review, and editing), supervision, project administration.

## Acknowledgment

We thank the AI-READI participants and the AI-READI Consortium, and Washington University in St. Louis, the AI-READI data licensor, which provided the controlled-access variables.

## Declaration of generative AI and AI-assisted technologies in the writing process

During the preparation of this work the authors used Claude (Anthropic) in order to help write the analysis code and the text. After using this tool, the authors reviewed and edited the content as needed and take full responsibility for the content of the publication.

## References

1. Gooley JJ, Chamberlain K, Smith KA, et al. Exposure to room light before bedtime suppresses melatonin onset and shortens melatonin duration in humans. J Clin Endocrinol Metab. 2011;96(3):E463–E472. doi:10.1210/jc.2010-2098

2. Chang AM, Aeschbach D, Duffy JF, Czeisler CA. Evening use of light-emitting eReaders negatively affects sleep, circadian timing, and next-morning alertness. Proc Natl Acad Sci U S A. 2015;112(4):1232–1237. doi:10.1073/pnas.1418490112

3. Phillips AJK, Vidafar P, Burns AC, et al. High sensitivity and interindividual variability in the response of the human circadian system to evening light. Proc Natl Acad Sci U S A. 2019;116(24):12019–12024. doi:10.1073/pnas.1901824116

4. Lucas RJ, Peirson SN, Berson DM, et al. Measuring and using light in the melanopsin age. Trends Neurosci. 2014;37(1):1–9. doi:10.1016/j.tins.2013.10.004

5. CIE. CIE S 026/E:2018 CIE system for metrology of optical radiation for ipRGC-influenced responses to light. Vienna: CIE; 2018. doi:10.25039/S026.2018

6. Brown TM, Brainard GC, Cajochen C, et al. Recommendations for daytime, evening, and nighttime indoor light exposure to best support physiology, sleep, and wakefulness in healthy adults. PLoS Biol. 2022;20(3):e3001571. doi:10.1371/journal.pbio.3001571

7. Ohayon MM, Milesi C. Artificial outdoor nighttime lights associate with altered sleep behavior in the American general population. Sleep. 2016;39(6):1311–1320. doi:10.5665/sleep.5860

8. Xiao Q, Gee G, Jones RR, Jia P, James P, Hale L. Cross-sectional association between outdoor artificial light at night and sleep duration in middle-to-older aged adults: The NIH-AARP Diet and Health Study. Environ Res. 2020;180:108823. doi:10.1016/j.envres.2019.108823

9. Paksarian D, Rudolph KE, Stapp EK, et al. Association of outdoor artificial light at night with mental disorders and sleep patterns among US adolescents. JAMA Psychiatry. 2020;77(12):1266–1275. doi:10.1001/jamapsychiatry.2020.1935

10. Obayashi K, Saeki K, Iwamoto J, et al. Exposure to light at night, nocturnal urinary melatonin excretion, and obesity/dyslipidemia in the elderly: a cross-sectional analysis of the HEIJO-KYO study. J Clin Endocrinol Metab. 2013;98(1):337–344. doi:10.1210/jc.2012-2874

11. Obayashi K, Yamagami Y, Kurumatani N, Saeki K. Pre-awake light exposure and sleep disturbances: findings from the HEIJO-KYO cohort. Sleep Med. 2019;54:121–125. doi:10.1016/j.sleep.2018.10.027

12. Kim M, Vu TH, Maas MB, et al. Light at night in older age is associated with obesity, diabetes, and hypertension. Sleep. 2023;46(3):zsac130. doi:10.1093/sleep/zsac130

13. Windred DP, Burns AC, Rutter MK, et al. Personal light exposure patterns and incidence of type 2 diabetes: analysis of 13 million hours of light sensor data and 670,000 person-years of prospective observation. Lancet Reg Health Eur. 2024;42:100943. doi:10.1016/j.lanepe.2024.100943

14. Mason IC, Grimaldi D, Reid KJ, et al. Light exposure during sleep impairs cardiometabolic function. Proc Natl Acad Sci U S A. 2022;119(12):e2113290119. doi:10.1073/pnas.2113290119

15. Cain SW, McGlashan EM, Vidafar P, et al. Evening home lighting adversely impacts the circadian system and sleep. Sci Rep. 2020;10(1):19110. doi:10.1038/s41598-020-75622-4

16. Akgun SG, Gemici B, Roddis C, et al. Light exposure and sleep architecture in real-world settings. npj Biol Timing Sleep. 2026;3(1):30. doi:10.1038/s44323-026-00087-z

17. Didikoglu A, Mohammadian N, Johnson S, et al. Associations between light exposure and sleep timing and sleepiness while awake in a sample of UK adults in everyday life. Proc Natl Acad Sci U S A. 2023;120(42):e2301608120. doi:10.1073/pnas.2301608120

18. Reynolds CL, Tan A, Elliott JE, et al. Remote spectral light sensing in the home environment: further development of the TWLITE study concept. Sensors. 2023;23(8):4134. doi:10.3390/s23084134

19. Elliott JE, Tinsley CE, Reynolds C, et al. Tunable white light for elders (TWLITE): a protocol demonstrating feasibility and acceptability for deployment, remote data collection, and analysis of a home-based lighting intervention in older adults. Sensors (Basel). 2022;22(14):5372. doi:10.3390/s22145372

20. Montanari A, Wang LM, Birenboim A, Chaix B. The impact of sunlight and artificial light at night on sleep stages: evidence from a 7-day sensor-based observational study. JMIR Mhealth Uhealth. 2026;14:e75898. doi:10.2196/75898

21. Ishihara A, Brychta RJ, LaMunion SR, et al. Performance of wearable light sensors for measuring photopic and melanopic illuminance under laboratory and free-living conditions. Sleep. 2026;49(2):zsaf358. doi:10.1093/sleep/zsaf358

22. Reutrakul S, Van Cauter E. Sleep influences on obesity, insulin resistance, and risk of type 2 diabetes. Metabolism. 2018;84:56–66. doi:10.1016/j.metabol.2018.02.010

23. Feigl B, Zele AJ, Fader SM, et al. The post-illumination pupil response of melanopsin-expressing intrinsically photosensitive retinal ganglion cells in diabetes. Acta Ophthalmol. 2012;90(3):e230–234. doi:10.1111/j.1755-3768.2011.02226.x

24. Trinder J, Kleiman J, Carrington M, et al. Autonomic activity during human sleep as a function of time and sleep stage. J Sleep Res. 2001;10(4):253–264. doi:10.1046/j.1365-2869.2001.00263.x

25. AI-READI Consortium. AI-READI: rethinking AI data collection, preparation and sharing in diabetes research and beyond. Nat Metab. 2024;6(12):2210–2212. doi:10.1038/s42255-024-01165-x

26. Owsley C, Matthies DS, McGwin G, et al; AI-READI Consortium. Cross-sectional design and protocol for Artificial Intelligence Ready and Equitable Atlas for Diabetes Insights (AI-READI). BMJ Open. 2025;15(2):e097449. doi:10.1136/bmjopen-2024-097449

27. AI-READI Consortium. Flagship dataset of type 2 diabetes from the AI-READI project. Version 3.0.0. FAIRhub; 2025. doi:10.60775/fairhub.3. https://fairhub.io/datasets/3

28. ams OSRAM. AS7341: 11-channel multi-spectral digital sensor. Datasheet DS000504, version 3-00. June 25, 2020. Accessed November 2, 2026. https://look.ams-osram.com/m/24266a3e584de4db/original/AS7341-DS000504.pdf

29. AI-READI. Environment: data processing (dataset version 3.0.0). Documentation for the AI-READI Dataset. Accessed October 25, 2026. https://docs.aireadi.org/

30. GKAguirre Lab. Data from: lightLoggerAnalysis, ASM7341_spectralSensitivity.mat. GitHub. Deposited December 17, 2025. Accessed November 2, 2026. https://github.com/gkaguirrelab/lightLoggerAnalysis/blob/c1b8c0051df6f8cc99999d715bce04dbc209df5c/data/ASM7341_spectralSensitivity.mat

31. VanderWeele TJ, Ding P. Sensitivity analysis in observational research: introducing the E-value. Ann Intern Med. 2017;167(4):268–274. doi:10.7326/M16-2607

32. Turner PL, Mainster MA. Circadian photoreception: ageing and the eye’s important role in systemic health. Br J Ophthalmol. 2008;92(11):1439–1444. doi:10.1136/bjo.2008.141747

33. Chen X, Wang R, Zee P, et al. Racial/ethnic differences in sleep disturbances: the Multi-Ethnic Study of Atherosclerosis (MESA). Sleep. 2015;38(6):877–888. doi:10.5665/sleep.4732

34. Chinoy ED, Cuellar JA, Huwa KE, et al. Performance of seven consumer sleep-tracking devices compared with polysomnography. Sleep. 2021;44(5):zsaa291. doi:10.1093/sleep/zsaa291

35. Cinelli C, Hazlett C. Making sense of sensitivity: extending omitted variable bias. J R Stat Soc Ser B Stat Methodol. 2020;82(1):39–67. doi:10.1111/rssb.12348

36. Colvonen PJ, DeYoung PN, Bosompra NOA, Owens RL. Limiting racial disparities and bias for wearable devices in health science research. Sleep. 2020;43(10):zsaa159. doi:10.1093/sleep/zsaa159

37. Brouwer A, van Raalte DH, Rutters F, et al. Sleep and HbA1c in patients with type 2 diabetes: which sleep characteristics matter most? Diabetes Care. 2020;43(1):235–243. doi:10.2337/dc19-0550

38. Rose G. Sick individuals and sick populations. Int J Epidemiol. 1985;14(1):32–38. doi:10.1093/ije/14.1.32

