## Supplement for "Sleep duration and the color of evening light at home: multispectral sensing in 1,512 adults across the type 2 diabetes spectrum"

Contents: Supplementary Tables 1 to 9; Supplementary Methods 1, with Supplementary Tables 10 to 12; Supplementary Methods 2; Supplementary Results; Supplementary Discussion; Supplementary Methods 3 (sex and race/ethnicity, amendment 4), with Supplementary Tables 13 to 15; Supplementary Figures 1 and 2; Supplement References.

Note on this revision. The main text now reports the estimates with sex and race/ethnicity as primary (amendment 4). Supplementary Tables 1 to 12, Supplementary Methods 1 and 2, the Supplementary Results and the Supplementary Discussion are as first submitted: their main model does not include sex and race/ethnicity. Supplementary Methods 3 and Supplementary Tables 13 to 15 give the analyses with them, and Supplementary Table 15 gives every number that the main text quotes, both ways.

### Supplementary Tables 1 to 9

**Supplementary Table 1. Modifiers of the WASO slope** (per 5 points of blue share). Continuous modifiers show slopes at the 25th and 75th percentiles. Glaucoma, macular degeneration and retinopathy were added on 5 October 2026, after the cataract result was known. Home counts within 10 of a total are shown as bounds or ranges, so the number of homes missing an item cannot be worked out.

| Modifier | Homes | Slope, absent or low | Slope, present or high | Difference in slope (95% CI) | p | Holm p |
| --- | --- | --- | --- | --- | --- | --- |
| Self-reported cataract (dated test) | >1,501 | +4.28 | +10.94 | +6.66 (−1.44 to 14.77) | one-sided 0.95 | dated test |
| Age, per decade | 1,512 | +4.23 | +8.18 | +2.20 (−1.20 to 5.59) | 0.20 | 1.00 |
| Age, per decade, no cataract (sensitivity) | >1,049 | +4.60 | +4.27 | −0.20 (−4.40 to 4.00) | 0.93 | not counted |
| Diabetes stage, 0 to 3 | 1,512 | +6.08 | +5.79 | −0.10 (−3.57 to 3.38) | 0.96 | 1.00 |
| HbA1c, per 1% | 1,474 | +5.36 | +6.15 | +1.00 (−1.83 to 3.82) | 0.49 | 1.00 |
| BMI, per 5 kg/m² | >1,501 | +2.00 | +6.83 | +2.80 (0.10 to 5.49) | 0.04 | 0.50 |
| Oxygen desaturation, per SD | 1,178 | +5.10 | +6.53 | +0.94 (−3.05 to 4.93) | 0.64 | 1.00 |
| Depression (CES-D-10), per SD | >1,501 | +6.78 | +5.38 | −1.20 (−5.34 to 2.95) | 0.57 | 1.00 |
| Diabetes distress (PAID-5), per SD | 1,483 | +8.23 | +4.52 | −2.93 (−6.23 to 0.38) | 0.08 | 0.91 |
| Sensor in the bedroom | 1,512 | +6.89 | +4.65 | −2.24 (−9.55 to 5.08) | 0.55 | 1.00 |
| Self-reported glaucoma (added 5 Oct) | 1,501 | +7.05 | −3.10 | −10.15 (−26.46 to 6.16) | one-sided 0.11 | 1.00 |
| Self-reported macular degeneration (added 5 Oct) | 1,493 | +5.74 | +12.22 | +6.48 (−10.00 to 22.97) | 0.44 | 1.00 |
| Self-reported diabetic retinopathy (added 5 Oct) | >1,501 | +5.10 | +23.56 | +18.46 (−5.70 to 42.61) | 0.13 | 1.00 |
| Site, joint test | 1,512 | Birmingham +6.27; San Diego +3.98; Seattle +7.74 |  |  | 0.69 | 1.00 |
| Lens proxy within cataract (exploratory) | >441 | +12.52 (lower half) | +7.42 (upper half) | −5.11 (−19.08 to 8.87) | one-sided 0.76 | not counted |

**Supplementary Table 1B. Modifiers of the total-sleep slope** (per 5 points of blue share; exploratory). Same models and units as Supplementary Table 1; the difference in slope is per unit of the modifier. Home counts within 10 of a total are shown as bounds or ranges, so the number of homes missing an item cannot be worked out.

| Modifier | Homes | Difference in slope (95% CI) | p | Holm p |
| --- | --- | --- | --- | --- |
| Self-reported cataract (1 vs 0) | >1,501 | −3.92 (−14.53 to 6.70) | 0.47 | 1.00 |
| Age, per decade | 1,512 | 0.96 (−2.76 to 4.68) | 0.61 | 1.00 |
| Age, per decade, no self-reported cataract | >1,049 | 1.35 (−3.35 to 6.04) | 0.57 | — |
| Diabetes stage (0–3) | 1,512 | 0.36 (−4.18 to 4.89) | 0.88 | 1.00 |
| HbA1c, per 1% | 1,474 | −0.91 (−4.15 to 2.32) | 0.58 | 1.00 |
| BMI, per 5 kg/m² | >1,501 | −1.54 (−4.58 to 1.50) | 0.32 | 1.00 |
| Oxygen desaturation, per SD | 1,178 | 0.36 (−5.20 to 5.92) | 0.90 | 1.00 |
| Depression (CES-D-10), per SD | >1,501 | −1.92 (−6.77 to 2.93) | 0.44 | 1.00 |
| Diabetes distress (PAID), per SD | 1,483 | 1.50 (−2.68 to 5.68) | 0.48 | 1.00 |
| Sensor in the bedroom (1 vs 0) | 1,512 | −2.07 (−11.69 to 7.54) | 0.67 | 1.00 |
| Self-reported glaucoma (1 vs 0) | 1,501 | −16.11 (−34.15 to 1.92) | 0.08 | 1.00 |
| Self-reported macular degeneration (1 vs 0) | 1,493 | −15.65 (−39.20 to 7.91) | 0.19 | 1.00 |
| Self-reported diabetic retinopathy (1 vs 0) | >1,501 | −8.96 (−34.28 to 16.35) | 0.49 | 1.00 |
| Site (joint test) | 1,512 | — | 0.68 | 1.00 |

**Supplementary Table 2. Spectral shape:** median share of the visible signal by channel, in homes with at least 5 eligible evenings.

| Group | 415 nm | 445 nm | 480 nm | 515 nm | 555 nm | 590 nm | 630 nm | 680 nm | Near-infrared/visible |
| --- | --- | --- | --- | --- | --- | --- | --- | --- | --- |
| Other homes | 1.7% | 3.2% | 4.4% | 8.0% | 15.1% | 21.7% | 27.5% | 16.4% | 0.05 |
| Near-infrared-rich homes | 4.9% | 5.7% | 6.4% | 8.7% | 10.7% | 15.7% | 20.8% | 25.5% | 1.28 |

**Supplementary Table 3. Socioeconomic position, housing, vision and blue share:** blue share regressed on each variable with the main-model covariates. Home counts within 10 of a total are shown as bounds or ranges, so the number of homes missing an item cannot be worked out.

| Variable | Homes | Blue share difference, points (95% CI) | p |
| --- | --- | --- | --- |
| Years of education, per year | 1,729 | −0.03 (−0.09 to 0.02) | 0.21 |
| Food insecurity, yes vs no | 1,726 | +0.67 (0.05 to 1.30) | 0.03 |
| Medicaid, yes vs no | 1,472 | +0.70 (0.07 to 1.34) | 0.03 |
| Employer insurance, yes vs no | 1,492 | −0.57 (−1.01 to −0.13) | 0.01 |
| Housing instability, yes vs no | 1,562 | +1.04 (−0.31 to 2.39) | 0.13 |
| Housing problems, yes vs no | 1,576 | +0.08 (−0.45 to 0.62) | 0.76 |
| Cost-related delays in care or prescriptions, yes vs no | 1,582 | +0.09 (−0.52 to 0.70) | 0.77 |
| Better-eye acuity, per line lost | 1,732 | +0.05 (−0.09 to 0.20) | 0.46 |
| Better-eye mesopic contrast sensitivity, per 0.1 log unit lost | >1,732 | +0.16 (0.04 to 0.28) | 0.007 |
| Better eye 20/40 or worse, yes vs no | 1,732 | +0.28 (−0.88 to 1.43) | 0.64 |

Among the 1,743 homes with sensor data, median blue share was 7.6 to 8.3 points across the four named neighborhood housing types and 9.1 in the 106 homes reporting another type.

**Supplementary Table 4. Extreme homes.** Usual sleep by fifth of blue share against the lowest fifth (median blue share by fifth 5.1%, 6.8%, 8.3%, 10.7% and 14.4%), and per-5-point slopes after trimming and with robust regression (main-model covariates). Fifths are cut on all homes (311, 300, 304, 290 and 307 homes), and the low near-infrared rows use the same cut points. However, the number of low near-infrared homes in each fifth is not shown: combined with the all-homes counts and the Table 2 total, those numbers would reveal a group of fewer than 11 homes. We no longer report the trend test across fifths because the fifths' medians are unequally spaced and the association is concentrated in the bluest fifth. E-values for the fifth 5 contrast: 1.72 for sleep and 1.68 for WASO (1.28 and 1.18 for the CI limits), and 2.02 for sleep in low near-infrared homes (1.55).

| Outcome and sample | Fifth 2 vs 1 | Fifth 3 vs 1 | Fifth 4 vs 1 | Fifth 5 vs 1 |
| --- | --- | --- | --- | --- |
| Usual total sleep, min, all homes | +8.2 (−3.4 to 19.9) | −1.8 (−13.7 to 10.0) | +1.3 (−10.6 to 13.1) | −15.8 (−27.8 to −3.9) |
| Usual WASO, min, all homes | −6.7 (−14.7 to 1.2) | +5.1 (−3.3 to 13.5) | −0.8 (−8.7 to 7.1) | +10.6 (1.4 to 19.8) |
| Usual total sleep, min, low near-infrared homes | +7.4 (−4.5 to 19.4) | −2.2 (−14.6 to 10.3) | −1.0 (−14.3 to 12.2) | −24.1 (−37.2 to −11.0) |
| Usual WASO, min, low near-infrared homes | −6.9 (−15.0 to 1.2) | +3.4 (−5.3 to 12.1) | −1.4 (−10.2 to 7.5) | +13.6 (2.8 to 24.4) |

| Model | Homes | Total sleep, min | WASO, min | Efficiency, points |
| --- | --- | --- | --- | --- |
| All homes | 1,512 | −7.4 (−12.1 to −2.8) | +6.0 (2.4 to 9.5) | −1.4 (−2.1 to −0.7) |
| Trimmed to the middle 95% (3.7–18.1%) | 1,433 | −9.4 (−15.4 to −3.3) | +5.2 (0.6 to 9.8) | −1.4 (−2.3 to −0.4) |
| Robust (Huber) regression | 1,512 | −7.6 (−12.2 to −3.0) | +4.4 (1.1 to 7.6) | −1.2 (−1.9 to −0.5) |

**Supplementary Table 5. Red versus blue** in the 1,293 low near-infrared homes, per 5 points of each share of the visible signal (main-model covariates). Blue and red shares correlated at r = −0.67. Shares come from each home’s channel medians rather than from per-sample shares, so blue share alone gives −9.5 minutes of sleep, compared with −9.7 in Table 2.

| Model | Total sleep, min | WASO, min | Efficiency, points |
| --- | --- | --- | --- |
| Blue share alone | −9.5 (−14.7 to −4.2) | +7.1 (3.0 to 11.1) | −1.6 (−2.4 to −0.8) |
| Red share alone | +3.1 (0.5 to 5.7) | −3.1 (−5.1 to −1.1) | +0.6 (0.3 to 1.0) |
| Both in one model: blue share | −9.7 (−16.4 to −3.0) | +5.4 (0.2 to 10.7) | −1.3 (−2.3 to −0.3) |
| Both in one model: red share | −0.1 (−3.5 to 3.2) | −1.2 (−3.8 to 1.3) | +0.2 (−0.3 to 0.7) |

| WASO slope, min (1,284 low near-infrared homes with the cataract item) | No cataract | Cataract | Difference |
| --- | --- | --- | --- |
| Blue share | +4.7 (0.1 to 9.2) | +14.0 (5.7 to 22.4) | +9.3 (−0.02 to 18.7); p = 0.05 |
| Red share | −2.3 (−4.7 to 0.0) | −4.7 (−8.5 to −1.0) | −2.4 (−6.8 to 1.9); p = 0.28 |

**Supplementary Table 6. Analysis history.** Every analysis version, in order. Except the amendment 3 estimates, every estimate of the first submission came from one run of the final specification (version e9, 9 October 2026, which reproduced version e8 and extended it), and estimates added in revision (the bluest-fifth CIs, the low near-infrared fifth contrasts, the specificity table and the lag estimates) were newly reported from that run, not newly run. The steps-only results come from version e10 (run 8 November 2026), which reproduced every version e9 number; the amendment 3 estimates come from its run on 2 November 2026 (script r3c) and, for the estimators of nightly values, its rerun on 3 November (script r3d). The values without nights of more than 16 hours of total sleep (Table 4A and Supplementary Results), including the total-sleep mixed model of nightly values, come from a rerun on 8 November 2026 under a rule dated before it. Numbers from earlier versions are not reported, except the headline estimates before the reprocessing of 5 October 2026 (first used in version e4): per 5 points of blue share, −7.5 minutes of total sleep (−12.1 to −2.9) and +5.7 minutes of WASO (2.2 to 9.2), against −7.4 (−12.1 to −2.8) and +6.0 (2.4 to 9.5) after it. In the resubmission, every estimate with sex and race/ethnicity, which the main text reports as primary, comes from the run of 4 December 2026 on the secure system of Oregon Health & Science University (OHSU), described in Supplementary Methods 3 (amendment 4).

| Version, date | What was run or changed | Window, outcome, subgroup or adjustment affected | Results known when specified? |
| --- | --- | --- | --- |
| Initial screen, 26 September 2026 | Between-home screen of blue share, red share and the red-to-blue ratio against usual sleep onset, midpoint, duration and lights-off time (12 tests, Bonferroni); the same combinations night to night within person | Civil dusk to midnight; usual sleep; all homes | No |
| 1 Oct 2026 | Garmin total sleep corrected (overlapping stage records had been summed); screen rerun | Total sleep in every analysis | First screen run known (no test had passed) |
| Screen follow-ups, 1 October 2026 | Within- versus between-home decomposition; onset, wake-up, WASO and efficiency; site, BMI and HbA1c, low near-infrared and brightness-third checks | WASO and efficiency added; low near-infrared subgroup | Headline known |
| 1 Oct 2026 | Modifier hypotheses written and dated; cataract the key test | Modifiers of the WASO slope | Headline known; modifiers not run |
| Version a, 1 Oct 2026 | First scripts for this analysis (robustness checks and the modifier analysis), with the modifier hypotheses written into the script; replaced the same evening by version b before it was run | — | Headline known; modifiers not run |
| Version b, 1 Oct 2026, run 21:28 | Version a plus a check of the clinical tables for lens-status items and an exploratory lens proxy. First run: headline reproduced; brightness-fluctuation index for screen light; overnight room temperature; within- versus between-home model; reliability of blue share by brightness third; heart-rate and stress markers over the whole sleep period and over asleep minutes; mediation; E-values; the modifiers. The lens proxy and the depression and distress modifiers did not run (their variables were not found) | Modifiers of the WASO slope; cardiac markers over asleep minutes | Headline known; modifier hypotheses dated before the run |
| Version c, 1 Oct 2026, run 22:13 | Adjustment for household and health factors, with E-values after adjustment and daily steps as a negative-control outcome; the lens proxy and the depression and diabetes-distress modifiers repaired; within-person heart-rate models on nights meeting the heart-rate coverage rule; duration (lit minutes) dose | Adjustment blocks; within-person cardiac models on nights meeting the coverage rule, with all nights as a sensitivity analysis | Headline known |
| Version d, run 2 Oct 2026, 07:28 | Socioeconomic items added to the adjustment; spectrum and heart-rate models before and after adjustment in the same people | Adjustment blocks | Headline known |
| 2 Oct 2026 | Red-versus-blue hypotheses dated | Joint model, low near-infrared homes primary | Not run |
| Versions e to e3, 2 Oct 2026; e3 run 20:46 | Vision block, housing items, multiple imputation, between-person, spectrum and mediation cardiac models moved to nights meeting the coverage rule, rare-event checks, red versus blue, Table 1. Versions e, e1 and e2 were replaced the same day without producing results; e3 was the first run | Adjustment, imputation, cardiac nights | Headline known; spectrum–heart-rate results on all nights seen |
| Version e4, 5 Oct 2026, run 20:18 | Weekend term split into within- and between-home parts (bug fix); device clustering and device fixed effects; twilight windows; all numbers recomputed after the sensor and sleep processing code was revised following an independent code review | Within-home model; evening windows | Headline known |
| Version e5, 5 Oct 2026, run 21:38 | Nine-channel validity rule (no number changed); glaucoma, macular degeneration and retinopathy modifiers | Sample definition; modifiers | Cataract result known |
| Version e6, dated 7 Oct 2026, run 8 Oct 2026, 06:50 | Sleep Regularity Index added; run on the derived files from before the 5 October reprocessing, so its numbers were not used | Exploratory outcome | Blue-share–regularity association already seen |
| Version e7 | Replaced by version e8 the same day without producing results | — | — |
| Version e8, 8 Oct 2026, run 20:31 on the files from before the reprocessing and again at 20:48 on the reprocessed files | Regularity merge fixed; acute, dose, bedroom and frequency cardiac tests (dated before running); the numbers then cited in the draft were reproduced | Cardiac outcomes | Habitual cardiac result known |
| 8 Oct 2026 | Analysis plan frozen | — | — |
| Version e9, 9 Oct 2026, run 00:27 and again at 00:48 (the paper's numbers are from the second run) | Steps-only check (the prespecified window failed its validity check); sex adjustment (controlled-tier data not available); multiple-testing table; figures; amendment 1 (lag test, sleep timing, within-sensor dose, beyond the heart, specificity) | Exploratory outcomes and checks | Motivating patterns known; analyses not run |
| Version e10 (amendment 2), dated 9 Oct 2026, run 8 Nov 2026 | Stricter steps-only window, read only if it passes a validity gate set before the run; walking minutes and bouts inside Garmin's sleep period; regularity with Garmin's window and walking as the only wake; every version e9 number reproduced | Exploratory measurement checks | Failed window's results and all version e9 results seen |
| Amendment 3, dated 2 November 2026; version 2 the same day, after a simulated pre-submission review | Pre-submission review analyses (p5_39_round3.py): WASO split into Garmin-scored awake, other-label and unrecorded time, with bounds, heart-rate presence, merge thresholds of 30 to 120 minutes, well-recorded nights and an independent re-derivation of the sleep outcomes; windows ending at each night's sleep onset (2 and 3 hours, the home's usual onset, and 30 minutes before onset), filtered in-sleep light and lights-out latency; near-infrared-clean exposures after dark-offset correction (sample-level filtering above a count floor with fifths re-cut, a leak correction with a validation rule, a 415-nm sign test); adequate-signal, intensity-weighted and screen-flagged exposures; within-home tests against the slope expected under a step; a contrast at a fixed 12.6% cut, splines and AIC; crude, imputed and weighted estimates; included against excluded homes; sex and race/ethnicity if the controlled tier arrives, and robustness values if not | Outcome definition, exposure window, near-infrared definition, adjustment | All version e9 results seen; decision rules dated before the run, and revised in version 2 after the simulated review, still before the run |
| Amendment 3, first run, 2 Nov 2026, 20:00 (script P5-2026-11-02r3c) | Every amendment 3 analysis, once, on the analysis computer, on pipeline version e9 (the plan had it follow version e10, not yet run). The plan's first check found that the outcome code ended each night at the end of the last light, deep or REM record, leaving out trailing awake records, whereas the Methods said the end of the merged episode (30.5% of nights off by more than 1 minute) | Outcome definition (Methods wording) | Decision rules fixed before the run |
| Amendment 3, Methods correction and rerun, 3 Nov 2026, 11:51 (script P5-2026-11-03r3d) | As the plan provides, the Methods were corrected rather than the outcomes rebuilt (the night ends at the end of the last light, deep or REM record), and the cardiac coverage rule was corrected to at least half of the sleep period's minutes, as the code applies it. Under the corrected wording the independent outcome script (version 1.1) passed, with under 0.1% of matched nights off, and the amendment 3 script's rerun (P5-2026-11-03r3d) agreed (0.0%), so both checks agree. Script r3d also closed small counts that the first output printed or let be recovered by subtraction, checked the fit of the mixed model of nightly values (unreliable for total sleep, not reported) and added two cross-checks on the same nights, generalized estimating equations and home-clustered least squares, which are reported instead; no earlier estimate changed. Decisions 0.2a and 0.2b kept the run's defaults | Methods wording (final awakening, cardiac coverage); disclosure | All amendment 3 results seen; two estimators added as cross-checks; no decision rule changed |
| Reproduction on a second computer, 3 Nov 2026, 16:30 (scripts P5-2026-11-03r3d and outcome script version 1.2; pipeline e10) | Every amendment 3 analysis and the independent outcome script, rerun by the first author from his own copy of the AI-READI release and his own derived tables. Every decision-rule verdict was the same. Of 593 estimates with CIs, 222 were identical; the median difference was 0.01 and the largest 1.65 minutes (0.3 standard errors), and no CI crossed 0 and no p value crossed 0.05 in one run only. The outcome script matched the same 18,988 nights, the corrected rule passed (under 0.1% of nights off), and the cardiac coverage rule as the code applies it agreed on more than 99.9% of matched nights. The total-sleep mixed model gave the same implausible within-home variance, although its default optimizer converged on that computer | None (reproduction; the paper keeps the analysis computer's numbers) | All amendment 3 results seen |
| Long-night sensitivity analysis: rule dated 8 Nov 2026 and run the same day (P5-2026-11-08ln1: pipeline e10 and script r3d with a switch that leaves the nights out) | Every analysis, including amendment 3, rerun without the 22 nights of more than 16 hours of Garmin total sleep, with a description of where those nights came from (raised in a pre-submission review) | All analyses; Table 4A's all-nights row and the nightly-value estimators shown both ways; the total-sleep mixed model reported from this run; no other estimate replaced | All version e10 and amendment 3 results known; the rule and how it would be read were fixed before the run |
| 9 November 2026 | Checks before submission (p5_42): sleep period as an outcome; total-sleep modifiers; nights with a sleep period over 16 or 12 hours; body size | all homes; night-level tables | Headline known; rules dated before the run |
| Amendment 4, dated 3 December 2026 (package 2026-12-03b: pipeline e10, round 3 r3f, controlled-tier check c2) | Sex and race/ethnicity from AI-READI's controlled-access tier added to every model with person-level covariates, with the estimates with them made primary and plan G of amendment 3 read on these data. Definitions, code (with SHA-256 sums) and the estimates to report fixed before the files were linked to any light, sleep or heart-rate data | Adjustment in every model with person-level covariates, and Table 1 | All earlier results known. Controlled-tier files not yet linked to the study data |
| Mapping file, 3 December 2026 | The mapping file named the controlled-tier file by a pattern that matched no delivered file name, so the exact name was entered before the first run, as the amendment allows. No definition changed | None | No results with the controlled tier seen |
| First run on OHSU's secure system, 3 December 2026, 19:55 (run_secure_all P5-2026-11-24s3, a label from the date the runner was written) | Every step, without and with sex and race/ethnicity. Without them, every submitted estimate and the figure data were reproduced exactly. With them, 34 output rows from models with race/ethnicity printed infinite confidence limits, because a home with leverage 1 makes the HC3 error undefined | None (superseded by the rerun) | Decision rules fixed before the run |
| Robust-error correction and full rerun, 4 December 2026 (run_secure_all P5-2026-12-04s4) | Homes with leverage 1 given zero weight in the HC3 variance, which leaves every coefficient unchanged and gives the HC3 error without that home. Every step rerun. Every estimate was the same. The formerly infinite limits became finite, the p values, E-values and multiple-testing adjustments computed from them changed with them, and the rule on dim samples and screens, unfavorable when it read an infinite limit as including zero, became supportive. Every estimate with sex and race/ethnicity in the paper comes from this run | Confidence limits and p values of models with race/ethnicity | All results of the first run seen. The correction changes no estimate |
| Review checks, 4 December 2026, 16:48 (p5_44_review_checks P5-2026-12-05x1) | Race/ethnicity × blue share interaction tests, near-infrared-rich homes by race/ethnicity and site, group slopes in low near-infrared homes, beta-blockers (fewer than 11 participants with medications listed, so not analyzed) and robustness-value benchmarks. The script first reproduced the published estimates exactly | None (new exploratory analyses, Supplementary Table 13D to F) | All earlier results known, including plan G's group slopes |

**Supplementary Table 7. Device and twilight checks**, per 5 points of blue share (main-model covariates). The device fixed-effects model drops site, because device and site are confounded. The 1,743 homes with sensor data were measured by 189 devices.

| Model | Homes | Total sleep, min | WASO, min | Efficiency, points |
| --- | --- | --- | --- | --- |
| Main model, HC3 errors | 1,512 | −7.4 (−12.1 to −2.8) | +6.0 (2.4 to 9.5) | −1.4 (−2.1 to −0.7) |
| Errors clustered on device | 1,512 | −7.4 (−11.9 to −3.0) | +6.0 (2.9 to 9.1) | −1.4 (−2.0 to −0.8) |
| Device fixed effects (homes compared within a device) | 1,512 | −8.0 (−13.4 to −2.7) | +6.1 (2.0 to 10.2) | −1.4 (−2.2 to −0.6) |
| Low near-infrared homes, device fixed effects | 1,293 | −10.8 (−16.9 to −4.8) | +7.5 (3.0 to 12.1) | −1.8 (−2.7 to −0.9) |
| Blue share after nautical dusk | 1,500 | −7.5 (−12.1 to −2.9) | +4.9 (1.5 to 8.3) | −1.2 (−1.9 to −0.5) |
| Full window, same 1,500 homes | 1,500 | −7.6 (−12.2 to −2.9) | +5.8 (2.3 to 9.3) | −1.4 (−2.1 to −0.7) |
| Blue share 21:00 to midnight | 1,401 | −7.2 (−11.6 to −2.8) | +3.4 (−0.5 to 7.2) | −0.9 (−1.7 to −0.1) |
| Full window, same 1,401 homes | 1,401 | −7.0 (−11.8 to −2.2) | +5.3 (1.7 to 8.8) | −1.2 (−1.9 to −0.5) |

**Supplementary Table 8. Multiple testing.** Each family of tests as fixed in the analysis plan, its method and the tests that pass it. The plan was frozen after the main results were known, so the corrections describe the strength of the evidence rather than control error. Every test's raw, Holm, Bonferroni and Benjamini–Hochberg adjusted p values are in the analysis output released with the code. With sex and race/ethnicity, the initial screen's Bonferroni-adjusted p values for total sleep were 0.056 (blue share) and 0.069 (red-to-blue ratio), against 0.020 and 0.028 without them, so the screen no longer passes its Bonferroni threshold (Supplementary Table 15).

| Family | Tests | Method | Passing |
| --- | --- | --- | --- |
| Initial screen | 12 | Bonferroni for 12 tests. No test passed in the first run, before total sleep was corrected; the two below passed in the rerun and in the final estimates | Blue share and red-to-blue ratio with total sleep (adjusted p = 0.02 and 0.03) |
| Dated modifier: cataract | 1 | One-sided, uncorrected | No (one-sided p = 0.95) |
| Secondary modifiers | 12 | Holm | None (smallest adjusted p = 0.50, BMI) |
| Tests of a light effect, with the amendment 1 lag tests | 23 | Not pooled; Holm shown | Within- minus between-home difference for total sleep (Holm p = 0.009) |
| WASO and cardiac markers, within person | 4 | Holm | All four (p < 0.001) |
| Spectrum and cardiac markers: habitual, acute, dose, room, frequency | 8, 4, 8, 8, 8 | Holm within each | None (smallest adjusted p = 0.35) |
| Frequency of blue evenings and sleep (exploratory) | 4 | Holm | Evenings per week above the top-fifth cut, with total sleep and WASO (adjusted p = 0.002 and 0.01) |
| Large nightly changes and cardiac markers | 8 | Holm | None (smallest adjusted p = 0.30) |
| Beyond the heart (amendment 1) | 6 | Holm | Awake bouts per night (adjusted p = 0.03) |
| Sleep timing (amendment 1) | 3 | Holm | None |
| Specificity comparisons (amendment 1) | 12 | Benjamini–Hochberg | None (adjusted p = 0.99) |

**Supplementary Table 9. Analyses added after the analysis plan was frozen (amendment 1, 9 October 2026; exploratory).** Estimates are per 5 points of blue share unless otherwise noted. Within-person models use person fixed effects, with brightness, lit minutes and the weekend handled the same way.

| Analysis | Total sleep, min | WASO, min | Other outcomes |
| --- | --- | --- | --- |
| Between homes (reference, night-level model) | −8.1 (−12.9 to −3.3) | +5.2 (1.6 to 8.8) | Midpoint +1.8 min (−3.0 to 6.5) |
| Mean of the previous 3 evenings, within person | +1.9 (−5.7 to 9.5) | −0.5 (−5.9 to 4.8) | Midpoint −3.3 min (−8.8 to 2.3) |
| Mean of the previous 5 evenings, within person | −4.3 (−15.7 to 7.0) | +9.6 (1.2 to 17.9) |  |
| Four bluer evenings in a row (lags 0 to 3 summed) | −4.5 (−16.0 to 6.9) | +5.5 (−2.2 to 13.1) |  |
| Tomorrow evening (falsification) | −0.8 (−5.7 to 4.0) | +1.9 (−1.0 to 4.9) |  |
| Usual timing, across homes |  |  | Onset +1.9 min (−3.9 to 7.6); wake-up +0.1 (−5.2 to 5.4); midpoint +1.4 (−3.6 to 6.4) |
| Change in slope per 10-fold brighter, brightness centered within sensor | −4.5 (−12.4 to 3.5) | −0.3 (−5.9 to 5.2) |  |
| Sleep physiology |  |  | Breathing +0.03 breaths/min (−0.09 to 0.16); deep share −0.04 points (−0.74 to 0.66); REM share −0.70 points (−1.41 to 0.02); REM latency +2.1 min (−3.3 to 7.5); awake bouts +0.16 (0.05 to 0.28), +0.01 with usual WASO added |
| Specificity, per SD of each exposure | Blue share −6.0; near-infrared ratio +0.2; brightness +3.0; lit minutes −0.5 | Blue share +4.8; near-infrared ratio +0.1; brightness −0.6; lit minutes +0.5 | Estimates with CIs in Supplementary Table 11; Benjamini–Hochberg adjusted p = 0.99 for all 12 (largest raw p 0.99) |

**Supplementary Methods 1. What blue share measures: a simulation from the manufacturer's response curves.**

Because the sensor's counts are uncalibrated, we interpreted blue share by simulating the counts the sensor would record under standard light spectra. As the simulation uses no participant data, its only link to the cohort is a comparison with group-level channel profiles (Supplementary Table 2; Supplementary Figure 1).

*Sensor model.* The model has two parts: each channel’s spectral response and the gain that scales it. Each channel's spectral response came from the manufacturer's filter templates (300 to 1,100 nm in 1-nm steps), which correspond to Figures 18 and 19 of the datasheet [28] and are distributed in a public research repository [30]. We then set each channel’s gain so that a 2700 K white LED at 107.67 µW/cm² reproduced the datasheet’s counts in all ten channels (415 to 680 nm: 55, 110, 210, 390, 590, 840, 1,350 and 1,070; clear 1,750; near-infrared 112).

The datasheet does not name that LED, so three candidates were carried through every result: CIE LED-B1 [39], a YAG-type LED and a cyan-red LED (both described below), each near 2,700 K (CIE LED-B1 is 2,733 K). Datasheet Figure 16 plots the test LED's own spectrum. LED-B1 remains the primary calibration (Supplementary Methods 2), with Figure 16's spectrum as a sensitivity analysis: read as spectral power, the test LED is 2,557 K (2,829 K if the figure plots photons, which it does not state), and under it the 17 reference sources (CIE LEDs and fluorescent lamps, and blackbody light) read 1.2 to 3.6 points bluer than under LED-B1. Because a physical sensor has one calibration, we read every light source through each of the three sets of gains and gave results as ranges.

As a check, the model predicted the datasheet's two single-LED tests: the 415-nm channel under a nominal 420-nm LED and of the near-infrared channel under a nominal 940-nm LED. Datasheet Figure 16 also plots these LEDs’ own spectra, with peaks at 426 and 946 nm. With those spectra, the predicted near-infrared-to-415-nm ratio was 5.4 to 6.1 under the four calibrations (the three candidates and Figure 16's), against 3.62 to 3.73 reported. The prediction agrees only if the LEDs are treated as single wavelengths (3.5 to 4.0), so the check cannot choose a calibration. The predicted counts were also 4.3 to 4.8 times those reported in the 415-nm channel and 6.4 to 7.9 times in the near-infrared channel (LED-B1 and Figure 16 calibrations), so no single scale factor explains both. Taken together, the templates and the datasheet's test results thus disagree by tens of percent, possibly from a filter edge shifted by a few nanometers. We therefore treated the templates as nominal and derived no absolute counts or illuminance from these gains.

*Light sources.* We modeled white LEDs as a blue pump plus two phosphor bands, solving the weights to put the white point on the blackbody locus. The main range comprises six types: YAG-type LEDs (a yellow-green garnet phosphor plus a broad red one, typical of lamps with a color rendering index near 80) with the blue pump at 440, 450 and 460 nm; two green-red types with color rendering indexes of 87 to 93; and mixtures of the CIE LED-B1 to B5 spectra [39].

A cyan-red type (cyan-green and deep-red phosphors) is reported separately as a high-melanopic example: it carries the most melanopic content per lux of the types tried but has a color rendering index of only 76 to 90. It is not an upper bound, because CIE's violet-pumped LED-V2 (4,072 K) and RGB LED-RGB1 (2,840 K) carry more melanopic content per lux at their blue shares (Supplementary Table 10).

Incandescent and halogen light was modeled as blackbody radiation at 2,400 to 3,200 K, fluorescent light by CIE illuminants FL2, FL7 and FL10 to FL12, and screens by display whites with narrow (quantum-dot-type) or broader (OLED-type) primaries and by the 6,500 K backlight of a white-LED-backlit LCD. Correlated color temperature followed Ohno's method [40], and melanopic content the CIE S 026 action spectrum, as the melanopic daylight efficacy ratio (D65 = 1) [5]. Differences between units were simulated in three ways: each filter's curve shifted at random within the datasheet's ±10 nm center tolerance (treated as 3 SD and, as a worst case, as a uniform range); each channel's sensitivity varied (SD 10%); and all curves shifted 1% to 3% toward shorter wavelengths, as for light arriving obliquely. The scripts (as7341_model.py, p5_blue_share_mapping.py) are released with the code. An independent re-implementation from the same sources reproduced every number and prompted the ranges and cautions reported here.

*White LEDs.* Blue share rose with color temperature, but the lamp type and the calibration each moved it by a few points (Supplementary Table 10; Supplementary Figure 2). Across the main range, white LED light read 4.3% to 5.4% at 2,200 K, 5.9% to 7.8% at 2,700 K, 7.0% to 9.4% at 3,000 K, 10.4% to 14.4% at 4,000 K and 16.9% to 23.7% at 6,500 K. The fifths' medians, 5.1%, 6.8%, 8.3%, 10.7% and 14.4%, therefore correspond to about 2,130–2,450, 2,500–2,960, 2,790–3,380, 3,250–4,080 and 3,990–5,380 K.

Melanopic content per lux is the more relevant translation, though not a more precise one: the melanopic daylight efficacy ratio ran from 0.29–0.42 in the lowest fifth to 0.64–0.80 in the highest (0.42–0.47 and 0.84–0.89 for the cyan-red type), a 1.9- to 2.3-fold difference. A 5-point step up from the cohort median (8.2% to 13.2%) corresponds to about 2,770–3,350 K against 3,750–4,940 K, with 32% to 46% more melanopic radiance per photopic lux of the light at the sensor. The same step centered on the median (5.7% to 10.7%) gives 48% to 66% more.

These ranges apply to blue-pumped phosphor LEDs. The other CIE white LEDs lie inside or above that band (Supplementary Table 10), so across all LED types the range is wider. The translation gives the color temperature of the light at the sensor, after reflection from the room, rather than that of the lamps, and does not apply to near-infrared-rich homes.

As a check, we also fitted each fifth's whole 8-channel median profile with YAG-type LEDs, rather than relying on its blue share alone. This gave color temperatures 130 to 560 K higher in the three warmest fifths (errors of 1.6 to 2.6 points of share per channel there, and 1.1 to 1.5 in the two bluest fifths; under the cyan-red calibration no fifth was fitted well). Home light carried more 590-nm and less 680-nm signal than any modeled LED, so either home lamps differ from those modeled or the installed sensors do not share the datasheet's channel balance. This is a limitation of the mapping, not a validation. Differences between units moved blue share by an SD of about 0.2 to 0.6 points at 2,700 K and 0.5 to 0.9 points at 4,000 K, and oblique light lowered it by 0.1 to 0.5 points, all small beside the between-home SD of 4.1 points. Within a home, the device is fixed.

*Incandescent light and the near-infrared-rich homes.* Between 9% and 35% of each visible channel's template response lies beyond 720 nm (35%, 29% and 22% at 415, 445 and 480 nm). Under 2,700 K incandescent light, that response would supply 74% of the 445-nm and 60% of the 480-nm channel's counts. Taken as given, it makes incandescent and halogen light at 2,400 to 3,200 K read a blue share of 11.0% to 13.4% across the three calibrations, like a cool-white LED, against 4.5% to 8.1% from its visible light alone, with a near-infrared ratio of about 0.8 to 1.6 and roughly two to three times (1.7 to 2.9) the summed counts per lux of a 2,700 K LED. Were the response half as large, 2,700 K light would read 8.8%; were it absent, 5.5% (LED-B1 calibration).

The homes' own profiles support this response: the near-infrared-rich homes' 415-nm share (4.9%) is above what any simulated mixture of thermal light at 2,000 to 3,000 K with white LED or fluorescent light reaches at their near-infrared ratio without that response (at most 3.5% to 4.0%, and only with 2,000 K thermal light and violet-pumped LEDs; phosphor LEDs read 1.1% to 1.8% and thermal light, visible part only, 1.5% to 2.1%). However, the response’s size has not been verified on the study's devices, and the near-infrared ratio rests on a gain anchored on the weakest part of that channel's curve (its response to visible light). Both are therefore approximate.

We also fitted the near-infrared-rich homes’ median channel profile as a mix of incandescent light (2,400 to 3,000 K) and YAG-type LED light. The fit was best with the response as given (error 1.28 points of share per channel, with about half of the visible counts and a quarter of the light from incandescent sources) and worse without it (1.97). That best fit, however, predicts a near-infrared ratio of 0.84 against the observed 1.28. When the fit must also match the ratio, the response as given does no better than half of it or none (errors 2.41, 2.11 and 2.25). The homes are therefore consistent with incandescent light read through the filters' out-of-band response but do not confirm its size. A per-channel correction (subtracting 0.02 to 0.04 counts per near-infrared count above the LED level) follows from the curves, but such a correction is only as good as the curves themselves; a bench test with a halogen lamp, with and without a near-infrared-cut filter, should come first.

*Screens.* Some screen light could be flagged by a trough at 590 nm. Displays with narrow primaries leave such a trough, with 4% to 6% of the visible signal at 590 nm, against at least 12% for white LEDs and 10% for incandescent light under every calibration. In contrast, OLED-type primaries leave no clear trough (13% to 20%), and a white-LED-backlit LCD reads like a cool-white LED (blue share 19% to 20%). The 590-nm share itself also depends strongly on the calibration (white LEDs 12% to 19% under two of the calibrations, up to 31% under the third). Therefore, only the narrow-primary trough is distinctive.

*Limits.* Medians of shares are not the shares of a median spectrum, household light is a mixture, the templates are nominal rather than this study's devices, the calibration LED's spectrum is plotted without stated units, and the enclosure, diffuser and gain settings are not documented. In dim light, an equal dark offset in every channel pushes each channel's share toward 12.5%, and blue share, two of the eight channels, toward 25%. With 10 to 20 counts in the 445-nm channel (the middle brightness third), an offset of 2 to 5 counts would raise blue share by about 0.3 to 1.6 points. The effect would be larger in the dimmest third, where the blue signal sits a few quantization steps above zero. Blue share also does not rank melanopic content across source families: at the same blue share, violet-pumped and RGB LEDs carry more melanopic content per lux than blue-pumped phosphor LEDs, and incandescent light read through the out-of-band response carries less (Supplementary Table 10). The mapping is therefore approximate. It should be replaced by a bench characterization of a few devices against a spectroradiometer, including tests under a halogen lamp with and without a near-infrared-cut filter.

**Supplementary Table 10. Simulated sensor readings by light source.** AS7341 filter templates calibrated to the datasheet's 2700 K LED, read through three candidate calibrations (CIE LED-B1, YAG-type and cyan-red LEDs; Supplementary Methods 1). White LED rows give the range across the main-range lamp types (six; five at 2,200 and 2,700 K, below the CIE LED-B range) and the three calibrations. There are six main-range types, or five at 2,200 and 2,700 K, which lie below the CIE LED-B range. Brackets give the cyan-red type’s melanopic ratio as a high-melanopic example. Other rows give the range across the three calibrations. Blue share in parentheses is from visible light (below 720 nm) alone. The melanopic daylight efficacy ratio is scaled so that D65 = 1; it depends only on the spectrum, not the calibration. The near-infrared ratio is approximate.

| Source | Color temperature, K | Blue share, % | Melanopic daylight efficacy ratio | Near-infrared ratio | 590-nm share, % |
| --- | --- | --- | --- | --- | --- |
| White LED, main range | 2,200 | 4.3 to 5.4 | 0.28 to 0.39 [0.44] | 0.02 to 0.03 | 12 to 31 |
| White LED, main range | 2,700 | 5.9 to 7.8 | 0.37 to 0.49 [0.54] | 0.02 to 0.03 | 12 to 30 |
| White LED, main range | 3,000 | 7.0 to 9.4 | 0.41 to 0.54 [0.59] | 0.02 | 12 to 29 |
| White LED, main range | 4,000 | 10.4 to 14.4 | 0.54 to 0.68 [0.73] | 0.02 | 12 to 28 |
| White LED, main range | 6,500 | 16.9 to 23.7 | 0.72 to 0.91 [0.96] | 0.01 to 0.02 | 12 to 25 |
| Incandescent or halogen | 2,400 | 11.6 to 13.4 (4.5 to 5.3) | 0.39 | 1.49 to 1.57 | 10 to 19 |
| Incandescent or halogen | 2,700 | 11.0 to 12.6 (5.5 to 6.3) | 0.46 | 1.17 to 1.23 | 10 to 19 |
| Incandescent or halogen | 3,000 | 11.0 to 12.4 (6.5 to 7.4) | 0.53 | 0.94 to 1.00 | 10 to 20 |
| Fluorescent, CIE FL12 | 3,003 | 8.6 to 10.2 | 0.40 | 0.02 | 20 to 30 |
| Fluorescent, CIE FL11 | 4,001 | 13.2 to 15.5 | 0.56 | 0.01 to 0.02 | 17 to 26 |
| Fluorescent, CIE FL7 | 6,490 | 17.8 to 19.2 | 0.92 | 0.02 | 12 to 21 |
| Display white, narrow primaries | 6,500 | 13.8 to 17.0 | 0.89 | 0.02 | 4 to 6 |
| Display white, OLED-type primaries | 6,500 | 21.0 to 23.6 | 0.99 | 0.01 to 0.02 | 13 to 20 |
| White-LED-backlit LCD (its backlight) | 6,500 | 19.1 to 20.0 | 0.80 | 0.01 to 0.02 | 17 to 25 |
| White LED, CIE LED-V1 (violet-pumped) | 2,725 | 6.3 to 7.0 | 0.50 | 0.02 to 0.03 | 12 to 22 |
| White LED, CIE LED-V2 (violet-pumped) | 4,072 | 11.3 to 12.5 | 0.75 | 0.02 | 12 to 21 |
| White LED, CIE LED-RGB1 (red, green and blue LEDs) | 2,840 | 6.6 to 7.5 | 0.58 | 0.02 to 0.03 | 10 to 18 |
| White LED, CIE LED-BH1 (blue-pumped with a red LED) | 2,852 | 6.8 to 7.4 | 0.41 | 0.02 | 18 to 27 |
| Incandescent or halogen | 3,200 | 11.1 to 12.5 (7.2 to 8.1) | 0.57 | 0.82 to 0.88 | 10 to 20 |
| Fluorescent, CIE FL2 | 4,225 | 12.6 to 15.1 | 0.57 | 0.01 to 0.02 | 22 to 32 |
| Fluorescent, CIE FL10 | 4,999 | 16.5 to 19.3 | 0.68 | 0.01 to 0.02 | 16 to 23 |

**Supplementary Table 11. Other features of the sensor signal (exploratory comparisons; amendment 1).** Each exposure was tested separately with the main-model covariates, keeping the other light terms, in the 1,512 homes. P values were adjusted with the Benjamini–Hochberg method across the 12 comparisons (adjusted p = 0.99 for all 12; raw p 0.16 to 0.99). Because the near-infrared ratio marks lamp type rather than dose, these comparisons say little about specificity.

| Exposure | Total sleep, min | WASO, min | Efficiency, points |
| --- | --- | --- | --- |
| Blue share, per 5 points (reference) | −7.4 (−12.1 to −2.8) | +6.0 (2.4 to 9.5) | −1.4 (−2.1 to −0.7) |
| Red-to-blue ratio, per doubling (reference) | +7.7 (2.7 to 12.6) | −6.4 (−10.2 to −2.6) | +1.4 (0.7 to 2.2) |
| Near-infrared ratio, per 0.1 | +0.03 (−0.49 to 0.55) | +0.01 (−0.32 to 0.34) | 0.00 (−0.06 to 0.06) |
| Near-infrared-rich profile, yes vs no | +4.1 (−6.7 to 14.9) | +3.7 (−4.1 to 11.5) | −0.7 (−2.3 to 0.8) |
| Brightness, per 10-fold | +4.3 (−1.7 to 10.3) | −0.8 (−4.8 to 3.1) | +0.3 (−0.5 to 1.2) |
| Lit minutes, per 60 | −0.5 (−4.6 to 3.6) | +0.5 (−2.4 to 3.4) | −0.03 (−0.60 to 0.55) |
| Near-infrared ratio, per 0.1, with blue share in the model | +0.31 (−0.31 to 0.94) | −0.21 (−0.56 to 0.14) | +0.05 (−0.01 to 0.12) |

**Supplementary Table 12. Bias grid for an unmeasured group variable such as sex or race/ethnicity.** Each cell gives the share of the main-model per-5-point slope that would be retained under two conditions: a group’s usual outcome differs from the rest by the stated minutes, and the group’s share of homes also differs by the stated amount per 5 points of blue share within site. The bias is the product of these two differences, and negative values mean the slope would reverse. The whole grid is shown, rather than only its favorable corners. Actigraphy in the Multi-Ethnic Study of Atherosclerosis provides external values for group differences in sleep [33]. The grid was written before sex and race/ethnicity were available. Supplementary Table 13 gives the estimates with them.

| Outcome | Group difference in the usual outcome, min | Kept, share differing by 0.02 per 5 points | Kept, 0.05 | Kept, 0.10 | Kept, 0.15 | Kept, 0.20 | Share difference that halves the slope |
| --- | --- | --- | --- | --- | --- | --- | --- |
| Total sleep | −15 | 0.96 | 0.90 | 0.80 | 0.70 | 0.60 | 0.25 |
| Total sleep | −30 | 0.92 | 0.80 | 0.60 | 0.40 | 0.19 | 0.12 |
| Total sleep | −45 | 0.88 | 0.70 | 0.40 | 0.09 | −0.21 | 0.08 |
| Total sleep | −60 | 0.84 | 0.60 | 0.19 | −0.21 | −0.61 | 0.06 |
| WASO | +5 | 0.98 | 0.96 | 0.92 | 0.87 | 0.83 | 0.60 |
| WASO | +10 | 0.97 | 0.92 | 0.83 | 0.75 | 0.66 | 0.30 |
| WASO | +15 | 0.95 | 0.87 | 0.75 | 0.62 | 0.50 | 0.20 |
| WASO | +20 | 0.93 | 0.83 | 0.66 | 0.50 | 0.33 | 0.15 |

**Supplementary Methods 2. Detailed methods.** This section gives the full methods from which the main text’s Methods were condensed, including every rule, check and dated hypothesis.

*Sensor, evening window and exposures.*

Evening light was measured with an environmental sensor built on a multispectral chip (ams AS7341) with eight visible channels centered at 415, 445, 480, 515, 555, 590, 630 and 680 nm, a clear channel and a near-infrared channel at 910 nm [28,29]. It recorded uncalibrated relative intensity every 5 seconds. Blue share is therefore a share of the sensor signal, not of light power. The 2,231 homes were measured with 192 devices (median 12 homes each). AI-READI did not restrict enrollment of more than one person per household [26], and the dataset does not identify shared households; each participant's sensor is treated as one home. Participants placed the sensor in a frequently used room and described that room, and we coded their descriptions as bedroom, living area, kitchen or dining area, office or other.

The evening ran from local civil dusk (sun 6 degrees below the horizon, computed for each site and date) to midnight. A reading counted only if all eight visible channels and the near-infrared channel were finite, and samples taken while the sensor's own display was lit were dropped. A sample counted as lit when the summed visible signal exceeded three times the summed quantization step of the visible channels.

An evening was eligible if it had at least 80% of its expected samples and 10 lit minutes, and a home needed at least 5 eligible evenings. As a check, an independent re-derivation from the raw files closely reproduced the home values (Spearman correlations 0.993 to 0.998 for blue share, the near-infrared ratio and brightness).

**Exposures.** Blue share was the 445 and 480 nm signal as a share of the eight visible channels. It was taken as the median across lit samples each evening, then the median across evenings for each home, and is reported per 5 percentage points (about 1.2 SD). The red-to-blue ratio was log2 of the 630 and 680 nm signal over the 445 and 480 nm signal, reported per doubling. Brightness was the median summed visible signal while lit (relative units, log10), and lit minutes counted minutes above the lit threshold, a near-dark level rather than a physiological one, in the first 3 hours after civil dusk.

Homes whose near-infrared signal exceeded 0.455 of the visible signal were classed as near-infrared-rich, a sensor profile typical of incandescent or halogen light but not a confirmed lamp type. The cut-off came from the light data alone, without reference to sleep: it is the lowest point between the two peaks of the distribution of the homes' near-infrared ratios (log scale, kernel density), estimated in the earlier analyses of light at night and glucose in the same data, and the two peaks were not well separated. In a simulation from the manufacturer's response curves, such light gives a near-infrared ratio of roughly 1 and white LED light about 0.02 (Supplementary Methods 1). In the cohort, the medians were 1.28 in near-infrared-rich homes and 0.05 in the others. In the remaining low near-infrared homes, the short-wavelength channels are less distorted, though not undistorted. We report estimates in these homes alongside those in all homes. However, this subgroup was defined after the all-homes association was known.

*Sleep and heart-rate measures.*

Participants wore a Garmin vívosmart 5 on the wrist. Each night came from Garmin's sleep-stage records (light, deep, REM, awake and, rarely, unknown). Records of any label were merged into one episode wherever the next record began within 60 minutes of the latest end so far. Within each episode, sleep onset and final awakening were the start of the first and the end of the last light, deep or REM record, so awake records before onset or after final awakening were not counted; each evening (the local date of onset minus 12 hours) kept its longest sleep period of at least 3 hours.

Total sleep was the union of light, deep and REM records within the sleep period, so overlapping records were not double-counted. Wake after sleep onset (WASO) was the sleep period minus total sleep; awake records, records labeled unknown and any time without a record all counted as wake. Efficiency was total sleep as a percentage of the sleep period. Finally, each person’s usual value was the median across nights, in people with at least 3 nights.

The nightly lowest sleeping heart rate was the 5th percentile of heart rate. It was computed over the whole sleep period and, separately, over minutes Garmin scored as light, deep or REM sleep ("asleep minutes"). We also computed mean heart rate over asleep minutes and a dipping ratio: mean asleep heart rate divided by mean heart rate from 10:00 to 20:00 on the evening's date. Garmin's stress score, derived from heart-rate variability (0 to 100), was averaged over the same windows with error codes removed.

*Covariates.*

The main model adjusted for age, site, season, diabetes stage, sensor room, evening brightness, and lit minutes. Age, site, season and diabetes stage were treated as likely common causes of home lighting and sleep, sensor room as a feature of the measurement, and the blocks below as further possible common causes. Brightness and lit minutes were included so that color is compared at equal amounts of light. Sleep timing, which may lie on the pathway, was not adjusted for. Further models added BMI and HbA1c from the study visit, and overnight room temperature from the same sensor (median 00:00 to 06:00). Oxygen desaturation was the percentage of recorded time with oxygen saturation below 90%.

Confounders entered in blocks, added in order to the same homes:

1. Socioeconomic position and housing: years of education; food insecurity (either of two PhenX items often or sometimes true); Medicaid and employer insurance; cost-related delays in care or prescriptions for the respondent or household; housing instability; housing problems such as pests, mold or lack of heat; and neighborhood housing type.
2. Vision: better-eye photopic acuity and mesopic contrast sensitivity.
3. BMI and HbA1c.
4. Smoking (ever and current), any alcohol and any sleeping-pill use in the past 2 weeks.
5. The CES-D-10 depression score, entered last because it includes a sleep item.

We coded all items from AI-READI’s published questionnaires. Sex, race, and ethnicity are held in AI-READI's controlled-access tier, which became available only after the first submission, so the models in this section do not include them. Supplementary Methods 3 reports the models with them (amendment 4), which the main text reports as primary.

*Statistical models, checks and dated hypotheses.*

**Within versus between homes.** In night-level data from people with at least 5 nights, one model included each home's mean blue share and the night's deviation from it. It also included within- and between-home terms for brightness and lit minutes, a weekend-evening indicator and person-level covariates, with person-clustered standard errors. Every night-varying term, including the weekend indicator, was split into within- and between-home parts; the within slope was checked against explicit person fixed effects, and a Wald test compared the within- and between-home slopes.

**Extreme homes and large nightly changes.** To check that a few unusual homes did not drive the across-home slope, we refit the model by fifths of blue share, after trimming the top and bottom 2.5% of blue share, and with robust (Huber) regression. To check that the within-home null did not merely reflect small nightly changes, we compared nights at least 1 SD (about 2 points) bluer or warmer than the home's usual level with that home's other nights, holding brightness, lit minutes and weekend fixed.

**Devices and twilight.** Errors were also clustered on device, and device fixed effects compared homes measured by the same device; because device and site are confounded, those models drop site. The evening window opens at civil dusk, so residual twilight and mixed sources can enter early in the evening; blue share was therefore recomputed from samples after nautical dusk (sun 12 degrees below the horizon) and from 21:00 to midnight (lit samples after civil dusk only).

**Red versus blue.** Warmer lamps add red light as they remove blue, so blue share alone cannot say which end of the spectrum matters. To address this, we entered blue share (445 and 480 nm) and red share (630 and 680 nm) in one model, with low near-infrared homes primary, and tested whether each slope differed with self-reported cataract. A blue-light mechanism predicts that blue share keeps its association and that its slope weakens with cataract. In contrast, a red-light mechanism predicts that red share keeps its association and that its slope does not weaken, because a cataract filters long wavelengths little. These hypotheses were dated 2 October 2026, before the analysis was run. Because the shares are compositional, a higher red share means lower shares elsewhere by construction; the joint model therefore contrasts each end with the middle of the visible band rather than estimating independent effects, and blue share remains the primary descriptor.

**Dose.** We tested interactions of blue share with brightness (per 10-fold) and with lit minutes (per 60 minutes). We also estimated slopes by brightness third. In each third we computed night-to-night reliability (one-way intraclass correlation), the reliability of the home value and how many quantization steps the blue signal sat above zero.

**Modifiers.** Hypotheses were written and dated on 1 October 2026, before the modifier models below were run, although site, BMI, HbA1c and brightness-third checks had already been run (Supplementary Table 6), so those modifiers are exploratory. The dated test predicted a smaller WASO slope with self-reported cataract (one-sided). Age, diabetes stage, HbA1c, site, BMI, oxygen desaturation, depression and diabetes-distress scores and sensor room were tested two-sided with Holm correction. Self-reported glaucoma, age-related macular degeneration and diabetic retinopathy were added on 5 October 2026, after the cataract result was known and before their models were run: glaucoma predicted a smaller slope (one-sided), because glaucoma damages the melanopsin-containing ganglion cells, while the other two were two-sided. These ask whether eye disease changes the spectrum–sleep slope, not whether light exposure differs by eye disease.

An exploratory lens proxy split self-reported cataract at the age-adjusted median of better-eye mesopic contrast sensitivity. We took the lower half as more likely to have an unoperated, clouded lens, and the upper half as more likely to have an operated or mild one. The prediction was lower half < no cataract < upper half, tested one-sided as upper minus lower.

**Fragmentation and cardiac markers.** Cardiac analyses used nights with heart rate recorded in at least half of the sleep period's minutes (readings of 25 to 220 bpm, averaged within each clock minute; the heart-rate coverage rule), with all nights as a sensitivity analysis for the within-person models. Within persons, nightly markers were regressed on WASO (per 30 minutes) with person fixed effects, adjusted for sleep-period length, with person-clustered errors. Between people, usual markers were regressed on usual WASO (per SD) adjusted for age, BMI, HbA1c, site, season and diabetes stage. Spectrum–marker models added sensor room, brightness and lit minutes, with and without usual WASO. The samples differ by model. The within-person models used the 1,323 people with at least 3 nights meeting the coverage rule (about 11,150 nights), and the across-person models used the 1,284 people with usual markers and every covariate of the cardiac model. The night-level light models (Supplementary Results) used the 1,029 people with at least 5 such nights that also had evening light values (8,385 nights). Finally, the fully adjusted cardiac models (Table 4D) used the 989 people with every adjustment block, and the bedroom comparison used the 507 of the 1,284 whose sensor was in the bedroom.

**Products of associations and sensitivity.** The product of the spectrum–WASO and WASO–marker coefficients was computed with 2,000 person-level bootstrap resamples. It describes the two associations together and is not an estimate of mediation: both paths may be confounded, usual WASO and usual heart rate have no temporal order, and Garmin's staging uses heart rate. We computed E-values with the VanderWeele–Ding approximation for continuous outcomes [31], standardizing each estimate by the outcome’s SD across homes (74 minutes for total sleep, 54 for WASO). We fit adjusted models in complete cases and, as the primary adjusted estimate, after multiple imputation by chained equations. The imputation used 20 imputations after 10 burn-in cycles and predictive mean matching, with the outcome and exposure in the imputation model, and results were combined by Rubin’s rules. The fraction of missing information for the blue-share slope was 0.001. Daily steps served as an exploratory comparison with another health measure; minimum detectable differences are 2.8 times the standard error.

**Sleep regularity (exploratory).** The Sleep Regularity Index, the probability of being in the same sleep–wake state at times 24 hours apart scaled from 0 to 100 [41], was computed from the Garmin minute-level stages over at least 5 valid days (days with more than 6 hours of missing wear excluded; gaps of 10 minutes or less carried forward; local clock time). It was added on 7 October 2026 after its association with blue share had been seen, so it is reported as an exploratory secondary outcome. We examined regularity against each light exposure and the four exposures together.

**Evening spectrum and the sleeping heart: acute, dose, room and frequency.** Four further tests, dated 8 October 2026 before they were run, used nights meeting the heart-rate coverage rule. The within- and between-home decomposition was repeated with each night's cardiac markers as outcomes, with sleep-period length split the same way, together with the large-change contrast; brightness and lit-minute interactions were tested for each usual marker; the spectrum–cardiac slopes were estimated in bedroom sensors and tested for a room difference; and two frequency measures, evenings per week at least 2 points bluer than the home's own median and evenings per week above the cohort's top-fifth cut, were used as exposures for sleep and cardiac outcomes. We stated in advance that, because the habitual association was weak, the acute test was likely to be null.

**Steps-only check.** Garmin's staging uses heart rate, which autonomic neuropathy in diabetes can alter, so night-time walking and regularity were also measured from step counts, which carry no heart rate (dated 8 October 2026). The rest window prespecified that day failed its validity check: it bridged short daytime walks, ran a median 17.6 hours and agreed poorly with Garmin's sleep episode, so its results are not interpreted. After that failure was seen, we added three measures (amendment 2). One was a stricter steps-only window (zero-step runs of at least 60 minutes joined across gaps of at most 20 minutes and 250 steps), read only if its midpoint agreed with Garmin's (median difference of 60 minutes or less and Spearman 0.5 or more). Another was minutes of walking and getting-up bouts inside Garmin's own sleep period, a count that uses no heart rate. A last measure was regularity computed with Garmin's sleep window but walking as the only wake. Interdaily stability and intradaily variability of hourly steps, and minutes with steps from 00:00 to 06:00, need no window. We compared their associations with blue share and with diabetes stage against those of the Garmin measures. The stricter window passed its gate: on the 9,942 nights with both windows, its midpoint lay a median 34 minutes from Garmin's (Spearman 0.69), and it covered a median 99% of Garmin's sleep episode. In the 1,425 homes with all three regularity measures, regularity per 5 points of blue share was −1.16 points with Garmin's index (95% CI −1.91 to −0.40), −0.61 with Garmin's window and walking as the only wake (−1.36 to 0.14) and −0.46 with the steps-only window (−1.17 to 0.24). Walking in the steps-only window was not associated with blue share (+0.03 minutes, −0.06 to 0.11). Inside Garmin's sleep period, walking rose by 0.64 minutes (−0.04 to 1.31) and getting-up bouts by 0.13 (−0.01 to 0.26), against 5.97 minutes of Garmin WASO (2.43 to 9.51), that is, 0.075, 0.078 and 0.110 SD. The diabetes-stage gradient had more support: walking inside Garmin's sleep period and getting-up bouts rose with stage (0.089 and 0.108 SD per stage, both 95% CIs excluding 0), as Garmin WASO did (0.128 SD). The steps-only regularity index, which agreed only weakly with Garmin's (Spearman 0.21), showed neither association clearly (−0.043 SD per 5 points of blue share and −0.037 SD per stage, both CIs including 0). Because walking captures only wake spent on one's feet, these measures agree with Garmin's in direction but cannot show how much heart-rate-based staging contributed to the Garmin associations with blue share.

**Analyses added after the plan was frozen.** On 9 October 2026, before they were run, five exploratory analyses were added (amendment 1 to the analysis plan): (1) whether tonight's sleep tracks the mean blue share of the previous 3 or 5 evenings within person, with tomorrow evening's blue share as a falsification test; (2) sleep onset, wake-up and midpoint, as a test of circadian delay; (3) the brightness gradient with brightness centered on each sensor, which removes sensor-to-sensor gain error on the log scale; (4) breathing rate during sleep, deep and REM sleep share, REM latency, awake bouts and the asleep stress score; and (5) the near-infrared ratio, brightness and lit minutes as exploratory comparisons for specificity. Results are in Supplementary Table 9.

**Initial screen.** The screen was specified on 26 September 2026, after analyses of light at night and glucose in the same data. Between homes, usual sleep onset, midpoint and duration (each home's median over at least 3 nights) and the sensor's usual lights-off time (the last lit moment before 04:00 after 5-minute smoothing, median over eligible evenings) were each regressed on blue share (per 5 points), red share (per 5 points) and the red-to-blue ratio (per doubling), with the main-model covariates and HC3 errors: 12 tests, read with Bonferroni correction. The same combinations were fitted night to night within person (person fixed effects; glucose in the first 5 hours of sleep in place of lights-off). In the first run, no test passed the correction; the smallest p values were for lights-off (0.037 for blue share and 0.048 for the red-to-blue ratio). Garmin total sleep was then corrected on 1 October 2026: overlapping stage records had been summed, so total sleep exceeded the time from sleep onset to waking on 2,155 nights. The corrected definition is the one in the Methods, which the independent outcome check reproduced. In the rerun, blue share and the red-to-blue ratio passed for sleep duration (p = 0.001 each). WASO, efficiency and wake-up time were added after the rerun.

**Multiple testing.** The analysis plan, frozen on 8 October 2026 after the main results were known, grouped tests into families, each corrected separately: the cataract test one-sided without correction; the other modifiers by Holm's method; the cardiac markers by Holm's method within each question; and exploratory comparisons by the Benjamini–Hochberg method. Because the families were set after the results they govern were seen, these corrections describe the strength of the evidence rather than control error. Except for the cataract test, the red-versus-blue test and the cardiac tests dated 8 October, all analyses are exploratory. We did not pool the tests of a light effect, because each tests a different prediction; instead, we read each from its CI against the predicted value. Supplementary Table 8 lists every family, its method and the tests that pass it.

**Software and code.** Analyses used Python 3 with pandas and statsmodels. A generative AI tool (Claude, Anthropic) helped write the analysis code from the authors' written specifications, to speed the writing of a pipeline with many steps. The authors reviewed the code, tested it on synthetic data and ran it only on their own computers and, for the analyses with sex and race/ethnicity, on OHSU's secure system. An independent re-derivation of the exposures from the raw files agreed closely with the main pipeline (Spearman 0.993 to 0.998), and an automated reproducibility check confirmed that 26 key numbers quoted in the text matched the analysis output. The tool saw group-level summaries only.

*Amendment 3 analyses.*

**Plan and run.** A further set of analyses, amendment 3 (plan dated 2 November 2026; version 2 the same day, after a simulated pre-submission review), named for each analysis one designated estimate and a decision rule with numeric thresholds and an in-between zone, all written before the run; the plan and the scripts were not posted before the run, as the plan intended; both are available from the corresponding author on request, with the run's date and the SHA-256 sums recorded before it. The script ran on the analysis computer on 2 November 2026 (version P5-2026-11-02r3c, on pipeline version e9; the plan had it follow version e10, not yet run) and was rerun on 3 November (version P5-2026-11-03r3d). The rerun added the check against the corrected Methods, fit diagnostics and two cross-checks for the mixed model, and it closed small counts that the first output printed or let be recovered by subtraction; no earlier estimate changed. Only group-level summaries left the computer, and only the rerun's output is shared. The plan also left two choices to the authors. These were due before the run but were settled on 3 November, as recommended, before the results were read, and both kept the defaults the run had used. First, the raw blue share in all homes stays the primary exposure, with the designated near-infrared-clean estimate beside it. Second, the LED-B1 calibration stays primary, with the datasheet’s Figure 16 test LED as a sensitivity analysis.

**Outcome check.** The plan's first check re-derived each night from the raw Garmin stage records, and a second script, written by an AI agent from the Methods' wording without the analysis code, repeated it; the rule allowed at most 5% of nights off by more than 1 minute in onset, final awakening or total sleep. The first run did not meet it: the code ended each night at the end of the last light, deep or REM record, leaving out trailing awake records, whereas the Methods said the end of the merged episode (30.5% of nights off). As the plan provides, the Methods were corrected rather than the outcomes rebuilt, and both checks then agreed (under 0.1% of matched nights off in the second script's version 1.1, which added the corrected rule after the first run, and 0.0% in the amendment 3 script's rerun, version P5-2026-11-03r3d; version 1.2, run the same day on a second computer, gave the same result and reproduced the cardiac coverage rule as the code applies it on more than 99.9% of matched nights). The cardiac coverage rule was also corrected to the one the code applies (heart rate in at least half of the sleep period's minutes).

**Designated analyses.** Outcomes: each sleep period was split into scored sleep, scored awake, other labels and time with no record, and two definitions of well-recorded nights were designated: stage records over at least 90% of the period, and no internal gap of 10 minutes or more with heart-rate coverage (the share of 5-minute bins with a reading) of at least 80%. Windows: blue share was computed in the 2 and 3 hours before each night’s sleep onset and in the 2 hours before the home’s usual onset (co-primary within homes). Each window started no earlier than nautical dusk and needed at least 10 lit minutes. In bedroom sensors, light while scored asleep was added. Within homes: the slope expected if the across-home association acted on the same night (each night's blue share run through a single step at 12.6%, the published top-fifth cut), whose half was compared with the within-home 95% CI; nights above against below 12.6% (90% CI above −10 minutes); slopes in home fifths 4 and 5 (90% CI above −6 minutes per 5 points); and, for the designated window, a 90% CI above −4.05 minutes, half the published between-home slope, a margin first added in review after the version e9 results were known. Near-infrared: blue share from offset-corrected lit samples with a near-infrared ratio of 0.10 or less and at least 10 times the summed quantization step, in homes with at least 5 evenings of 10 such lit minutes; a leak correction subtracting from each channel a coefficient times the near-infrared counts above the LED level (LED-B1 coefficients); and a sign test of the 415-nm share against the near-infrared ratio within near-infrared-rich homes. Signal: the same count floor was applied to all lit samples. A screen index (590 nm over the mean of 555 and 630 nm) was also designated, to be read only if it passed a validity gate set before the run. Shape: a restricted cubic spline with 4 knots and a Wald test of nonlinearity. The co-primary shape estimand was the imputed, fully adjusted contrast of homes above versus below 12.6%. Selection: inverse-probability-of-selection weights from age, site, season, diabetes stage and sensor room. Other estimators: median regression, log WASO, usual values weighted by nights and a random-intercept mixed model of nightly values. For total sleep, the mixed model gave an implausible within-home variance (an SD of about 7 hours) with every optimizer that converged; without the nights of more than 16 hours of total sleep, the SD was 1.6 hours. We therefore report the total-sleep mixed model only from the run without those nights (Supplementary Results). For both outcomes, we report two cross-checks added after the first run: generalized estimating equations with exchangeable correlation within home, and home-clustered least squares on the same nights. Sex and race/ethnicity: without the controlled-access tier, robustness values [35] benchmarked against site and the socioeconomic block, and a bias grid (Supplementary Table 12), and, once the controlled-access tier arrived, plan G (Supplementary Methods 3). Each designated home-level refit was repeated as the primary estimand and compared with the published definition's primary estimand in the same homes.

**Checks before submission.** Four checks were run under a plan dated 9 November 2026: the sleep period as an outcome, the modifier models with total sleep as the outcome, the night-level tables without nights whose sleep period exceeded 16 or 12 hours, and height, waist and hip circumference as covariates. They reproduced every published number they rebuilt and are reported in the Supplementary Results.

**Supplementary Results. Further results.** This section gives the full results from which the main text’s Results were condensed, and the exploratory secondary outcomes.

*Sample and exposure.*

Blue share differed more between homes than between nights. The SD of home values was 4.1 points, against a night-to-night SD of 2.0 points within a home. Within brightness thirds, the reliability of a single night's value was 0.70 to 0.77, and that of each home's value was 0.96 to 0.97. However, neither measure shows how reliably a night's deviation from the home's usual level is measured.

Near-infrared-rich homes had higher shares at 445 and 480 nm (5.7% and 6.4% of the visible signal, against 3.2% and 4.4% in other homes; Supplementary Table 2). This is the pattern the manufacturer's response curves suggest for incandescent or halogen light (Supplementary Methods 1). Median overnight room temperature was about 24 °C.

*Robustness and confounding.*

The association did not rest on a few outlying residuals. Trimming the top and bottom 2.5% of blue share steepened the sleep-duration slope (−9.4 minutes; −15.4 to −3.3) but lowered WASO to +5.2 minutes (0.6 to 9.8). Robust regression gave −7.6 minutes of sleep (−12.2 to −3.0) and +4.4 minutes of WASO (1.1 to 7.6; Supplementary Table 4). However, the association was concentrated in the bluest fifth of homes (median blue share 14.4%; Figure 2). Compared with the lowest fifth, these homes had 15.8 minutes shorter usual sleep (3.9 to 27.8) and 10.6 minutes longer WASO (1.4 to 19.8), whereas the contrasts for fifths 2 to 4 had CIs including zero (Supplementary Table 4).

**Devices and twilight.** The 1,743 homes with sensor data were measured by 189 devices (median 9 homes each), and the 1,512 analyzed homes used all 189 (median 8 homes each). Clustering errors on device left the CIs almost unchanged (sleep −7.4 minutes; −11.9 to −3.0), and comparing homes measured by the same device gave −8.0 minutes of sleep (−13.4 to −2.7) and +6.1 minutes of WASO (2.0 to 10.2; Supplementary Table 7). Blue share computed only after nautical dusk correlated 0.985 with the full-window value; it left total sleep unchanged (−7.5 minutes against −7.6 in the same 1,500 homes) and lowered WASO by 15% (+4.9, 1.5 to 8.3, against +5.8). The 21:00-to-midnight window, available for 1,401 homes, gave −7.2 minutes of sleep (−11.6 to −2.8) and a WASO estimate 36% below the full window's in the same homes (+3.4; −0.5 to 7.2, against +5.3). For early sleepers this window includes time after sleep onset, so it does not test pre-bed light; windows ending at each night's onset do (Amendment 3 analyses, below).

Adjustment for overnight room temperature changed little: sleep was 6.8 minutes shorter (2.2 to 11.4) and WASO 5.96 minutes longer (2.42 to 9.51), against 5.97 in the main model. The WASO slope was also similar across sites (Birmingham +6.3, San Diego +4.0, Seattle +7.7 minutes; p = 0.69).

Without covariates, sleep was 7.4 minutes shorter per 5 points (2.9 to 11.9) and WASO 5.9 minutes longer (2.3 to 9.5); with the design variables alone (age, site, season, diabetes stage and sensor room), 6.6 minutes shorter (2.1 to 11.1) and 5.7 minutes longer (2.2 to 9.2). In the 1,127 homes with every covariate, the estimates with the main-model covariates were −8.8 minutes of sleep and +6.2 minutes of WASO. Socioeconomic position and housing reduced them by 7% and 1% respectively, and vision changed them little. Adding BMI and HbA1c, and then smoking, alcohol, and sleeping pills, brought the total reduction to 18%: sleep 7.2 minutes shorter (1.3 to 13.1) and WASO 5.1 minutes longer (1.0 to 9.1; Table 2). The depression score changed little further, and low near-infrared homes gave −9.1 minutes. With missing covariates imputed in all 1,512 homes, the fully adjusted estimates were 5.8 minutes shorter sleep (1.2 to 10.5) and 5.1 minutes more WASO (1.7 to 8.6).

A higher blue share was modestly more common in disadvantaged homes and among people with poorer contrast sensitivity. Blue share was 0.7 points higher with food insecurity (0.1 to 1.3), 0.7 points higher with Medicaid (0.1 to 1.3), 0.6 points lower with employer insurance (0.1 to 1.0) and 0.16 points higher per 0.1 log unit of mesopic contrast sensitivity lost (0.04 to 0.28). It showed no clear gradient by education, housing instability (+1.0 points; −0.3 to 2.4), housing problems, neighborhood housing type or acuity (Supplementary Table 3). Vision was not associated with sleep (per line of acuity lost, +1.3 minutes of sleep, −2.5 to 5.1; per 0.1 log unit of contrast sensitivity lost, +0.4, −2.2 to 3.1), and adding it left the slope unchanged (−7.6 vs −7.7 minutes in the 1,501 homes with vision measures). In an exploratory comparison with another health measure, daily steps were not associated with blue share (−145 steps per 5 points; −392 to 102; minimum detectable difference about 350 steps).

E-values were 1.42 for sleep duration and 1.45 for WASO (1.22 and 1.25 for the CI limits), and 1.36 and 1.40 for the imputed, adjusted estimates (1.14 and 1.20). To explain the estimates away, an unmeasured confounder would need risk-ratio associations of that size with both blue share and the outcome, conditional on the measured covariates.

*Tests of a light effect.*

**Large nightly changes.** Nights at least 2.0 points (1 SD) bluer than the home's usual level did not have shorter sleep: +3.9 minutes (−4.8 to 12.5) across 938 nights averaging 4.2 points bluer, where the between-home slope predicted −6.8 minutes (Table 3D). Nights at least 2.0 points warmer did not have longer sleep (−5.0 minutes; −13.1 to 3.1; predicted +6.2). For WASO, both contrasts ran in the predicted direction at about 58% of the predicted size, with CIs that included both zero and the prediction (bluer nights +2.5 minutes, −3.4 to 8.4; warmer nights −2.3, −8.2 to 3.5).

**Previous evenings and sleep timing (exploratory).** Per 5 points of the previous evenings' mean blue share, holding the current evening’s fixed, total sleep was +1.9 minutes (−5.7 to 9.5) for the previous 3 evenings and −4.3 minutes (−15.7 to 7.0) for the previous 5, and four bluer evenings in a row gave −4.5 minutes (−16.0 to 6.9). For WASO, the same estimates were −0.5 minutes (−5.9 to 4.8), +9.6 (1.2 to 17.9) and +5.5 (−2.2 to 13.1). Two of the three total-sleep estimates are about half the between-home slope, and two of the three WASO estimates match or exceed it. Therefore, these tests can neither support nor exclude a cumulative effect. The following evening's blue share did not predict the current night’s sleep (total sleep −0.8 minutes, −5.7 to 4.0; WASO +1.9, −1.0 to 4.9). Bluer homes did not sleep later: usual sleep onset was +1.9 minutes per 5 points (−3.9 to 7.6) and the midpoint +1.4 (−3.6 to 6.4; Supplementary Table 9).

High reliability of home values (0.96 to 0.97 in every third) does not show that dim homes were measured validly, because a constant offset is perfectly repeatable. The weaker total-sleep slope in dim homes may therefore reflect coarse measurement. In the dimmest third, the blue signal sat a median of 2.5 quantization steps above zero, against 10 and 72 in the middle and brightest thirds.

**Dose within each sensor (exploratory).** Sensor-to-sensor gain error could flatten a brightness gradient, but at most 9% of brightness variance lay between sensors, and brightness centered on each sensor did not modify the slope (WASO −0.3 minutes per 10-fold; −5.9 to 5.2; total sleep −4.5; −12.4 to 3.5). Lit minutes behaved as a marker of being up late rather than as a dose: each extra hour lit in the first 3 hours after dusk was associated with a 10.8-minute later usual sleep onset (6.0 to 15.5).

**Red versus blue.** In low near-infrared homes, blue and red shares were strongly correlated (r = −0.67), although the two ends of the composition could still be compared. With both in one model, blue share kept its association with sleep duration (−9.7 minutes per 5 points; −16.4 to −3.0), WASO (+5.4 minutes; 0.2 to 10.7) and efficiency (−1.3 points; −2.3 to −0.3), whereas red share lost its association (sleep −0.1 minutes; −3.5 to 3.2; WASO −1.2, −3.8 to 1.3; Supplementary Table 5). Neither slope weakened with self-reported cataract: the blue-share WASO slope was +14.0 minutes with cataract and +4.7 without, and the red-share slope −4.7 and −2.3.

**Other features of the sensor signal (exploratory comparisons). Other features of home light were not associated with sleep (Supplementary Table 11)**. Per SD of each exposure, total sleep differed by +0.2 minutes with the near-infrared ratio, +3.0 with brightness and −0.5 with lit minutes, against −6.0 with blue share. The near-infrared-rich profile was not associated either. The largest raw p of the 12 comparisons was 0.99 and the smallest 0.16 (brightness, total sleep), so all 12 had Benjamini–Hochberg adjusted p = 0.99.

**Lens and other modifiers.** The dated cataract prediction could not be tested as intended, because the item mixes operated and unoperated lenses (Supplementary Discussion). The WASO slope was +10.9 minutes per 5 points with self-reported cataract and +4.3 without (difference +6.7; −1.4 to 14.8; one-sided p = 0.95; Supplementary Table 1). The slope also rose with age (+2.2 minutes per decade; −1.2 to 5.6), but not among people without cataract (−0.2; −4.4 to 4.0). The same models with usual total sleep as the outcome gave no evidence that the slope differed by any modifier (Supplementary Table 1B; smallest Holm p = 1.0; smallest raw p = 0.08, self-reported glaucoma). By diabetes stage, the slope was −7.4 minutes per 5 points (−15.1 to 0.3) without diabetes, −10.4 (−18.2 to −2.7) with prediabetes or lifestyle-controlled diabetes, −3.6 (−13.5 to 6.3) on oral or non-insulin injectable medication and −10.2 (−24.0 to 3.6) on insulin (joint p = 0.73; a difference of 6.5 minutes per stage would have been detectable). By site, it was −5.0 (−11.8 to 1.7) in Birmingham, −8.9 (−17.4 to −0.3) in San Diego and −9.4 (−18.5 to −0.2) in Seattle (joint p = 0.68).

The exploratory lens proxy also ran opposite to prediction. Among people reporting cataract, the half with lower age-adjusted mesopic contrast sensitivity had a WASO slope of +12.5 minutes (2.3 to 22.8) and the upper half +7.4 (−2.0 to 16.9), against +4.4 without cataract in the same model (+4.3 in the two-group model; upper minus lower −5.1; one-sided p = 0.76). The lower half did have worse mesopic contrast sensitivity at similar age and acuity (median 1.16 vs 1.36 log units).

Neither depression nor diabetes distress modified the slope (per SD, −1.2 minutes, −5.3 to 3.0; and −2.9, −6.2 to 0.4; Supplementary Table 1). BMI's interaction was p = 0.04 on its own but 0.50 after Holm correction across the secondary modifiers, and no adjusted p was below 0.50. Of the three eye diseases added after the cataract result, only glaucoma ran in the predicted direction: the WASO slope was −3.1 minutes per 5 points among the 148 people reporting glaucoma, against +7.1 among the rest (difference −10.1; −26.5 to 6.2; one-sided p = 0.11). Macular degeneration (98 people; difference +6.5, −10.0 to 23.0) and diabetic retinopathy (76 people; +18.5, −5.7 to 42.6) showed larger rather than smaller slopes, with CIs too wide to say more.

*Sleep regularity and other secondary outcomes.*

**Sleep regularity (exploratory).** Among 1,474 homes with a regularity index (median 66.6; IQR 59.4 to 73.1), regularity was 1.1 points lower per 5 points of blue share (−1.85 to −0.34; p = 0.004) and 1.1 points higher per doubling of the red-to-blue ratio (0.3 to 1.9), with no association for brightness (+0.03 per 10-fold, −0.82 to 0.88) or the near-infrared ratio (−0.07 per 0.1, −0.19 to 0.06) and no clear association for lit minutes (−0.5 per hour, −1.2 to 0.1). With the four exposures in one model, blue share kept its association (−1.0; −1.8 to −0.2). Unlike sleep duration, regularity could not separate the two ends of the spectrum: in low near-infrared homes, blue share alone (−1.1; −1.9 to −0.2) and red share alone (+0.5; 0.1 to 0.9) were each associated with regularity, but neither remained so with both in the model (blue −0.7, −1.9 to 0.5; red +0.3, −0.4 to 0.9). Regularity was not associated with usual sleep duration (+1.2 minutes per SD, −3.3 to 5.7) but was strongly associated with WASO (−29 minutes per SD, −32 to −26; Spearman −0.59). This overlap is partly built in, because minutes awake inside the sleep period are what make the same clock time differ from one night to the next.

**Beyond heart rate (exploratory).** Bluer homes had more separate awake bouts per night (+0.16 per 5 points; 0.05 to 0.28; Holm-adjusted p = 0.03), but this association was fully carried by usual WASO (+0.01 with WASO in the model). Breathing rate during sleep (+0.03 breaths per minute; −0.09 to 0.16), deep sleep share (−0.04 points; −0.74 to 0.66) and REM latency (+2.1 minutes; −3.3 to 7.5) were not associated. REM share was 0.7 points lower per 5 points (−1.41 to 0.02; Holm-adjusted p = 0.28), the direction a laboratory study of evening light-emitting devices predicts [2]. Per 5 points of blue share, the product of the blue share–WASO and WASO–heart rate associations was 0.11 bpm (0.03 to 0.20), while the total association's CI (−0.17 to 0.93) spanned about ten times that product.

*Sleep fragmentation and the sleeping heart.*

Within persons, on nights that met the heart-rate coverage rule, a night with 30 more minutes of WASO had a lowest asleep heart rate 0.41 bpm higher (0.37 to 0.46), a mean asleep heart rate 0.56 bpm higher (0.50 to 0.61) and an asleep stress score 1.29 points higher (1.17 to 1.42; Table 4; Figure 4). Over the whole sleep period, the lowest heart rate rose 0.36 bpm (0.32 to 0.40). Restricting to asleep minutes did not shrink this estimate, so it is not an artifact of counting awake minutes. Over all nights, the estimates were 0.23 and 0.19 bpm; without the nights of more than 16 hours of sleep, they were 0.39 and 0.34 (below).

Across 1,284 people, each SD (54 minutes) more usual WASO was associated with a 1.2 bpm higher lowest asleep heart rate (0.7 to 1.7), a 1.55 bpm higher mean asleep heart rate (1.04 to 2.06) and a 3.6 point higher stress score (2.5 to 4.8). The dipping ratio was 0.008 higher (0.004 to 0.012), meaning less nocturnal dipping.

Evening spectrum itself was not associated with these markers. Per doubling of the red-to-blue ratio, the lowest asleep heart rate changed by −0.49 bpm (−1.08 to 0.08; p = 0.11) and the stress score by −1.31 points (−2.81 to 0.14; p = 0.09). Blue-share associations were weaker (lowest asleep heart rate +0.34 bpm per 5 points, −0.17 to 0.93; stress score +0.83, −0.46 to 2.25), and adjustment weakened all of them (Table 4D). The product of the exposure–WASO and WASO–marker associations was −0.12 bpm (−0.23 to −0.04) for heart rate and −0.38 points (−0.69 to −0.11) for stress per doubling. We do not read this product as mediation because the exposure–WASO path may be confounded, mediator–outcome confounders such as sleep apnea, autonomic neuropathy and medications were not measured, usual WASO and usual heart rate have no temporal order, and Garmin's staging uses heart rate.

**Acute, dose, room and frequency.** A bluer evening than usual was not associated with that night's cardiac markers: within homes, across 8,385 covered nights in 1,029 people, the slope per 5 points was −0.09 bpm for the lowest asleep heart rate (−0.28 to 0.11), −0.07 for mean heart rate (−0.27 to 0.14) and −0.11 for the stress score (−0.64 to 0.42), against between-home slopes of +0.60 (−0.17 to 1.37), +0.65 (−0.19 to 1.48) and +1.11 (−0.76 to 2.97). Nights at least 2 points bluer than usual showed no change in heart rate (−0.003 bpm; −0.36 to 0.36). Of the eight large-change contrasts, two reached p < 0.05 in inconsistent directions (a higher dipping ratio on bluer nights, a higher stress score on warmer nights), and neither survives Holm correction across the eight contrasts. Neither brightness nor lit minutes modified the spectrum–cardiac slopes: all eight interaction CIs included 0, and the one nearest to excluding it pointed away from a dose effect (lowest asleep heart rate, −0.51 bpm per 5 points for each 60 more lit minutes, −1.03 to 0.01). Slopes in the 507 bedroom-sensor homes of the cardiac sample did not differ from those in other rooms (all eight interaction CIs included 0; lowest asleep heart rate +0.48 bpm per 5 points, −0.61 to 1.58). The number of evenings per week above the cohort's top-fifth cut (12.6% blue share) tracked the fifth-of-homes result for sleep (1.9 more minutes of WASO, 0.6 to 3.1, and 2.9 fewer minutes of sleep, 1.3 to 4.5, per additional evening a week) but not the cardiac markers (all four CIs included 0; lowest asleep heart rate +0.03 bpm, −0.16 to 0.23). The number of evenings bluer than the home's own median was not associated with sleep or heart rate (total sleep −3.2 minutes per additional evening a week, −7.3 to 1.0; lowest asleep heart rate +0.27 bpm, −0.26 to 0.79). Among its six tests, there was one nominal association, with the dipping ratio (p = 0.04; Holm-adjusted p = 0.35 across the eight cardiac frequency tests).

*Sensor behavior.*

In near-infrared-rich homes, the short-wavelength channels were raised: 4.9% of the visible signal at 415 nm, against 1.7% in other homes (Supplementary Table 2; Supplementary Figure 1). This is consistent with the manufacturer's response curves, in which all eight visible channels also respond to near-infrared light: a simulated mixture with about half of the visible signal (a quarter of the light) from incandescent sources matches the raised short-wavelength shares better than the same mixture without that response, but it predicts a lower near-infrared ratio than observed (0.84 against 1.28), so the size of the response is not confirmed (Supplementary Methods 1). Across each home's evenings, blue share rose with the near-infrared ratio (+0.15 points per 0.1, 0.11 to 0.18, in near-infrared-rich homes; +0.22, 0.19 to 0.25, in others).

The sensor's flicker field reported 120 Hz in most lit samples in both groups (69% and 59%), so it did not separate lamp types. A brightness-fluctuation index intended to flag screen light failed a face-validity check (bedroom sensors scored higher than living-room sensors), so it was not used for adjustment.

*Amendment 3 analyses.*

**Outcomes as measured.** Stage records covered the sleep period almost without gaps: time with no record of any label averaged 0.03 minutes a night, and of all WASO minutes, 99% were scored awake and 1% carried other labels. Counting unrecorded time as sleep kept 1.00 of both slopes, and unrecorded time carried 0.00 of the bluest-fifth WASO contrast (−0.01 to 0.01). Requiring stage records over at least 90% of the period changed nothing (kept 1.00). On nights with no gap of 10 minutes or more and heart-rate coverage of at least 80%, total sleep was −7.18 minutes per 5 points (−11.93 to −2.42) and WASO +6.63 (2.93 to 10.32), 1.02 and 1.09 of the unrestricted estimates in the same homes; with retention weights, they were −6.62 (−12.97 to −0.27) and +6.64 (3.02 to 10.26). The strictest heart-rate coverage rule (readings in at least 90% of 5-minute bins, which drops 22% of nights; not designated) weakened total sleep to −5.72 (−11.26 to −0.19), and to −4.45 (−12.37 to 3.47) with retention weights; WASO was +5.50 (1.57 to 9.42). Under 0.1% of nights recorded more than 16 hours of total sleep; the home-level analyses use each home's median and are barely affected, and the night-level models include these nights, and a rerun without them is reported below. On 1.6% to 2.6% of nights across fifths, another sleep episode of at least 1 hour lay within 4 hours of the main one. The share of a home's nights that were split did not differ with blue share (0.02 points per 5 points; −0.37 to 0.41). Without split nights, the estimates were −7.34 minutes (−12.04 to −2.64) and +5.77 (2.19 to 9.34); on nights with an episode of 4 hours or more, −6.59 (−11.14 to −2.04) and +5.90 (2.33 to 9.47).

**Windows before sleep onset.** In low near-infrared homes, the 3-hour window gave −10.17 minutes per 5 points against −10.19 for dusk to midnight in the same homes (ratio 1.00, 0.86 to 1.18), and WASO +6.34 against +5.85 (1.08, 0.88 to 1.59). The 2-hour window gave −12.32 against −11.41 (1.08, 0.92 to 1.31) and +6.73 against +6.62 (1.02, 0.74 to 1.46). In all homes, the 3-hour window gave −7.32 (−11.95 to −2.69) and +5.03 (1.42 to 8.64), 0.90 and 0.92 of the dusk-to-midnight slopes in the same homes. A stable household trait would give near-identical windows whatever the mechanism, so this check validates the exposure, not a pre-sleep mechanism. In bedroom sensors, adding light while scored asleep kept 0.99 (total sleep) and 0.93 (WASO) of the 2-hour window's slope. The planned rule for light while asleep could not be applied, because the bedroom WASO slope's CI included 0.

**Within homes.** If the across-home association acted on the same night, the within-home total-sleep slope expected under a single step at 12.6% was −6.03 minutes per 5 points (−5.82 under the fifth curve and −6.75 under a spline). The observed slope, +3.87 (95% CI −0.65 to 8.39), excludes even half of it, if nightly deviations are measured reliably (home bootstrap with the step refitted: expected −6.80, observed minus expected +10.67, 4.93 to 16.43). Classical error in the nightly deviations would shrink the observed slope toward zero, but a true effect of half the expected size (−3.0 minutes) would be compatible with this CI only if their reliability were below about 0.22. For WASO, the observed +1.59 (−1.51 to 4.69) could not be told apart from the +3.53 expected under the single step (home bootstrap: expected +3.81, difference −2.22, −6.48 to 1.80). The sign of the within-home total-sleep slope has a simple explanation: on bluer-than-usual evenings the sleep period was longer (+5.46 minutes per 5 points; 0.45 to 10.46; within minus between +8.39, 1.52 to 15.26) with WASO unchanged, in keeping with the earlier onset on those evenings. The positive slope reflects when people went to bed, not less wake. In the 358 homes with nights on both sides of 12.6%, nights above the cut were not followed by a same-night shortening of 10 minutes or more (total sleep +1.12, 95% CI −7.85 to 10.09, 90% CI −6.41 to 8.64; WASO +1.10, 95% CI −4.91 to 7.11). However, misclassification near the cut shrinks this contrast: under the step, it would be about −20 minutes with perfectly measured nights, −11 at a nightly reliability of 0.7 and −7.5 at 0.5. The test therefore excludes the full step, but excludes half of it only if reliability is 0.7 or more. In home fifths 4 and 5, the within-home slope was +4.57 for total sleep (90% CI −0.65 to 9.80) and −0.11 for WASO (95% CI −4.58 to 4.36). With the designated window (2 hours before each night's onset), the within-home slope was +0.34 for total sleep (95% CI −3.57 to 4.24; 90% CI −2.94 to 3.61) and −1.86 for WASO (95% CI −4.74 to 1.02); with the co-primary window (2 hours before the home's usual onset), it was +2.69 (90% CI −0.60 to 5.98) and +1.35 (95% CI −1.63 to 4.32). Diagnostic variants of the designated model gave total-sleep slopes from +0.13 to +2.53. Wake in the first 90 minutes after onset, a descriptive outcome, showed no within-home association (+0.06 minutes per 5 points, −0.72 to 0.85; designated window +0.17, −0.62 to 0.96). Nightly deviations had heavy tails (excess kurtosis 37), and 42% of the nights at least 1 SD from a home's usual level came from the tenth of homes with the most variable light. With deviations winsorized at 2 SD, the within-home slopes were +4.86 minutes for total sleep (−1.35 to 11.07) and +3.55 for WASO (−0.88 to 7.98); on evenings with at least 60 lit minutes, +3.37 (−2.08 to 8.82) and +1.96 (−1.49 to 5.42). In two one-sided tests of the WASO slope, a same-night change of 5 minutes or more was excluded (p = 0.015), but one of half the between-home slope (2.59 minutes) was not (p = 0.26); both margins were chosen after the results.

Large night-to-night changes in the windows before onset went with shorter sleep in both directions (amendment 3, Table 3D by window). In the designated window, nights at least 2.6 points (1 SD) bluer than the home's usual level had 10.39 minutes less sleep (−21.46 to 0.69) and nights at least 2.6 points warmer 4.34 minutes less (−14.74 to 6.06), where the between-home slope predicted −11.07 and +10.26; without the nights of more than 16 hours of sleep, these were −11.86 (−22.26 to −1.47) and −4.47 (−14.85 to 5.90). In the other windows ending at or before onset, bluer nights had 6.92 to 12.93 minutes less sleep (in the window ending 30 minutes before onset, −12.93, −22.93 to −2.94) and warmer nights 3.69 to 10.02 minutes less, and WASO followed neither direction (designated window: −1.60 and −1.09, where the between-home slope predicted +5.48 and −5.08). Shorter sleep after a large change in either direction points to an unusual evening rather than to its color.

**Near-infrared.** On the designated near-infrared-clean exposure, total sleep was −9.17 minutes per 5 points (−15.36 to −2.99) and WASO +5.27 (0.99 to 9.54), each 0.81 of the raw estimate in the same low near-infrared homes (0.50 to 1.26 and 0.44 to 1.57); with fifths re-cut on this exposure, the bluest fifth against the warmest gave −23.21 (−38.15 to −8.27) and +11.06 (−0.36 to 22.48), and the slope within fifths 1 to 4 had a CI including 0 for both outcomes. The leak correction (LED-B1) passed its validation. It moved the all-homes total-sleep slope toward the low near-infrared one (−7.44 to −8.58, against −9.68) but moved WASO away from it (5.97 to 4.71, against 7.03). Its closure for WASO (−1.18) is unstable, because it is a ratio on a gap of 1.06 minutes. With the YAG-type and Figure 16 coefficients (sensitivity analyses), both of which also passed the validation, the all-homes slopes were −8.57 and −7.95 for total sleep (closing 0.50 and 0.23 of the gap) and +4.78 and +4.03 for WASO (closures −1.12 and −1.82). In the same homes, the corrected WASO slope kept 0.70 of the uncorrected one (primary estimand, 3.98 against 5.71), and total sleep kept 1.00 (−7.63 against −7.65). With both shares in one model, total sleep followed the corrected share (−6.55, −13.44 to 0.34, against −4.18 for the raw share) and WASO the raw one (+5.04, −0.34 to 10.42, against +2.27). At the same raw share, near-infrared-rich homes slept 14.32 minutes longer than low near-infrared homes (1.43 to 27.21), as expected if their raw reading overstates their blue light; at the same corrected share, they had 17.81 minutes more WASO (5.52 to 30.10). Within near-infrared-rich homes, the 415-nm share rose 0.111 points per 0.1 rise in the near-infrared ratio (0.070 to 0.151), against about 0.17 to 0.19 expected with the sensor's out-of-band response and 0 without it. Total sleep therefore tracks the visible spectrum, whereas part of the WASO association may reflect either the sensor's response to near-infrared-rich light or other characteristics of homes that use incandescent or halogen lamps.

**Dim samples and screens.** Dim samples did not drive the association. With the designated count floor, total sleep was −8.90 minutes per 5 points (−14.13 to −3.67) and WASO +5.67 (1.78 to 9.57). Intensity weighting on near-infrared-clean samples gave −9.74 (−16.08 to −3.40) and +5.33 (1.05 to 9.60), and the two brighter thirds of evening brightness gave −9.82 (−15.06 to −4.59) and +5.95 (1.55 to 10.36). Screens, however, could not be assessed. The screen index flagged essentially no samples (median flagged share 0 in every room) and failed its validity gate (later evening against earlier, p = 0.712; correlation with the fluctuation index +0.01).

**Shape.** Against the warmest fifth's median, the spline gave +0.6, −1.8, −8.2 and −14.2 minutes of total sleep at the other fifths' medians; within fifths 1 to 4, the slope was −2.96 (−11.89 to 5.98) for total sleep and +2.96 (−3.12 to 9.05) for WASO. By the Akaike information criterion, a single step at 12.6% fit total sleep best (17,299.3 against 17,304.6 for the line and 17,307.4 for the spline), whereas the line fit WASO best (16,278.4 against 16,280.6 for the step and 16,281.7 for the spline). Because linearity was not rejected (nonlinearity p = 0.522 for total sleep and 0.693 for WASO), we describe the association as concentrated in the bluest fifth. The co-primary shape estimand, imputed and fully adjusted, was −14.77 minutes of total sleep for homes above against below 12.6% (−24.41 to −5.12; E-value 1.68, 1.33 for the CI limit) and +8.62 minutes of WASO (1.07 to 16.17; 1.58 and 1.15).

**Selection and other estimators.** Weighting for selection made both slopes larger. Inverse-probability-of-selection weights (largest weight 2.70) gave −7.96 minutes (−12.69 to −3.24) and +6.47 (2.84 to 10.11), 7% and 8% larger than unweighted. However, homes kept dark through the evening cannot be represented by any weight. Among the other estimators, median regression gave −8.34 (−13.93 to −2.76) and +4.94 (1.33 to 8.55), log WASO +5.60% per 5 points (1.34 to 10.04), and usual values weighted by nights −7.51 (−11.96 to −3.07) and +5.66 (2.08 to 9.23). On nightly values, generalized estimating equations with exchangeable correlation within home gave −8.94 (−15.24 to −2.64) and +5.38 (2.26 to 8.51), home-clustered least squares −8.79 (−14.89 to −2.68) and +5.15 (1.97 to 8.33), and the WASO mixed model +5.39 (2.30 to 8.48). Without the nights of more than 16 hours of sleep (below), these two total-sleep estimates were −6.51 (−10.67 to −2.35) and −6.45 (−10.61 to −2.29), and the total-sleep mixed model, whose within-home SD fell from about 7 hours to 1.6 hours, gave −6.51 (−10.65 to −2.38). Adjusting for the oxygen desaturation index left the estimates nearly unchanged in the 1,178 homes with it (−8.50 to −8.28 minutes; +6.12 to +5.90). Excluding the first evening and night after the study visit gave −9.45 minutes (−14.11 to −4.79) and +6.09 (2.27 to 9.90), against −7.72 and +5.57 in the same 1,409 homes. We also ran the designated refits as the primary estimand (imputed, fully adjusted: −5.84, −10.46 to −1.22, and +5.12, 1.66 to 8.58). In the same homes, they kept 1.01 and 1.09 of the published definition's estimand on well-recorded nights, 0.90 and 0.91 in the 3-hour window, 1.18 and 1.02 in the 2-hour window, 0.84 and 0.87 on the near-infrared-clean exposure, 1.00 and 0.70 under the leak correction, 1.04 and 0.89 with the count floor, and 0.90 and 0.89 with intensity weighting.

**Sex and race/ethnicity.** No controlled-tier file with sex, race or ethnicity was available on the analysis computer when these analyses were first run, so none of these entered those models, and a bias analysis stood in for the planned adjustment. The planned adjustment itself, run in December 2026, is in Supplementary Methods 3 and Supplementary Table 13. By the robustness value [35], removing a third of the slope would take a confounder with a partial R² of 0.0264 with both blue share and total sleep (0.0394 to halve it and 0.0772 to remove it), and of 0.0297 for WASO (0.0442 and 0.0865). By the benchmark bound, a confounder as strong as site would remove at most 2% of the total-sleep slope and 8% of the WASO slope (main model), and one as strong as the socioeconomic block would remove at most 17% and 9% (in the main model plus the socioeconomic block, complete cases). No benchmark reaches the strength needed to remove a third. However, site is a weak benchmark for total sleep (partial R² 0.0003 with sleep), so the bias grid, read with external values for group differences in sleep [33], is the more informative guide. Supplementary Table 12 gives the full bias grid. The bluest-fifth contrast for total sleep was largest in Seattle (−24.44, −45.99 to −2.90) and about half that in Birmingham (−10.88, −30.23 to 8.47) and San Diego (−12.96, −35.85 to 9.93). Height, waist and hip circumference, which are in the public tier and differ by sex (US men are about 14 cm taller than women), give a partial check. Height was not associated with blue share (−0.50 cm per 5 points; −1.06 to 0.05): if that difference came only from the mix of men and women, the share of men would differ by −0.04 per 5 points (−0.08 to 0.00), below the smallest column of the bias grid and in the direction that would bias the slope toward zero, because taller participants slept less (−6.6 minutes per 14 cm; −12.3 to −0.9). Adding height left the slopes unchanged (−7.5 and +5.8 in the 1,500 homes with all measures, against −7.3 and +5.9); adding height, waist, hip and BMI kept 0.89 of each. Height also differs by ancestry and age, so this is a guide, not an adjustment, and it says nothing about race or ethnicity.

*Nights of more than 16 hours of sleep.*

**The nights.** Of the 19,249 nights with Garmin sleep, 22 (from 22 people) had more than 16 hours of total sleep, 11 of them in 11 of the 1,512 analyzed homes; a further 54 nights had a sleep period over 16 hours but less sleep. Nearly all of the 22 included an hour or more scored asleep between 10:00 and 18:00 local time. No sign of a recording or export error was found in as many as half of them: a sleep period over 24 hours, a single stage record over 4 hours, sessions joined across a gap of more than 30 minutes, a second time-zone offset, a record ending before it started and overlap with another night were each found in fewer than 11. Under a rule dated before the run (8 November 2026), every analysis, including those of amendment 3, was rerun without these nights. Fewer than 11 homes fell below 3 nights, and fewer than 11 homes' usual total sleep or WASO moved by more than half a minute.

**Without them.** Per 5 points of blue share, total sleep was −7.51 minutes (−12.12 to −2.89) and WASO +6.08 (2.53 to 9.63), against −7.44 and +5.97 with every night. The primary estimand was −5.86 (−10.45 to −1.28) and +5.25 (1.78 to 8.73), against −5.84 and +5.12; the co-primary shape estimand −14.81 (−24.35 to −5.26), against −14.77; and the bluest fifth against the warmest −16.59 (−28.45 to −4.73) and +10.58 (1.39 to 19.77), against −15.84 and +10.60. Every within-home test kept its verdict. The dusk-to-midnight slope was +3.58 (95% CI −0.90 to 8.05), against +3.87, and still excluded half the slope expected under a single step; its 90% CI, 0.08 to 7.66 with every night, was −0.18 to 7.33, and no conclusion rests on a positive slope. Nights above 12.6% gave the same +1.12 (90% CI −6.41 to 8.64), the slope in home fifths 4 and 5 was +4.55 (90% CI −0.68 to 9.77), and the designated and co-primary windows gave +0.07 and +2.49 (90% CIs −3.17 to 3.31 and −0.84 to 5.81), against +0.34 and +2.69. The nightly-value estimators of total sleep moved toward the home-level estimate, and the mixed model became estimable (Selection and other estimators, above). The within-person heart-rate model over all nights also changed: a night with 30 more minutes of WASO had a lowest heart rate 0.39 bpm higher over asleep minutes (0.36 to 0.43) and 0.34 bpm higher over the whole period (0.31 to 0.38), against 0.23 and 0.19 with every night. These values are close to those on nights meeting the coverage rule (0.41 and 0.36, unchanged), so the weaker all-nights estimate came mostly from these few nights. Every other estimate in the paper moved by less than half its standard error, and some 95% CIs with a limit near 0 changed side on moves of 0.3 standard errors or less; among those quoted in the paper were the WASO slope in the dimmest brightness third (+5.9, 0.1 to 11.7, against +5.8, −0.01 to 11.5) and the retention-weighted total-sleep slope on well-recorded nights (−6.00, −12.69 to 0.69, against −6.62, −12.97 to −0.27). Of the amendment 3 decision rules, one verdict changed: the designated near-infrared-clean exposure kept 0.80 of the total-sleep estimate in the same homes (0.81 with every night), just below the 0.8 that its rule calls supportive, so the verdict moved from supportive to in between; the paper already reports the clean estimates beside the main ones with their CIs, as both verdicts require. No conclusion changed. Two sets of estimates did not meet the rule's definition of unchanged (the nightly-value estimators of total sleep and the all-nights heart-rate row), and the rule did not provide for estimates that change without changing a conclusion. We therefore show both values where these estimates are reported (Table 4A and Selection and other estimators, above), report the total-sleep mixed model from this run, as the rule provides, and otherwise keep the version e10 and amendment 3 estimates, which include every night, as the analysis plan specified. Leaving out instead every night whose sleep period exceeded 16 hours (54 nights, 23 of them in Table 3A's frame) changed no estimate of Tables 2, 3A, 3D or 4A's coverage-rule rows by more than a third of a standard error; the all-nights heart-rate row became +0.40 and +0.35 bpm, and the nightly total-sleep estimators −6.16 (least squares), −6.13 (generalized estimating equations) and −6.12 (mixed model; within-home SD 1.6 hours). A stricter rule (sleep period up to 12 hours; 2.4% of nights left out) gave −8.0 and +6.1 minutes per 5 points between homes and a within-home total-sleep slope of +2.07 (−2.12 to 6.27).

**Supplementary Discussion.**

*Is the eye involved?*

The tests associated to the eye were weak or contradictory. Brightness and duration did not modify the slopes, which gives no support to a melanopic dose effect but cannot exclude one. A room sensor measures the color of light far better than the amount reaching the eye, and this biases brightness tests toward the null. The total-sleep slope also steepened across brightness thirds, although the interaction's CI included zero (−5.5 minutes per 10-fold brighter; −12.3 to 1.3), and the dimmest homes could not test brightness, because their blue signal sat only a few quantization steps above zero.

The cataract prediction also failed, but the AI-READI item asks whether cataract was ever diagnosed, so it includes people with lens implants. Implants transmit more short-wavelength light than an aged natural lens [32,42]. A larger slope in this mixed group is therefore what implants would produce, and equally what confounding by age and health would produce. The contrast-sensitivity proxy, designed to separate likely operated from unoperated eyes, pointed the same way: the slope was steepest in the lower half. Both lens results thus run opposite to optical filtering, but neither test can discriminate. We tested one alternative explanation: a vision pathway, in which people with poorer vision choose cooler bulbs. Poorer mesopic contrast sensitivity showed a slightly higher blue share, but vision was unrelated to sleep and did not change the slope.

The lens results could also have fit a long-wavelength mechanism, because a cataract filters short wavelengths far more than long ones. The red-versus-blue test argues against this mechanism: with both shares in one model, blue share kept its association and red share lost it. Because the shares are compositional, this result means that the association follows the blue end of the sensor signal, not that red light is inert. Blue share may mark how households light their evenings rather than measure a retinal dose.

A second eye test, added after the cataract result, points weakly the other way. Glaucoma damages the melanopsin-containing ganglion cells, and among the 148 people reporting it, the slope fell to −3.1 minutes, compared with +7.1 in the rest. This is in the predicted direction, but the CI for the difference ran from −26 to +6 minutes. At this prevalence, the test cannot separate a real loss of the association from noise, so this remains a question for the larger release.

*Sleep regularity.*

Sleep regularity shows the same pattern from a different angle: the index fell with blue share but not with brightness or the near-infrared ratio, so the association again follows spectrum rather than amount. Regularity is also a health-relevant outcome: lower regularity predicts mortality in UK Biobank [43] and metabolic abnormalities in the Multi-Ethnic Study of Atherosclerosis (MESA) [44]. However, the association is small, was seen before it was planned and could not be assigned to one end of the spectrum. Its direction is also uncertain: in MESA, light during sleep and irregular sleep timing each predicted the other [45]. Regularity and WASO also share measurement, because wake inside the sleep period is what makes nights differ, so the index cannot serve as a clean mediator. We report it as a lead for the confirmation plan, not as a finding.

*Measuring light at home.*

Low-cost multispectral sensors can map home lighting at scale, but their counts need interpretation. In simulations from the manufacturer's response curves (Supplementary Methods 1), blue share tracks the color temperature of white LED light, though only roughly. The fifths’ medians run from about 2,100–2,500 K to 4,000–5,400 K, and a 5-point step near the cohort median corresponds to about 2,770–3,350 K against 3,750–4,940 K for light at the sensor, with 32% to 46% more melanopic radiance per photopic lux for blue-pumped phosphor LEDs. The same curves also show response beyond 720 nm in all eight visible channels, largest at 415 to 480 nm; if this is accurate, incandescent and halogen light would read about 11% to 13%, like a cool-white LED. The near-infrared-rich homes' raised short-wavelength shares support this response. Within those homes, their 415-nm share rose with the near-infrared ratio, though by less than the curves predict (0.11 against 0.17 to 0.19 points per 0.1). The designated near-infrared-clean estimates avoid it, and a halogen lamp on the bench, with and without a near-infrared-cut filter, would settle it.

Summed counts are not photometric: incandescent light would give two to three times the counts per lux of LED light, so brightness at the sensor is not illuminance. Clustering on device and comparing homes within a device left the estimates unchanged; both twilight windows left total sleep unchanged but lowered the WASO estimate by 15% and 36%. In dim homes, the channels approach their quantization limit. Approximate melanopic equivalent daylight illuminance could be estimated from nominal curves with stated uncertainty, but per-device calibration and an eye-level comparison should come first [5].

*Comparison with other studies.*

An earlier wearable spectral study points the other way. Using a spectrophotometer worn on the chest in line with gaze, Cain et al. found that evenings brighter in melanopic light than a person's usual level brought more wakefulness in the first 90 minutes after bedtime, whereas a person's average level did not [15]. Two differences may explain the contrast. A fixed room sensor records the room, not the person, so its night-to-night deviations carry more noise than a wearable's, and acute effects are harder to see. Their outcome was wakefulness just after bedtime, ours wakefulness across the whole night. The designs are complementary: theirs is better placed to detect acute effects, and ours to compare homes.

Our study adds evening spectrum at large scale, with about 25 times as many homes as earlier wearable spectral studies [15,17]. Three features set it apart from the satellite and lux-meter literature [7-13]. The sensor sat in a frequently used room chosen by the participant, rather than over the neighborhood. It recorded eight visible channels every 5 seconds, so color could be compared with amount. In exploratory comparisons, brightness, lit minutes and the near-infrared ratio were all unrelated to sleep, although a room sensor measures color far better than the amount of light reaching the eye. And the light varied from night to night within each home, which allowed tests of timing that a fixed area exposure cannot support. However, those tests were defined after the main association was seen, and a room sensor's night-to-night deviations carry noise that pulls within-home slopes toward zero. For total sleep, the within-home tests showed no same-night association (+3.9 minutes per 5 points; 95% CI −0.6 to 8.4). The lag and brightness tests were too imprecise to say more, and laboratory studies predict effects on sleep latency and early-night sleep rather than on whole-night sleep [2]. The association is also modest: 6 to 7 minutes of sleep per 5 points of blue share after adjustment (15 minutes above the bluest-fifth cut, imputed and fully adjusted). Moreover, cross-sectional data cannot establish a cause. Wearable studies [15,16,21] and the TWLITE home program [18,19] can do what our design cannot: measure light nearer the eye or change it directly.

**Supplementary Methods 3. Sex and race/ethnicity (amendment 4).** This section reports the analyses with sex and race/ethnicity, whose estimates the main text now reports as primary. Supplementary Tables 1 to 12, Supplementary Methods 1 and 2, the Supplementary Results and the Supplementary Discussion report the analyses as first submitted, without these variables, so their 'main model' is the model without them. Supplementary Table 15 gives every number that the main text quotes, both ways.

**Why and when.** Sleep Health's editor-in-chief declined to send the first submission for review without individual-level demographic variables and offered to re-evaluate the paper with them (decision of 24 November 2026). Sex and race/ethnicity are held in AI-READI's controlled-access tier, which Oregon Health & Science University (OHSU) received on 3 December 2026 under a data use agreement with Washington University in St. Louis. An amendment dated 3 December 2026, before these files were linked to any light, sleep or heart-rate data, fixed the definitions below, the code that would run them, identified by SHA-256 sums, and the estimates to be reported. The amendment and the code are available from the corresponding author on request.

**What was already planned.** The analysis plan frozen on 8 October 2026 named sex as a sensitivity adjustment once the controlled tier was available. Amendment 3 (plan G, 2 November 2026) specified, for when the data arrived, the main, low near-infrared, imputed, bluest-fifth and Table 3A between-home estimates without and with sex and race/ethnicity in the same homes, Table 1 by sex and by race/ethnicity, slopes by race/ethnicity group, the sex interaction, sex in the cardiac models and adjustment within site. It set two rules for the change in the ten designated estimates. By the first, a change under 15% is supportive, 15% to 33% in between, and 33% or more unfavorable. By the second, a change under 25%, with the main model's 95% CI still excluding zero, is supportive, and a change of 50% or more unfavorable. Amendment 4 made the estimates with sex and race/ethnicity primary whatever the verdict, and tied the description to the verdict: a supportive change is reported in the text, an in-between change puts both estimates side by side, and an unfavorable change is stated in the Abstract.

**Definitions.** Sex was sex assigned at birth (female or male), and intersex, other and prefer-not-to-say answers counted as missing. Race/ethnicity was Hispanic, of any race, when any yes box of the Hispanic, Latina/x or Spanish origin question was checked. Otherwise it was the one race group checked, or more than one race when two or more were checked, and a blank or prefer-not-to-say answer to the Hispanic origin question left the person classed by race. Middle Eastern and North African counted as one group. Other race, ethnicity or origin, and any group with fewer than 30 people in AI-READI's year 4 file, formed a pooled group, other or more than one. A race answer of prefer not to say alone was missing, and the follow-up question asking people who checked two or more races to choose one was not used. The coding followed AI-READI's data dictionary of 3 November 2026 and was held in a mapping file. In the 1,512 homes, sex was recorded for all and race/ethnicity for all but fewer than 11 homes, which were left out of fitted models and kept, as unknown, in the imputations. Counts in the paper are those of the full samples.

**Models.** Sex and race/ethnicity entered every model that holds person-level covariates, as indicator variables: the main model and every model built on it, and the cardiac, night-level, device, specification and selection models and the imputations. Within-home terms compare a home with itself, so these variables did not enter them, and within-home estimates changed only through the fewer than 11 homes left out (total sleep +3.87 minutes per 5 points without and +3.86 with them). The separate sex-only analysis of the frozen plan was not run, because these models contain it. The controlled tier's medication file listed medications for fewer than 11 of the 1,512 participants, so medications, including beta-blockers, could not be analyzed.

**Where the analyses ran.** The steps that read the public release ran on the authors' computer, and only the tables that the models read were copied to OHSU storage, with a manifest of SHA-256 sums that the second stage checked before running. Sex and race/ethnicity were linked to these tables only on OHSU's secure system, and only group summaries left it, with counts under 11 hidden and every count within 10 of a count already printed shown as a bound, so that no small group can be found by subtraction. Run there without sex and race/ethnicity, the code reproduced every previously submitted estimate exactly, and the figure data byte for byte. The analyses with sex and race/ethnicity ran only on that system and, unlike the amendment 3 analyses, were not reproduced on a second computer.

**Changes after the amendment was dated.** Two changes were made, and neither altered a definition, model or estimate. First, the mapping file named the controlled-tier file by a pattern that matched no delivered file name, so the exact name was entered before the first run, as the amendment allows. Second, the first run, on 3 December 2026, printed infinite confidence limits in 34 output rows from models with race/ethnicity, because a home with a leverage of 1, to numerical precision, makes the HC3 standard error undefined. After these outputs were seen, the code was changed to give such a home zero weight in the HC3 variance. This leaves every coefficient unchanged and gives the HC3 error that the model would have without that home. Every step was then run again on 4 December 2026. The two runs gave the same estimates. They differed in the formerly infinite limits and in the p values, E-values and multiple-testing adjustments computed from them, in how some home counts are shown as bounds, and in the optimizer messages of one mixed model, whose estimates were the same. One decision-rule verdict changed with the limits: the rule on dim samples and screens read unfavorable in the first run, because it counted a CI with an infinite limit as including zero, and supportive in the second. Every estimate with sex and race/ethnicity in the paper comes from the second run (Supplementary Table 6).

**Verdicts.** The ten designated estimates kept 0.81 to 0.93 of their values without sex and race/ethnicity, changes of 7% to 19% (Supplementary Table 13), and the main model's 95% CI still excluded zero. The amendment did not say which rule governs when the two disagree, and we followed the stricter. By the first rule the change was in between, because three changes fell between 15% and 33%: the bluest-fifth contrasts (15% for total sleep and 19% for WASO, whose CI then included zero) and the Table 3A between-home WASO term (16%). By the second rule it was supportive. Following the stricter verdict, the main text reports the estimates with sex and race/ethnicity with those without them beside them, including the three in the in-between zone (Results, Table 2 and Table 3A). Adjusting race/ethnicity within site kept 0.99 and 1.00 of the two slopes. Adding sex moved the across-person cardiac estimates toward zero (lowest sleeping heart rate +0.34 and +0.26 bpm per 5 points without and with it), with CIs including zero both ways (Supplementary Table 13).

**Amendment 3 rules read again.** Every amendment 3 decision rule was read again in the run with sex and race/ethnicity. Five verdicts, in three analyses, differed from the run without them, and every other verdict, including every test of the within-home slope of total sleep, was the same. Outcome validity: the adjusted bluest-fifth WASO contrast had a CI including zero, so the share of it carried by unrecorded time could not be defined. The two rules on that share therefore read in between and not met, and the overall reading became in between, which asks the text to lead with the bounds and the well-recorded estimates. For the per-5-point slope, unrecorded time carried none of the association (share 0.00, −0.01 to 0.01), and counting it as sleep kept 1.00 of both slopes. Same-night contrast: nights above against below 12.6% gave +1.12 minutes (95% CI −7.85 to 10.09), which includes −7.68, half the adjusted bluest-fifth contrast against fifths 1 to 4. The rule that this CI exclude that value therefore became inconclusive, and the main text says so. The rule that its 90% CI exclude −10 minutes was still met. Near-infrared-clean exposure: total sleep kept 0.79 of the estimate in the same low near-infrared homes (0.81 without sex and race/ethnicity), so the rule with a supportive threshold of 0.80 became in between, and the clean estimates stand beside the main ones with their CIs. The other rule for this exposure was unfavorable in both runs, because the re-cut bluest-fifth contrast had a CI including zero, and the text attributes part of the WASO association to near-infrared-rich lighting.

**Race/ethnicity groups.** Plan G specified slopes within race/ethnicity groups of 60 or more homes, fitted separately in each group, but no test of whether they differ. After the group slopes were seen, a further script (run on 4 December 2026 on OHSU's system, after reproducing the published estimates exactly) tested it in two ways, both exploratory: the blue share × race/ethnicity terms in the main model with sex and race/ethnicity (joint Wald test with HC3 errors of the Asian, Black and Hispanic terms against White, 3 degrees of freedom), and Cochran's Q across separate models in each group, now with sex. For total sleep, p was 0.08 and 0.02 (I² 69%), and for WASO 0.85 and 0.76. In low near-infrared homes, the total-sleep p values were 0.32 and 0.17 (I² 41%). Near-infrared-rich homes were about as common in each group, and odds adjusted for site, age, sex and season did not differ from White participants' (Supplementary Table 13). The Hispanic share is not shown, because with the published counts it would let the near-infrared-rich homes outside the four groups be counted. Cochran's Q computed from plan G's printed group slopes, which do not include sex, gave p = 0.033 for total sleep and 0.75 for WASO. The minimum detectable difference in slope between men and women was about 13 minutes for total sleep and 10 minutes for WASO (2.8 standard errors), larger than the main slopes.

**Robustness values.** The same script computed Cinelli and Hazlett's robustness values in the main model with sex and race/ethnicity [35]. Removing a third of the estimate would need an unmeasured confounder with a partial R² of 0.024 (total sleep) or 0.026 (WASO) with both blue share and sleep. A confounder as strongly related to both as sex and race/ethnicity together could remove at most 0.33 of the total-sleep estimate and 0.16 of the WASO estimate, and one as strong as the socioeconomic block, in the fully adjusted model, 0.15 and 0.08 (Supplementary Table 13).

**Supplementary Table 13.** Sex and race/ethnicity: plan G of amendment 3, read on the controlled-access data. Estimates with 95% CIs, per 5 points of blue share unless stated. In A, the estimates without the two variables use the same homes as those with them (fewer than 11 homes without recorded race/ethnicity are left out of both), except the imputed rows, which use all 1,512 homes, with unknown race/ethnicity as a category, and compare with the imputed estimate as first submitted. The share kept is the estimate with the two variables over the estimate without them, computed before rounding. Slopes within race/ethnicity groups are shown for groups of 60 or more homes. Values are given to two decimals as the code printed them. The imputed WASO estimate with sex and race/ethnicity, 4.750 to three decimals with a CI of 1.288 to 8.211, is centered at 4.7495, so the main text gives 4.7. C adds sex alone to the cardiac model as first submitted, with robust CIs. Table 4C of the main text adds sex and race/ethnicity, with bootstrap CIs. D to F come from a script added after plan G's results were seen (Supplementary Methods 3). In D, the interaction model is the main model with sex and race/ethnicity plus blue share × race/ethnicity (more than one race and other pooled as a fifth level), and its group slopes are blue share plus each group's term. Home counts in low near-infrared homes are not shown. In E, shares are of homes with usual sleep, in whole percent. The Hispanic share, and the estimates that would reveal it, are suppressed, because with the published counts they would let the near-infrared-rich homes outside the four groups be counted. Odds ratios are adjusted for site, age, sex and season. In F, the share removed is the most that a confounder as strong as the benchmark, with both blue share and sleep, could remove (Cinelli and Hazlett, with kd = ky = 1).

**A. Designated estimates (plan G).**

| Designated estimate, minutes | Without sex and race/ethnicity | With sex and race/ethnicity | Share kept |
| --- | --- | --- | --- |
| Total sleep, per 5 points, all homes | −7.44 (−12.08 to −2.79) | −6.54 (−11.08 to −2.01) | 0.88 |
| Total sleep, per 5 points, low near-infrared homes | −9.66 (−14.88 to −4.45) | −8.83 (−13.91 to −3.76) | 0.91 |
| Total sleep, bluest against lowest fifth | −15.82 (−27.75 to −3.88) | −13.42 (−25.06 to −1.78) | 0.85 |
| Total sleep, imputed, fully adjusted | −5.84 (−10.46 to −1.22) | −5.42 (−9.97 to −0.87) | 0.93 |
| Total sleep, between-home term of Table 3A | −8.10 (−12.86 to −3.33) | −7.12 (−11.77 to −2.47) | 0.88 |
| WASO, per 5 points, all homes | +5.96 (2.41 to 9.50) | +5.28 (1.77 to 8.79) | 0.89 |
| WASO, per 5 points, low near-infrared homes | +7.01 (2.94 to 11.08) | +6.38 (2.36 to 10.40) | 0.91 |
| WASO, bluest against lowest fifth | +10.57 (1.40 to 19.75) | +8.61 (−0.57 to 17.80) | 0.81 |
| WASO, imputed, fully adjusted | +5.12 (1.66 to 8.58) | +4.75 (1.29 to 8.21) | 0.93 |
| WASO, between-home term of Table 3A | +5.16 (1.56 to 8.76) | +4.34 (0.82 to 7.87) | 0.84 |

**B. Sex interaction and adjustment within site (models with sex and race/ethnicity), and slopes within race/ethnicity groups as plan G specified them (separate models without sex).**

| Analysis, per 5 points, minutes | Total sleep | WASO |
| --- | --- | --- |
| Difference in slope, men minus women (interaction) | −0.74 (−10.10 to 8.61) | +0.24 (−6.72 to 7.20) |
| With sex, and race/ethnicity allowed to differ by site | −6.47 (−11.04 to −1.89) | +5.26 (1.72 to 8.81) |
| Within White participants | −13.00 (−20.66 to −5.34) | +7.72 (1.90 to 13.55) |
| Within Asian participants | +3.83 (−6.32 to 13.98) | +1.83 (−6.91 to 10.57) |
| Within Black participants | +0.44 (−9.30 to 10.18) | +5.36 (−2.23 to 12.94) |
| Within Hispanic participants (any race) | −9.92 (−23.49 to 3.66) | +5.44 (−2.52 to 13.40) |

**C. Across-person cardiac models, without and with sex (main-run covariates).**

| Cardiac marker per 5 points of blue share, bpm | Without sex | With sex |
| --- | --- | --- |
| Lowest sleeping heart rate, asleep minutes | +0.34 (−0.23 to 0.91) | +0.26 (−0.31 to 0.84) |
| Mean heart rate, asleep minutes | +0.42 (−0.18 to 1.02) | +0.33 (−0.27 to 0.93) |

**D. Slopes by race/ethnicity and tests of whether they differ (exploratory, run 4 December 2026).**

| Slope per 5 points of blue share, minutes | Total sleep | WASO |
| --- | --- | --- |
| Interaction model, all homes: White | −12.08 (−19.27 to −4.89) | +7.03 (1.42 to 12.64) |
| Interaction model, all homes: Asian | +0.26 (−9.31 to 9.82) | +3.28 (−5.38 to 11.93) |
| Interaction model, all homes: Black | +0.90 (−8.92 to 10.71) | +6.34 (−1.10 to 13.78) |
| Interaction model, all homes: Hispanic (any race) | −9.91 (−20.96 to 1.14) | +3.72 (−3.79 to 11.22) |
| Joint test of the Asian, Black and Hispanic terms, all homes: chi-square (3 df); p | 6.79; p = 0.079 | 0.81; p = 0.846 |
| Interaction model, low near-infrared homes: White | −13.50 (−21.98 to −5.03) | +7.83 (1.10 to 14.56) |
| Interaction model, low near-infrared homes: Asian | −5.32 (−14.85 to 4.20) | +3.09 (−6.88 to 13.05) |
| Interaction model, low near-infrared homes: Black | −1.37 (−12.64 to 9.89) | +8.94 (0.56 to 17.31) |
| Interaction model, low near-infrared homes: Hispanic (any race) | −11.19 (−23.07 to 0.69) | +5.13 (−3.08 to 13.35) |
| Joint test of the Asian, Black and Hispanic terms, low near-infrared homes: chi-square (3 df); p | 3.50; p = 0.321 | 1.04; p = 0.790 |
| Separate models with sex, all homes: White | −14.26 (−21.75 to −6.78) | +7.55 (1.72 to 13.38) |
| Separate models with sex, all homes: Asian | +2.90 (−7.08 to 12.89) | +1.80 (−6.95 to 10.54) |
| Separate models with sex, all homes: Black | +0.58 (−9.31 to 10.47) | +5.82 (−1.99 to 13.64) |
| Separate models with sex, all homes: Hispanic (any race) | −10.33 (−23.73 to 3.07) | +5.55 (−2.40 to 13.50) |
| Cochran's Q across the four groups, all homes: Q (3 df); p; I² | 9.82; p = 0.020; 69% | 1.15; p = 0.764; 0% |
| Separate models with sex, low near-infrared homes: White | −16.02 (−25.36 to −6.68) | +8.64 (1.23 to 16.05) |
| Separate models with sex, low near-infrared homes: Asian | −2.45 (−12.62 to 7.71) | +1.30 (−8.83 to 11.44) |
| Separate models with sex, low near-infrared homes: Black | −1.85 (−13.50 to 9.81) | +8.27 (−0.60 to 17.15) |
| Separate models with sex, low near-infrared homes: Hispanic (any race) | −9.12 (−23.06 to 4.82) | +6.51 (−2.20 to 15.23) |
| Cochran's Q across the four groups, low near-infrared homes: Q (3 df); p; I² | 5.07; p = 0.166; 41% | 1.48; p = 0.688; 0% |

**E. Near-infrared-rich homes by race/ethnicity and by site (exploratory).**

| Group | Homes | Near-infrared-rich, % | Median blue share, %, low near-infrared homes | Median blue share, %, near-infrared-rich homes | Adjusted odds ratio (95% CI) |
| --- | --- | --- | --- | --- | --- |
| White | 561 | 16 | 7.7 | 12.1 | 1 (reference) |
| Asian | 326 | 13 | 7.5 | 11.8 | 0.90 (0.58 to 1.42) |
| Black | 321 | 17 | 8.2 | 12.8 | 1.12 (0.76 to 1.65) |
| Hispanic (any race) | 267 | suppressed | 7.7 | suppressed | suppressed |
| Birmingham (all groups) |  | 17 |  |  |  |
| San Diego (all groups) |  | 10 |  |  |  |
| Seattle (all groups) |  | 16 |  |  |  |

**F. Robustness values and benchmarks, models with sex and race/ethnicity (exploratory).**

| Quantity | Total sleep | WASO |
| --- | --- | --- |
| Robustness value, remove a third (main model) | 0.024 | 0.026 |
| Robustness value, halve (main model) | 0.036 | 0.039 |
| Robustness value, 95% CI reaches 0, HC3 errors (main model) | 0.022 | 0.025 |
| Benchmark site (main model): partial R² with blue share, with sleep; share removed | 0.010, 0.001; 0.04 | 0.010, 0.007; 0.10 |
| Benchmark sex (main model): partial R² with blue share, with sleep; share removed | 0.001, 0.020; 0.05 | 0.001, 0.001; 0.01 |
| Benchmark race/ethnicity (main model): partial R² with blue share, with sleep; share removed | 0.009, 0.036; 0.26 | 0.009, 0.014; 0.14 |
| Benchmark sex and race/ethnicity (main model): partial R² with blue share, with sleep; share removed | 0.010, 0.051; 0.33 | 0.010, 0.015; 0.16 |
| Robustness value, remove a third (fully adjusted, complete cases) | 0.024 | 0.027 |
| Robustness value, halve (fully adjusted, complete cases) | 0.036 | 0.040 |
| Robustness value, 95% CI reaches 0, HC3 errors (fully adjusted, complete cases) | 0.014 | 0.021 |
| Benchmark site (fully adjusted, complete cases): partial R² with blue share, with sleep; share removed | 0.006, 0.001; 0.02 | 0.006, 0.015; 0.12 |
| Benchmark sex (fully adjusted, complete cases): partial R² with blue share, with sleep; share removed | 0.002, 0.023; 0.09 | 0.002, 0.003; 0.03 |
| Benchmark race/ethnicity (fully adjusted, complete cases): partial R² with blue share, with sleep; share removed | 0.009, 0.033; 0.24 | 0.009, 0.012; 0.13 |
| Benchmark sex and race/ethnicity (fully adjusted, complete cases): partial R² with blue share, with sleep; share removed | 0.011, 0.051; 0.34 | 0.011, 0.015; 0.16 |
| Benchmark socioeconomic block (fully adjusted, complete cases): partial R² with blue share, with sleep; share removed | 0.008, 0.014; 0.15 | 0.008, 0.006; 0.08 |

**Supplementary Table 14.** Characteristics and usual sleep by sex and by race/ethnicity (medians). More than one race, other and unrecorded race/ethnicity are not shown separately, and the share of each group at each site is not shown, so that no group of fewer than 11 homes can be recovered or confined to a narrow range. Table 1 gives the combined count of the groups not shown.

| Characteristic (median) | Female | Male | White | Asian | Black | Hispanic (any race) |
| --- | --- | --- | --- | --- | --- | --- |
| Homes | 894 | 618 | 561 | 326 | 321 | 267 |
| Age, years | 59 | 64 | 65 | 59 | 59 | 57 |
| Blue share, % | 8.3 | 8.2 | 8.2 | 7.9 | 8.9 | 8.2 |
| Usual total sleep, hours | 6.10 | 5.77 | 6.27 | 5.96 | 5.40 | 5.92 |
| Usual WASO, minutes | 84 | 83 | 80 | 79 | 94 | 84 |

**Supplementary Table 15.** Every number that the main text quotes, without and with sex and race/ethnicity, with 95% CIs where an interval applies. Values without sex and race/ethnicity are those of the first submission (in A to C, as printed in its Table 2), and the run of 4 December 2026 reproduced them. (A to C) Every row of Table 2, by outcome. The main text's Table 2 shows the estimates with sex and race/ethnicity and brackets the point estimates without them. The imputed efficiency estimate was not run for the first submission. Without sex and race/ethnicity it was −1.1 (−1.8 to −0.5) in the run of 4 December 2026, the bracketed value in Table 2. (D) Each fifth of blue share against the lowest. (E) Every estimate plotted in Figures 3 and 4. (F) The other numbers quoted in the main text: first the 26 that the analysis code checks against the manuscript (point estimates), then the rest, read from the outputs of both runs.

**A. Table 2, total sleep.**

| Table 2 row | Without sex and race/ethnicity, minutes | With sex and race/ethnicity, minutes |
| --- | --- | --- |
| All homes | −7.4 (−12.1 to −2.8) | −6.5 (−11.1 to −2.0) |
| All homes, red-to-blue | +7.7 (2.7 to 12.6) | +6.8 (2.0 to 11.7) |
| Low near-infrared homes | −9.7 (−14.9 to −4.5) | −8.8 (−13.9 to −3.8) |
| Low near-infrared homes, red-to-blue | +9.2 (4.0 to 14.5) | +8.6 (3.4 to 13.7) |
| Homes with near-infrared-clean samples (designated; amendment 3) | −9.2 (−15.4 to −3.0) | −8.6 (−15.1 to −2.0) |
| All homes, + overnight room temperature | −6.8 (−11.4 to −2.2) | −6.2 (−10.8 to −1.7) |
| Homes with every covariate, main-model covariates | −8.8 (−14.7 to −2.9) | −7.8 (−13.6 to −2.0) |
| + socioeconomic position and housing | −8.2 (−14.2 to −2.2) | −7.4 (−13.3 to −1.5) |
| + vision | −8.2 (−14.2 to −2.2) | −7.4 (−13.4 to −1.5) |
| + BMI and HbA1c | −7.5 (−13.3 to −1.6) | −6.9 (−12.7 to −1.0) |
| + smoking, alcohol, sleeping pills (fully adjusted) | −7.2 (−13.1 to −1.3) | −6.7 (−12.5 to −0.8) |
| + depression score | −7.4 (−13.3 to −1.5) | −6.8 (−12.7 to −1.0) |
| Low near-infrared homes with every covariate, fully adjusted | −9.1 (−16.0 to −2.3) | −8.6 (−15.3 to −1.8) |
| All homes, fully adjusted, multiple imputation | −5.8 (−10.5 to −1.2) | −5.4 (−10.0 to −0.9) |

**B. Table 2, WASO.**

| Table 2 row | Without sex and race/ethnicity, minutes | With sex and race/ethnicity, minutes |
| --- | --- | --- |
| All homes | +6.0 (2.4 to 9.5) | +5.3 (1.8 to 8.8) |
| All homes, red-to-blue | −6.4 (−10.2 to −2.6) | −5.7 (−9.5 to −1.9) |
| Low near-infrared homes | +7.0 (3.0 to 11.1) | +6.4 (2.4 to 10.4) |
| Low near-infrared homes, red-to-blue | −7.0 (−11.1 to −2.9) | −6.4 (−10.5 to −2.3) |
| Homes with near-infrared-clean samples (designated; amendment 3) | +5.3 (1.0 to 9.5) | +5.1 (1.0 to 9.2) |
| All homes, + overnight room temperature | +6.0 (2.4 to 9.5) | +5.3 (1.8 to 8.9) |
| Homes with every covariate, main-model covariates | +6.2 (2.0 to 10.3) | +5.1 (1.0 to 9.3) |
| + socioeconomic position and housing | +6.1 (1.9 to 10.3) | +5.1 (0.9 to 9.3) |
| + vision | +6.0 (1.7 to 10.2) | +5.0 (0.8 to 9.2) |
| + BMI and HbA1c | +5.4 (1.3 to 9.5) | +4.6 (0.5 to 8.7) |
| + smoking, alcohol, sleeping pills (fully adjusted) | +5.1 (1.0 to 9.1) | +4.3 (0.2 to 8.4) |
| + depression score | +5.0 (0.9 to 9.1) | +4.2 (0.1 to 8.3) |
| Low near-infrared homes with every covariate, fully adjusted | +5.3 (0.7 to 9.9) | +4.4 (−0.2 to 9.0) |
| All homes, fully adjusted, multiple imputation | +5.1 (1.7 to 8.6) | +4.7 (1.3 to 8.2) |

**C. Table 2, sleep efficiency.**

| Table 2 row | Without sex and race/ethnicity, points | With sex and race/ethnicity, points |
| --- | --- | --- |
| All homes | −1.4 (−2.1 to −0.7) | −1.2 (−1.9 to −0.5) |
| All homes, red-to-blue | +1.4 (0.7 to 2.2) | +1.3 (0.6 to 2.0) |
| Low near-infrared homes | −1.6 (−2.4 to −0.8) | −1.4 (−2.2 to −0.7) |
| Low near-infrared homes, red-to-blue | +1.6 (0.8 to 2.4) | +1.4 (0.6 to 2.2) |
| Homes with near-infrared-clean samples (designated; amendment 3) | not run | not run |
| All homes, + overnight room temperature | not run | not run |
| Homes with every covariate, main-model covariates | −1.5 (−2.4 to −0.7) | −1.3 (−2.1 to −0.5) |
| + socioeconomic position and housing | −1.5 (−2.3 to −0.6) | −1.2 (−2.1 to −0.4) |
| + vision | −1.4 (−2.3 to −0.6) | −1.2 (−2.1 to −0.4) |
| + BMI and HbA1c | −1.3 (−2.1 to −0.5) | −1.1 (−1.9 to −0.3) |
| + smoking, alcohol, sleeping pills (fully adjusted) | −1.2 (−2.1 to −0.4) | −1.1 (−1.9 to −0.3) |
| + depression score | −1.2 (−2.1 to −0.4) | −1.1 (−1.9 to −0.3) |
| Low near-infrared homes with every covariate, fully adjusted | −1.4 (−2.3 to −0.5) | −1.2 (−2.1 to −0.3) |
| All homes, fully adjusted, multiple imputation | not run | −1.1 (−1.7 to −0.4) |

**D. Each fifth of blue share against the lowest (Figure 2, fifths cut on all homes).**

| Contrast | Without sex and race/ethnicity, minutes | With sex and race/ethnicity, minutes |
| --- | --- | --- |
| Total sleep, all homes, fifth 2 vs 1 | +8.2 (−3.4 to 19.9) | +8.8 (−2.6 to 20.2) |
| Total sleep, all homes, fifth 3 vs 1 | −1.8 (−13.7 to 10.0) | −2.5 (−14.0 to 8.9) |
| Total sleep, all homes, fifth 4 vs 1 | +1.3 (−10.6 to 13.1) | +1.8 (−9.7 to 13.2) |
| Total sleep, all homes, fifth 5 vs 1 | −15.8 (−27.8 to −3.9) | −13.4 (−25.1 to −1.8) |
| Total sleep, low near-infrared homes, fifth 2 vs 1 | +7.4 (−4.5 to 19.4) | +7.9 (−3.7 to 19.6) |
| Total sleep, low near-infrared homes, fifth 3 vs 1 | −2.2 (−14.6 to 10.3) | −2.0 (−14.0 to 10.0) |
| Total sleep, low near-infrared homes, fifth 4 vs 1 | −1.0 (−14.3 to 12.2) | −0.1 (−12.9 to 12.8) |
| Total sleep, low near-infrared homes, fifth 5 vs 1 | −24.1 (−37.2 to −11.0) | −21.7 (−34.5 to −8.9) |
| WASO, all homes, fifth 2 vs 1 | −6.7 (−14.7 to 1.2) | −7.5 (−15.4 to 0.5) |
| WASO, all homes, fifth 3 vs 1 | +5.1 (−3.3 to 13.5) | +4.9 (−3.5 to 13.3) |
| WASO, all homes, fifth 4 vs 1 | −0.8 (−8.7 to 7.1) | −1.0 (−9.0 to 6.9) |
| WASO, all homes, fifth 5 vs 1 | +10.6 (1.4 to 19.8) | +8.6 (−0.6 to 17.8) |
| WASO, low near-infrared homes, fifth 2 vs 1 | −6.9 (−15.0 to 1.2) | −7.7 (−15.8 to 0.4) |
| WASO, low near-infrared homes, fifth 3 vs 1 | +3.4 (−5.3 to 12.1) | +3.0 (−5.7 to 11.8) |
| WASO, low near-infrared homes, fifth 4 vs 1 | −1.4 (−10.2 to 7.5) | −1.6 (−10.5 to 7.3) |
| WASO, low near-infrared homes, fifth 5 vs 1 | +13.6 (2.8 to 24.4) | +11.7 (0.9 to 22.4) |

**E. Every estimate plotted in Figures 3 and 4 (minutes, bpm, ratio or score; per 5 points of blue share unless stated).**

| Estimate | Without sex and race/ethnicity | With sex and race/ethnicity |
| --- | --- | --- |
| Figure 3, total sleep: between homes | −8.1 (−12.9 to −3.3) | −7.1 (−11.8 to −2.5) |
| Figure 3, total sleep: within home (night to night) | +3.9 (−0.6 to 8.4) | +3.9 (−0.7 to 8.4) |
| Figure 3, total sleep: nights >= 1 SD bluer than usual (min on those nights) | +3.9 (−4.8 to 12.5) | +3.9 (−4.8 to 12.5) |
| Figure 3, total sleep: nights >= 1 SD warmer than usual (min on those nights) | −5.0 (−13.1 to 3.1) | −5.0 (−13.1 to 3.1) |
| Figure 3, wake after sleep onset: between homes | +5.2 (1.6 to 8.8) | +4.3 (0.8 to 7.9) |
| Figure 3, wake after sleep onset: within home (night to night) | +1.6 (−1.5 to 4.7) | +1.6 (−1.5 to 4.7) |
| Figure 3, wake after sleep onset: nights >= 1 SD bluer than usual (min on those nights) | +2.5 (−3.4 to 8.4) | +2.5 (−3.4 to 8.5) |
| Figure 3, wake after sleep onset: nights >= 1 SD warmer than usual (min on those nights) | −2.3 (−8.2 to 3.5) | −2.2 (−8.1 to 3.7) |
| Figure 3, total sleep: previous 3 evenings (mean) | +1.9 (−5.7 to 9.5) | +1.9 (−5.7 to 9.5) |
| Figure 3, total sleep: 4 bluer evenings in a row (lags 0-3 summed) | −4.5 (−16.0 to 6.9) | −4.5 (−16.0 to 6.9) |
| Figure 3, total sleep: tomorrow evening (falsification) | −0.8 (−5.7 to 4.0) | −0.8 (−5.7 to 4.0) |
| Figure 3, wake after sleep onset: previous 3 evenings (mean) | −0.5 (−5.9 to 4.8) | −0.5 (−5.9 to 4.8) |
| Figure 3, wake after sleep onset: 4 bluer evenings in a row (lags 0-3 summed) | +5.5 (−2.2 to 13.1) | +5.5 (−2.2 to 13.1) |
| Figure 3, wake after sleep onset: tomorrow evening (falsification) | +1.9 (−1.0 to 4.9) | +1.9 (−1.0 to 4.9) |
| Figure 3, total sleep: brightness: dimmest third | −2.3 (−11.6 to 7.0) | −0.6 (−9.6 to 8.4) |
| Figure 3, total sleep: brightness: middle third | −9.3 (−17.1 to −1.5) | −8.7 (−16.2 to −1.2) |
| Figure 3, total sleep: brightness: brightest third | −11.2 (−18.7 to −3.6) | −10.8 (−18.2 to −3.4) |
| Figure 3, total sleep: no cataract | −6.3 (−11.6 to −1.0) | −5.3 (−10.5 to −0.1) |
| Figure 3, total sleep: self-reported cataract | −10.2 (−19.5 to −0.9) | −9.4 (−18.4 to −0.3) |
| Figure 3, wake after sleep onset: brightness: dimmest third | +5.8 (0.0 to 11.5) | +4.9 (−0.9 to 10.7) |
| Figure 3, wake after sleep onset: brightness: middle third | +3.6 (−2.8 to 10.0) | +3.2 (−3.2 to 9.7) |
| Figure 3, wake after sleep onset: brightness: brightest third | +7.7 (1.3 to 14.2) | +7.5 (1.2 to 13.8) |
| Figure 3, wake after sleep onset: no cataract | +4.3 (0.3 to 8.3) | +3.6 (−0.4 to 7.5) |
| Figure 3, wake after sleep onset: self-reported cataract | +10.9 (3.8 to 18.1) | +10.4 (3.3 to 17.5) |
| Figure 3, total sleep: blue share (other share in model) | −9.7 (−16.4 to −3.0) | −8.4 (−14.8 to −2.0) |
| Figure 3, total sleep: red share (other share in model) | −0.1 (−3.5 to 3.2) | +0.1 (−3.2 to 3.4) |
| Figure 3, wake after sleep onset: blue share (other share in model) | +5.4 (0.2 to 10.7) | +4.8 (−0.4 to 10.0) |
| Figure 3, wake after sleep onset: red share (other share in model) | −1.2 (−3.8 to 1.3) | −1.2 (−3.8 to 1.4) |
| Figure 4, lowest sleeping HR, whole period (as step 13): within person, per 30 min more wake | +0.36 (0.32 to 0.40) | +0.36 (0.32 to 0.40) |
| Figure 4, lowest sleeping HR, asleep minutes: within person, per 30 min more wake | +0.41 (0.37 to 0.46) | +0.41 (0.37 to 0.46) |
| Figure 4, mean HR, asleep minutes: within person, per 30 min more wake | +0.55 (0.50 to 0.60) | +0.55 (0.50 to 0.60) |
| Figure 4, dipping ratio, whole period: within person, per 30 min more wake | +0.0041 (0.0034 to 0.0048) | +0.0041 (0.0034 to 0.0048) |
| Figure 4, dipping ratio, asleep minutes: within person, per 30 min more wake | +0.0054 (0.0047 to 0.0061) | +0.0054 (0.0047 to 0.0061) |
| Figure 4, stress score, whole period: within person, per 30 min more wake | +1.11 (0.99 to 1.23) | +1.11 (0.99 to 1.23) |
| Figure 4, stress score, asleep minutes: within person, per 30 min more wake | +1.29 (1.17 to 1.42) | +1.29 (1.17 to 1.42) |
| Figure 4, lowest sleeping HR, whole period (as step 13): across people, per SD of usual wake | +1.11 (0.63 to 1.60) | +0.99 (0.51 to 1.47) |
| Figure 4, lowest sleeping HR, asleep minutes: across people, per SD of usual wake | +1.18 (0.70 to 1.66) | +1.05 (0.58 to 1.53) |
| Figure 4, mean HR, asleep minutes: across people, per SD of usual wake | +1.55 (1.04 to 2.06) | +1.40 (0.91 to 1.90) |
| Figure 4, dipping ratio, whole period: across people, per SD of usual wake | +0.0064 (0.0024 to 0.0105) | +0.0055 (0.0014 to 0.0095) |
| Figure 4, dipping ratio, asleep minutes: across people, per SD of usual wake | +0.0083 (0.0043 to 0.0123) | +0.0073 (0.0033 to 0.0113) |
| Figure 4, stress score, whole period: across people, per SD of usual wake | +3.35 (2.16 to 4.54) | +3.02 (1.83 to 4.20) |
| Figure 4, stress score, asleep minutes: across people, per SD of usual wake | +3.63 (2.45 to 4.81) | +3.30 (2.13 to 4.47) |
| Figure 4, lowest sleeping HR, asleep minutes: within home (night to night) | −0.09 (−0.28 to 0.11) | −0.09 (−0.28 to 0.11) |
| Figure 4, lowest sleeping HR, asleep minutes: between homes | +0.60 (−0.17 to 1.37) | +0.36 (−0.38 to 1.10) |
| Figure 4, mean HR, asleep minutes: within home (night to night) | −0.06 (−0.26 to 0.14) | −0.06 (−0.26 to 0.14) |
| Figure 4, mean HR, asleep minutes: between homes | +0.65 (−0.18 to 1.48) | +0.36 (−0.43 to 1.15) |
| Figure 4, dipping ratio, asleep minutes: within home (night to night) | +0.0017 (−0.0016 to 0.0050) | +0.0017 (−0.0016 to 0.0050) |
| Figure 4, dipping ratio, asleep minutes: between homes | +0.0040 (−0.0017 to 0.0097) | +0.0018 (−0.0037 to 0.0072) |
| Figure 4, stress score, asleep minutes: within home (night to night) | −0.11 (−0.64 to 0.42) | −0.11 (−0.64 to 0.42) |
| Figure 4, stress score, asleep minutes: between homes | +1.11 (−0.76 to 2.97) | +0.54 (−1.25 to 2.33) |
| Figure 4, lowest sleeping HR, asleep minutes: total, across people | +0.34 (−0.17 to 0.93) | +0.20 (−0.37 to 0.79) |
| Figure 4, lowest sleeping HR, asleep minutes: indirect, through usual wake | +0.11 (0.03 to 0.20) | +0.09 (0.02 to 0.18) |
| Figure 4, lowest sleeping HR, whole period (as step 13): total, across people | +0.32 (−0.19 to 0.90) | +0.18 (−0.38 to 0.77) |
| Figure 4, lowest sleeping HR, whole period (as step 13): indirect, through usual wake | +0.10 (0.02 to 0.19) | +0.08 (0.01 to 0.17) |
| Figure 4, stress score, asleep minutes: total, across people | +0.83 (−0.46 to 2.25) | +0.48 (−0.87 to 1.95) |
| Figure 4, stress score, asleep minutes: indirect, through usual wake | +0.33 (0.09 to 0.61) | +0.27 (0.05 to 0.53) |

**F. Other numbers quoted in the main text (minutes unless stated).**

| Estimate | Without sex and race/ethnicity | With sex and race/ethnicity |
| --- | --- | --- |
| Total sleep per 5 points, all homes | −7.4 | −6.5 |
| WASO per 5 points, all homes | +6.0 | +5.3 |
| Efficiency per 5 points, all homes | −1.4 | −1.2 |
| Total sleep per 5 points, low near-infrared homes | −9.7 | −8.8 |
| Total sleep, within home | +3.9 | +3.9 |
| Total sleep, between homes | −8.1 | −7.1 |
| Total sleep, within minus between | +12.0 | +11.0 |
| WASO, within home | +1.6 | +1.6 |
| WASO, between homes | +5.2 | +4.3 |
| Total sleep, fully adjusted, complete cases | −7.2 | −6.7 |
| WASO, fully adjusted, complete cases | +5.1 | +4.3 |
| Total sleep, imputed | −5.8 | −5.4 |
| WASO, imputed | +5.1 | +4.7 |
| Total sleep, trimmed | −9.4 | −8.2 |
| Total sleep, Huber | −7.6 | −6.9 |
| Total sleep, fifth 5 vs 1 | −15.8 | −13.4 |
| Total sleep on nights at least 1 SD bluer than usual, within home | +3.9 | +3.9 |
| Total sleep, blue share with red in model | −9.7 | −8.4 |
| Total sleep, red share with blue in model | −0.1 | +0.1 |
| Total sleep, device fixed effects, all homes | −8.0 | −7.1 |
| Total sleep, blue share after nautical dusk | −7.5 | −6.6 |
| WASO, blue share 21:00 to midnight | +3.4 | +2.9 |
| Lowest sleeping heart rate per 30 minutes more WASO, within person, nights meeting the coverage rule (bpm) | +0.41 | +0.41 |
| Lowest sleeping heart rate per SD more usual WASO, across people (bpm) | +1.18 | +1.05 |
| Lowest sleeping heart rate per doubling of red-to-blue (bpm) | −0.49 | −0.35 |
| Blue share per 0.1 log unit of mesopic contrast sensitivity lost (points) | +0.16 | +0.16 |
| Usual sleep onset, per 5 points | +1.9 (−3.9 to 7.6) | +1.7 (−4.1 to 7.5) |
| Usual wake-up time, per 5 points | +0.1 (−5.2 to 5.4) | 0.0 (−5.5 to 5.4) |
| Total sleep, samples above the count floor, per 5 points | −8.9 (−14.1 to −3.7) | −8.5 (−14.0 to −3.0) |
| WASO, samples above the count floor, per 5 points | +5.7 (1.8 to 9.6) | +5.4 (1.7 to 9.1) |
| Total sleep, homes above against below 12.6%, imputed and fully adjusted | −14.8 (−24.4 to −5.1) | −14.0 (−23.6 to −4.4) |
| WASO, homes above against below 12.6%, imputed and fully adjusted | +8.6 (1.1 to 16.2) | +7.9 (0.3 to 15.4) |
| Total sleep, bluest against lowest fifth of the near-infrared-clean exposure | −23.2 (−38.2 to −8.3) | −21.5 (−36.1 to −6.9) |
| WASO, bluest against lowest fifth of the near-infrared-clean exposure | +11.1 (−0.4 to 22.5) | +9.8 (−1.6 to 21.1) |
| Total sleep, within-home slope, 2 hours before each night's sleep onset | +0.34 (−3.57 to 4.24) | +0.33 (−3.57 to 4.23) |
| WASO, blue share with red share in the model, low near-infrared homes | +5.4 (0.2 to 10.7) | +4.8 (−0.4 to 10.0) |
| Blue share per 0.1 log unit of mesopic contrast sensitivity lost (points) | +0.16 (0.04 to 0.28) | +0.16 (0.04 to 0.27) |
| Total sleep, mean blue share of the previous 5 evenings, within person | −4.3 (−15.7 to 7.0) | −4.3 (−15.7 to 7.0) |
| WASO, mean blue share of the previous 5 evenings, within person | +9.6 (1.2 to 17.9) | +9.6 (1.2 to 17.9) |
| Total sleep, bluest against lowest fifth of the near-infrared-clean exposure, low near-infrared homes | −21.7 (−36.8 to −6.6) | −20.2 (−34.9 to −5.5) |
| WASO, bluest against lowest fifth of the near-infrared-clean exposure, low near-infrared homes | +11.0 (−0.5 to 22.5) | +9.7 (−1.8 to 21.1) |
| Total sleep, bluest against lowest fifth of the leak-corrected exposure (LED-B1), low near-infrared homes | −16.9 (−31.2 to −2.6) | −16.0 (−30.1 to −1.8) |
| WASO, bluest against lowest fifth of the leak-corrected exposure (LED-B1), low near-infrared homes | +10.0 (−1.5 to 21.5) | +9.3 (−2.1 to 20.8) |
| Within-person SD of the previous 5 evenings' mean blue share, nights in the WASO model (points) | 0.8 | 0.8 |
| Bluest against lowest fifth, low near-infrared homes, p as printed (total sleep; WASO; total sleep on the near-infrared-clean and on the leak-corrected exposure) | <0.001; 0.013; 0.005; 0.021 | <0.001; 0.034; 0.007; 0.027 |
| Total sleep, nights above against below 12.6% within homes | +1.12 (−7.85 to 10.09) | +1.12 (−7.85 to 10.09) |
| Total sleep, within-home slope in homes of fifths 4 and 5 | +4.57 (−1.65 to 10.80) | +4.55 (−1.68 to 10.78) |
| Total sleep, 3-hour window against dusk to midnight, low near-infrared homes (ratio) | 1.00 (0.86 to 1.18) | 1.01 (0.84 to 1.24) |
| WASO, 3-hour window against dusk to midnight, low near-infrared homes (ratio) | 1.08 (0.88 to 1.59) | 1.12 (0.89 to 1.82) |
| Total sleep, near-infrared-clean exposure: share of the estimate kept in the same low near-infrared homes | 0.81 | 0.79 |
| Within-home slope expected under a single step at 12.6% (and half of it) | −6.03 (−3.02) | −5.31 (−2.65) |
| Reliability of nightly deviations below which half that slope fits the within-home 95% CI | 0.22 | 0.25 |
| Total sleep, brightness, per 10-fold (specificity comparison, other light terms in the model) | +4.3 (−1.7 to 10.3) | +4.1 (−1.8 to 9.9) |
| WASO, brightness, per 10-fold (specificity comparison, other light terms in the model) | −0.8 (−4.8 to 3.1) | −0.4 (−4.3 to 3.5) |
| Total sleep, lit minutes, per 60 (specificity comparison, other light terms in the model) | −0.5 (−4.6 to 3.6) | −0.2 (−4.3 to 3.8) |
| WASO, lit minutes, per 60 (specificity comparison, other light terms in the model) | +0.5 (−2.4 to 3.4) | +0.4 (−2.5 to 3.4) |
| Total sleep, near-infrared ratio, per 0.1 (specificity comparison, other light terms in the model) | +0.03 (−0.49 to 0.55) | 0.00 (−0.54 to 0.54) |
| WASO, near-infrared ratio, per 0.1 (specificity comparison, other light terms in the model) | +0.01 (−0.32 to 0.34) | 0.00 (−0.32 to 0.33) |
| Test of nonlinearity, p (total sleep; WASO) | 0.52; 0.69 | 0.66; 0.71 |
| Initial screen, Bonferroni-adjusted p for total sleep (blue share; red-to-blue ratio) | 0.020; 0.028 | 0.056; 0.069 |

### Supplementary Figures

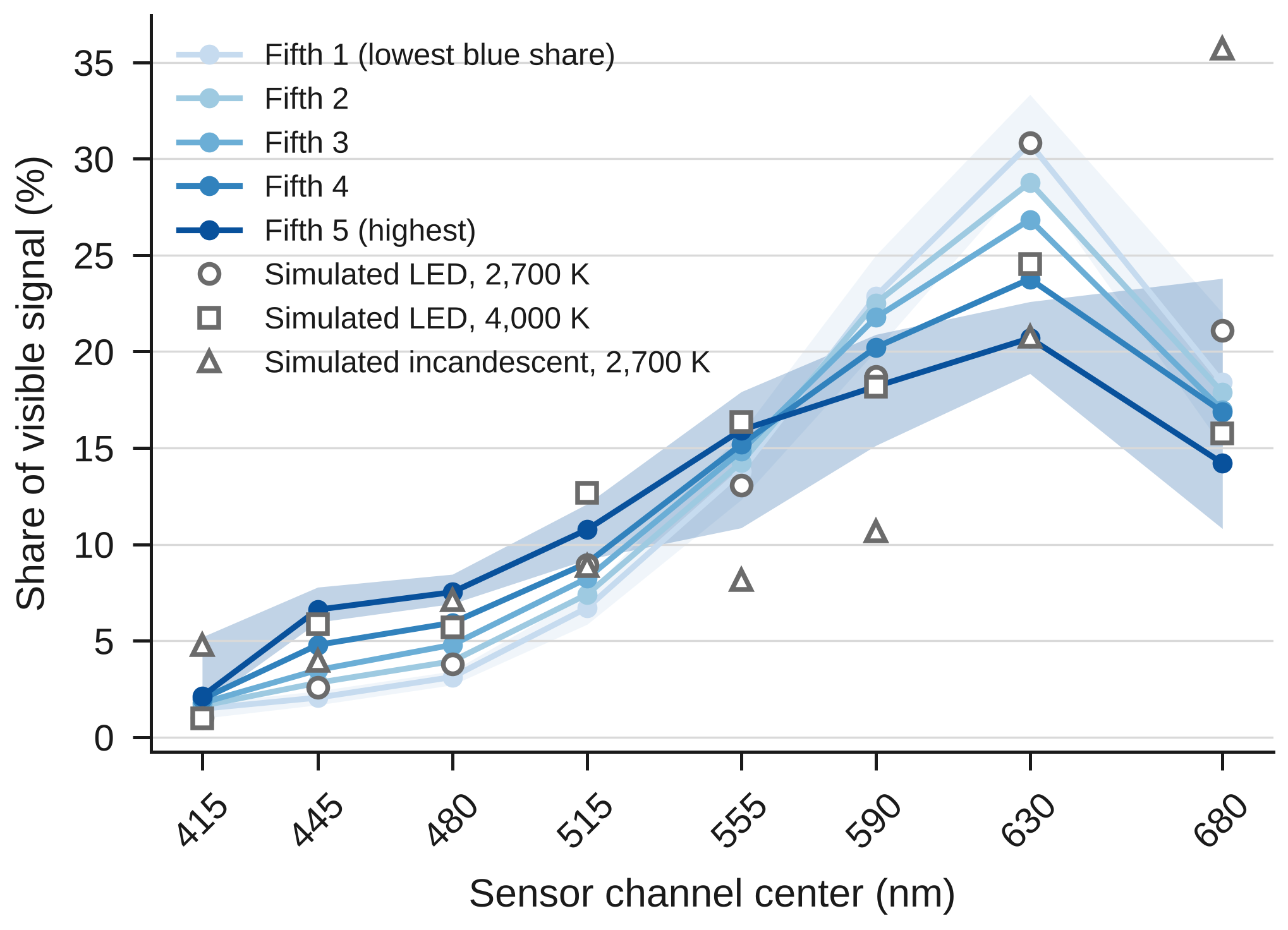

**Supplementary Figure 1. Spectral shape by fifth of blue share.** The figure shows the median share of each visible sensor channel, with the interquartile range for the lowest and highest fifths. Shares are of the uncalibrated sensor signal. Because per-sample shares sum to one, a higher blue share means lower shares elsewhere by construction, although the plotted medians need not sum to one. Lines join channels as visual guides; they are not spectra. Gray markers show simulated YAG-type white LEDs at 2,700 and 4,000 K and incandescent light at 2,700 K (LED-B1 calibration). The incandescent markers include the curves’ unverified out-of-band response (Supplementary Methods 1).

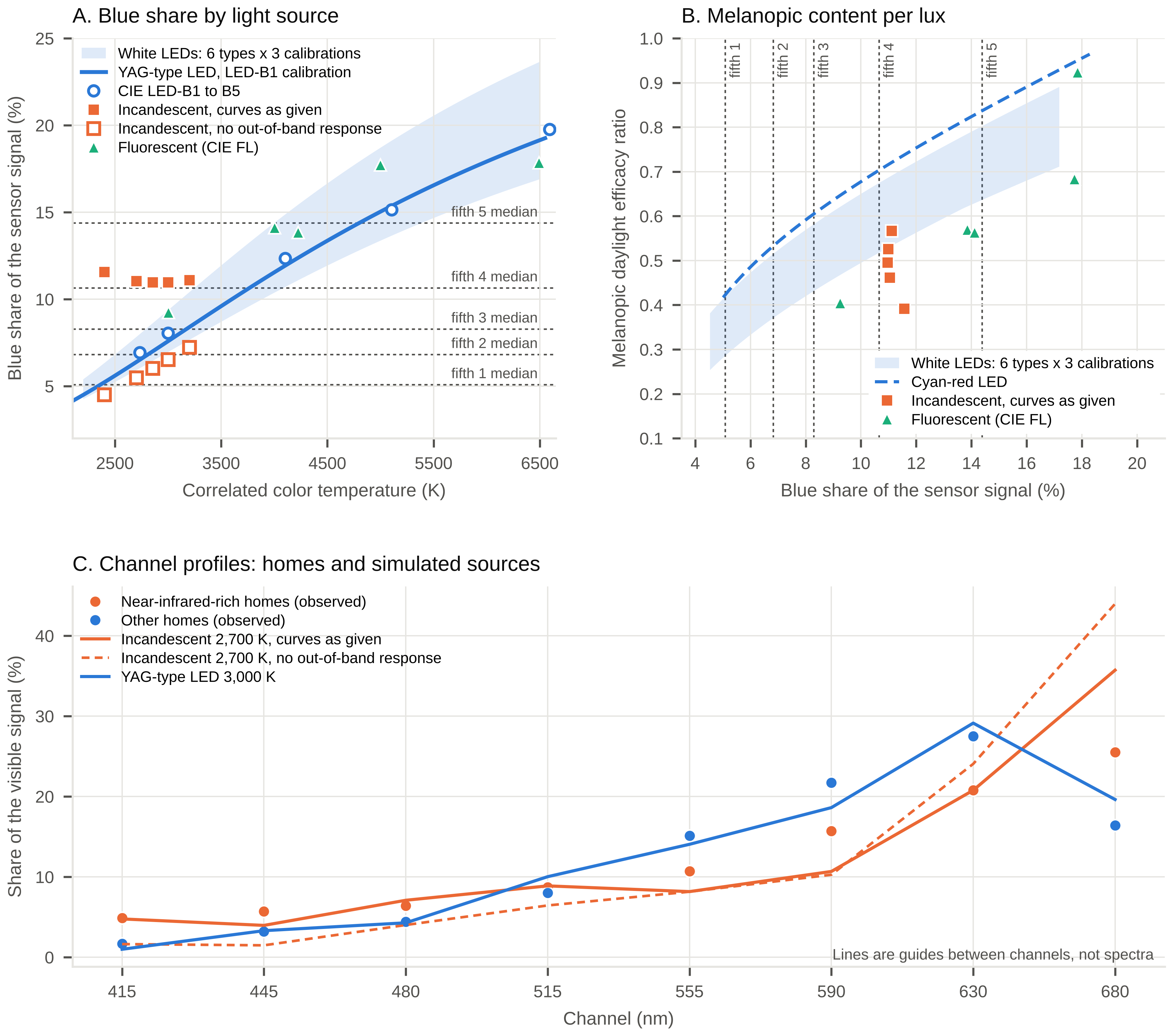

**Supplementary Figure 2. What blue share measures (simulation).** (A) Blue share by correlated color temperature for white LEDs (band, main range: six lamp types, five below 2,733 K, read through three calibrations; line, YAG-type LED; open circles, CIE LED-B1 to B5), incandescent or halogen light with the curves' out-of-band response as given (filled squares) and without it (open squares), and fluorescent light (triangles); dotted lines mark the fifths' medians. (B) Melanopic daylight efficacy ratio against blue share for the main range of white LEDs (band) and the cyan-red type (dashed line, a high-melanopic example), with incandescent and fluorescent light also shown; dotted lines again mark the fifths' medians. (C) Median channel profiles of near-infrared-rich and other homes (Supplementary Table 2), shown with simulated incandescent light at 2,700 K (with and without the out-of-band response) and a YAG-type LED at 3,000 K. As in Supplementary Figure 1, lines join channels as visual guides; they are not spectra. All simulations use the manufacturer’s response curves calibrated to the datasheet’s 2700 K LED (Supplementary Methods 1). The bands span all three calibrations, the cyan-red line uses its own calibration, and the other points and lines use the LED-B1 calibration.

Supplement References

39. CIE TC 1-85. CIE 015:2018 Colorimetry, 4th Edition. doi:10.25039/TR.015.2018
40. Ohno Y. Practical use and calculation of CCT and Duv. *LEUKOS*. 2014;10(1):47-55. doi:10.1080/15502724.2014.839020
41. Phillips AJK, Clerx WM, O’Brien CS, et al. Irregular sleep/wake patterns are associated with poorer academic performance and delayed circadian and sleep/wake timing. *Sci Rep*. 2017;7(1):3216. doi:10.1038/s41598-017-03171-4
42. Brøndsted AE, Sander B, Haargaard B, et al. The effect of cataract surgery on circadian photoentrainment: a randomized trial of blue-blocking versus neutral intraocular lenses. *Ophthalmology*. 2015;122(10):2115-2124. doi:10.1016/j.ophtha.2015.06.033
43. Windred DP, Burns AC, Lane JM, et al. Sleep regularity is a stronger predictor of mortality risk than sleep duration: A prospective cohort study. *Sleep*. 2024;47(1):zsad253. doi:10.1093/sleep/zsad253
44. Huang T, Redline S. Cross-sectional and prospective associations of actigraphy-assessed sleep regularity with metabolic abnormalities: the Multi-Ethnic Study of Atherosclerosis. *Diabetes Care*. 2019;42(8):1422-1429. doi:10.2337/dc19-0596
45. Wallace DA, Qiu X, Schwartz J, et al. Light exposure during sleep is bidirectionally associated with irregular sleep timing: the Multi-Ethnic Study of Atherosclerosis (MESA). *Environ Pollut.* 2024;344:123258. doi:10.1016/j.envpol.2023.123258
